# Genetic architecture and multisystem associations of regional human calvarial morphology

**DOI:** 10.64898/2026.12.27.26371413

**Authors:** Min Shao, Xiao-Min Lin, Ya-Zhuo Kong

**Affiliations:** State Key Laboratory of Cognitive Science and Mental Health, Institute of Psychology, Chinese Academy of Sciences, Beijing, China; Department of Psychology, University of Chinese Academy of Sciences, Beijing, China

**Keywords:** Calvarial morphology, Genome-wide association study, Bone–brain axis, Plasma proteomics, Multisystem disease

## Abstract

The calvarium develops in concert with the brain and continues to remodel throughout life, yet its regional and structural diversity has been largely overlooked. In 46,292 UK Biobank participants, we characterize the genetic architecture and systemic associations of 24 wall and surface traits across four calvarial bones (frontal, left parietal, right parietal and occipital). Genome-wide analyses identify 489 lead variants across 213 genomic regions, including 37 novel skeletal loci, with enrichment in human embryonic dural–sutural cells and preosteoblasts. Calvarial morphology resolves into two distinct yet complementary dimensions. Calvarial thickness and volume show cartilage-associated developmental enrichment, positive genetic correlations with skeletal mineral traits, negative genetic correlations with brain structure and positive associations with arterial proteomic age. Calvarial surface area instead shows neural developmental enrichment, positive associations with brain structure and colocalization with thalamic volume at *EGFR–SEC61G*. Calvarial–proteomic associations converge on extracellular matrix and glycosaminoglycan biology. In females, older age is associated with greater thickness, bone volume and surface area throughout the calvarium. In osteoporosis, larger surface area across all four calvarial bones coexists with a thinner occipital wall. Mendelian randomization further implicates parietal surface geometry in intervertebral disc disorders and rotator cuff syndrome, and frontal surface area in attention-related risk. These findings reveal that, far from a passive protective shell, the adult calvarium is a structured biological interface that preserves an enduring record of embryonic morphogenesis and links skeletal mineralization, brain organization, systemic aging and multisystem disease.

## Introduction

The human calvarium develops in concert with the expanding brain^1^, its marrow connects directly with the meninges and brain through vascular channels^2–5^, and it remodels throughout adult life^6^. Genetic studies have nevertheless characterized the skull mainly through vault and facial shape^7–10^ or through head and skeletal bone mineral density (BMD) and marrow adiposity^11–15^. Similar vault contours can enclose bones with different wall thicknesses, and head densitometry pools bones while combining size with mineral content. Within each bone, wall dimensions (thickness and volume) and outer surface geometry (surface area and curvature) represent distinct properties that these measures cannot separate. Although automated cranial segmentation of routine T1-weighted MRI now enables regional measurements at population scale^16,17^, the genetic architecture of regional calvarial morphology and its systemic links remain poorly understood.

Calvarial development gives reason to expect both shared and region-specific genetic influences. The frontal bone derives from neural crest, the parietal bones from paraxial mesoderm, and the interparietal part of the occipital bone from both lineages^18,19^, and frontal and parietal bones differ in osteogenic capacity^20^. During growth, the underlying dura maintains suture patency while sutural mesenchyme supplies osteogenic progenitors to the growing bone margins^21–23^. Mutations in *TWIST1* and *RUNX2* cause premature suture fusion or impaired cranial ossification^24,25^, and common vault-shape variants also implicate osteogenic pathways^9,10^. It remains unclear how common variation distributes across adult wall thickness, volume, and surface geometry, or which embryonic cell states underlie each dimension. Spatial genetic mapping onto human and mouse embryonic atlases can now localize adult genetic signals to defined sutural, osteogenic, and neural tissues^26–28^.

These developmental questions extend into adulthood. Facial and brain shape share heritable influences, and associations between skeletal mineral traits and brain structure vary across skeletal sites^29,30^, yet the specific calvarial bones and features involved remain undefined. Across the skeleton, bone strength depends on mineral mass, microarchitecture, and external dimensions, and age-related bone loss can accompany periosteal expansion^31,32^. Measuring the calvarial wall and its outer surface separately could therefore distinguish signals linked to systemic mineralization from those linked to cranial and cortical expansion. Plasma proteins and proteomic organ age gaps add information on extracellular matrix biology and organ aging^33–35^, while disease association, genetic correlation, and Mendelian randomization can test shared and directional relationships with musculoskeletal, metabolic, and neurodevelopmental disorders.

Here, we measured mean thickness, thickness SD, outer surface area, bone volume, mean curvature, and curvature SD in the frontal, occipital, and bilateral parietal regions of 46,292 UK Biobank participants, yielding 24 regional calvarial traits (Fig. 1a). We examined age and sex patterns, performed genome-wide association studies (GWAS), and mapped these signals onto embryonic spatial atlases (Fig. 1b). We then related these traits to dual-energy X-ray absorptiometry (DXA) skeletal traits and structural brain phenotypes through phenotypic association, genetic correlation, and colocalization (Fig. 1c), to plasma proteins and proteomic organ age gaps (Fig. 1d), and to human diseases through phenotypic and genetic analyses (Fig. 1e). We aimed to define the genetic architecture and multisystem associations of regional human calvarial morphology and test whether calvarial wall and surface traits carry distinct developmental, skeletal, neural, and clinical signals. Resolving these relationships clarifies the adult calvarium as a structured biological interface between bone and brain with relevance beyond local cranial pathology.

**Fig. 1.**
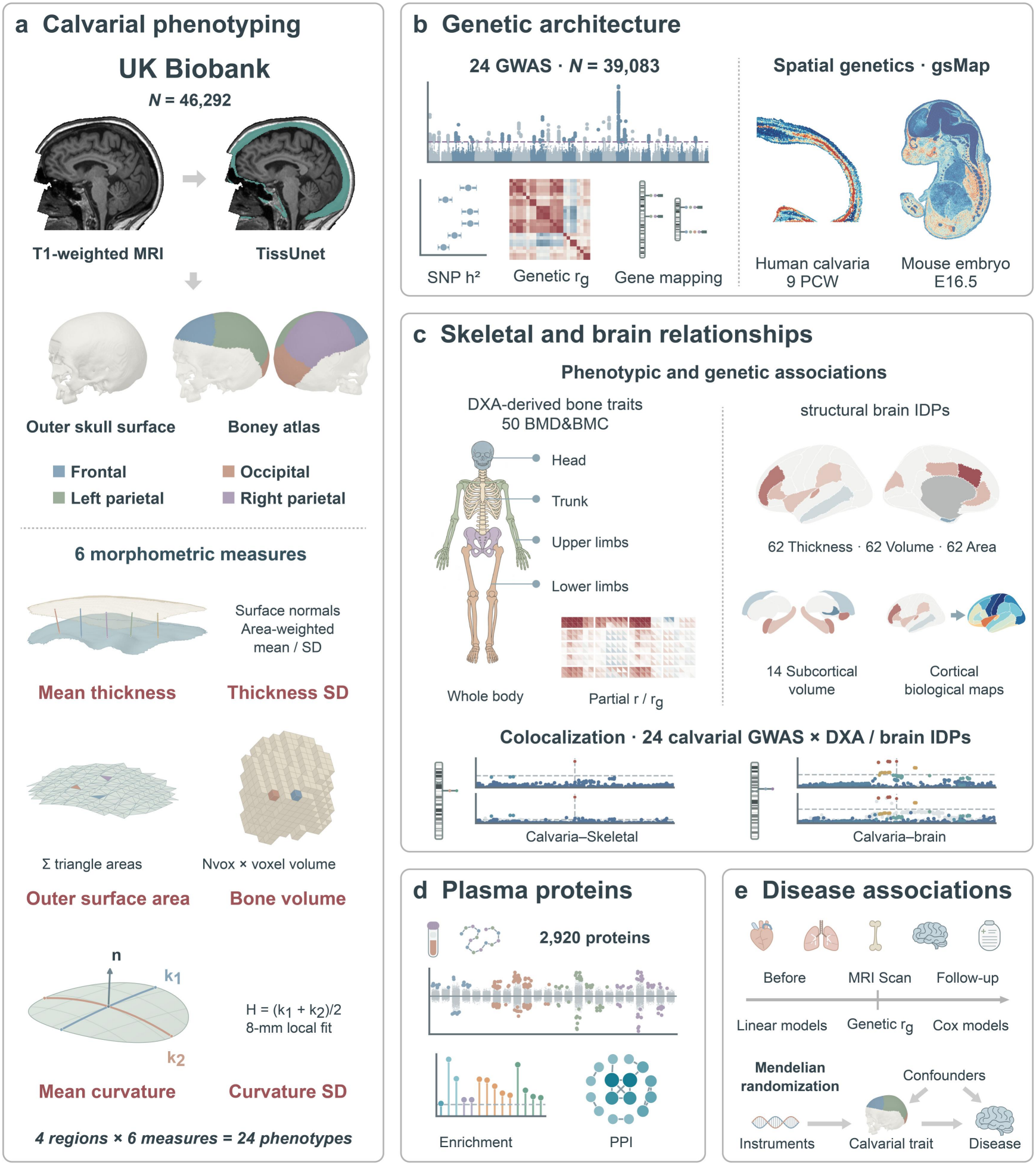
Study overview. **(a)** T1-weighted MRI from 46,292 UK Biobank participants was segmented with TissUnet and parcellated into frontal, occipital, and bilateral parietal regions via the Boney atlas, yielding six measures per region (area-weighted mean thickness and thickness SD, outer surface area, bone volume, and mean curvature and curvature SD). **(b)** GWAS of all 24 phenotypes (*N* = 39,083), followed by LDSC heritability and genetic correlations, FUMA annotation, and gsMap spatial projections onto a human calvarial section at nine post-conception weeks and an E16.5 mouse whole-embryo section. **(c)** Phenotypic and genetic correlations, cortical chemoarchitectural alignment, and colocalization across 50 DXA traits and 200 structural brain IDPs. **(d)** Associations across 2,920 plasma proteins, pathway/tissue enrichment, physical protein–protein interactions (PPI), and proteomic organ age gaps. **(e)** Prevalent and incident disease analyses across 332 phecodeX diagnoses, complemented by genetic correlations and Mendelian randomization.

## Results

### Calvarial traits show distinct correlation and age–sex patterns

We measured mean thickness, thickness SD, outer surface area, bone volume, mean curvature and curvature SD across four calvarial regions in 46,292 participants (Fig. 1; Supplementary Fig. S7). Spearman correlations ranged from −0.760 to 0.989 across 276 trait pairs. Homologous parietal traits were strongly correlated (*ρ* = 0.761 to 0.989). Within regions, thickness correlated closely with volume (*ρ* = 0.902 to 0.919). Mean curvature correlated inversely with surface area (*ρ* = −0.760 to −0.200), and showed weak correlations with thickness (*ρ* = −0.136 to 0.022; Fig. 2a; Supplementary Table S1; Supplementary Fig. S32). Thickness and volume were tightly correlated. Mean curvature was more strongly correlated with surface area than with thickness.

**Fig. 2.**
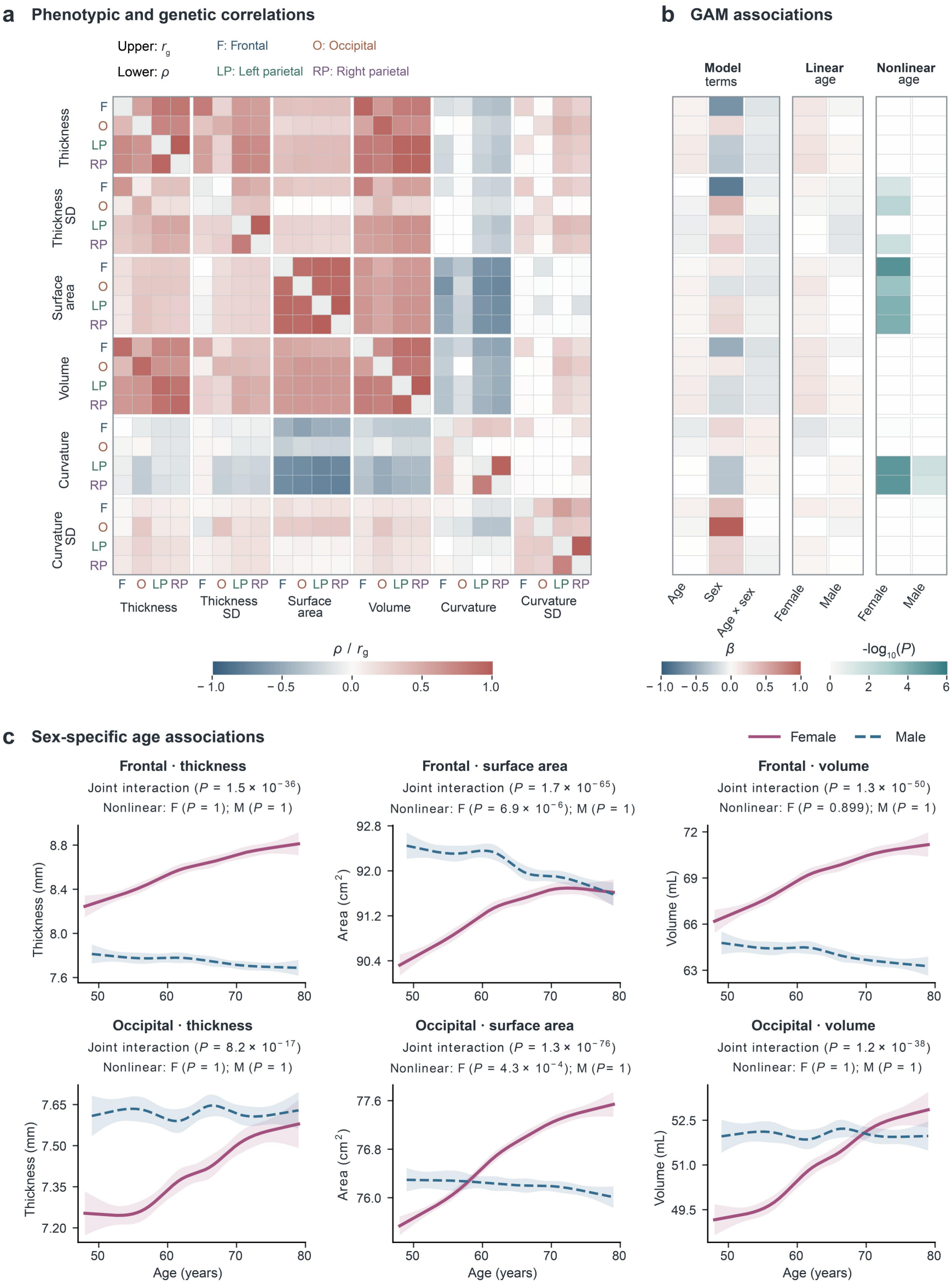
Phenotypic and genetic relationships and age–sex associations of regional calvarial morphology. **(a)** Pairwise Spearman phenotypic correlations (lower triangle; *N* = 46,292) and bivariate LDSC genetic correlations (upper triangle; GWAS *N* = 39,083) among 24 traits. Traits are ordered by measurement and region: frontal (F), occipital (O), left parietal (LP), and right parietal (RP). **(b)** Covariate-adjusted generalized additive spline models (*N* = 37,178). The first three columns show the averaged equally across sexes linear age effect, the male–female contrast at the model reference age, and the male–female difference in the linear age effect. The middle two columns show female and male linear age effect derived from the same interaction model. All five columns show standardized *β*: trait SD per age SD for age-related coefficients and trait SD for the sex contrast. The final two columns show −log_10_(*P*) for the sex-specific nonlinear age tests. **(c)** Adjusted age curves for frontal (top row) and occipital (bottom row) thickness, outer surface area, and bone volume (left to right). Female and male curves are solid mauve and dashed blue; shaded bands indicate pointwise 95% confidence intervals. In a and b, nonsignificant estimates are faded. Correlation *P* values are BH-FDR-adjusted across 276 pairs separately for each method; GAM *P* values are Bonferroni-adjusted across 24 traits within each test term. A complete correlation heatmap is provided in Supplementary Fig. S32; complete age curves and effect annotations for all 24 traits, including the other regions, thickness SD, mean curvature, and curvature SD, are provided in Supplementary Figs. S1–S6, with coefficients, confidence intervals, and adjusted P values in Supplementary Table S2.

Generalized additive models identified significant associations with sex for all 24 traits, joint age associations for 22 and age-by-sex interactions for 21 (Fig. 2b,c; Supplementary Table S2; Supplementary Figs. S1–S6). Female sex was associated with greater frontal and parietal thickness and volume; male sex was associated with greater occipital thickness and volume. In female, linear age coefficients were positive for thickness, surface area and volume across all four regions (*β* = 0.056 to 0.161). In male, coefficients were negative for these frontal measures, weakly positive for parietal thickness and volume, and negative for thickness SD throughout the calvarium. Nonlinear age associations involved nine traits in female, including all four surface-area measures, and two in male, both involving parietal mean curvature. Positive age associations for thickness and size were therefore widespread in female, whereas their directions in male depended more strongly on region.

### Genetic architecture of calvarial morphology

GWAS of 24 traits included 39,083 White British participants (λ_GC_ = 1.050 to 1.185; LDSC intercepts = 0.997 to 1.060). SNP heritability was highest for thickness, surface area and volume (h² = 0.337 to 0.398). Occipital curvature SD had a heritability of 0.260 (95% CI 0.211 to 0.309), compared with 0.093 to 0.114 in the other regions (Fig. 3b; Supplementary Table S3; Supplementary Figs. S8–S31). Genetic correlations were significant for 214 of 276 pairs. Bilateral parietal thickness, surface area and volume were closely correlated (*r*_g_ = 0.997 to 1.000). Occipital surface area correlated negatively with right parietal mean curvature (*r*_g_ = −0.732, 95% CI −0.801 to −0.663, *P* = 3.46 × 10^-95^; Fig. 2a; Supplementary Table S4; Supplementary Fig. S32). Genetic correlations thus supported the bilateral concordance and inverse surface area–curvature relationship observed phenotypically.

**Fig. 3.**
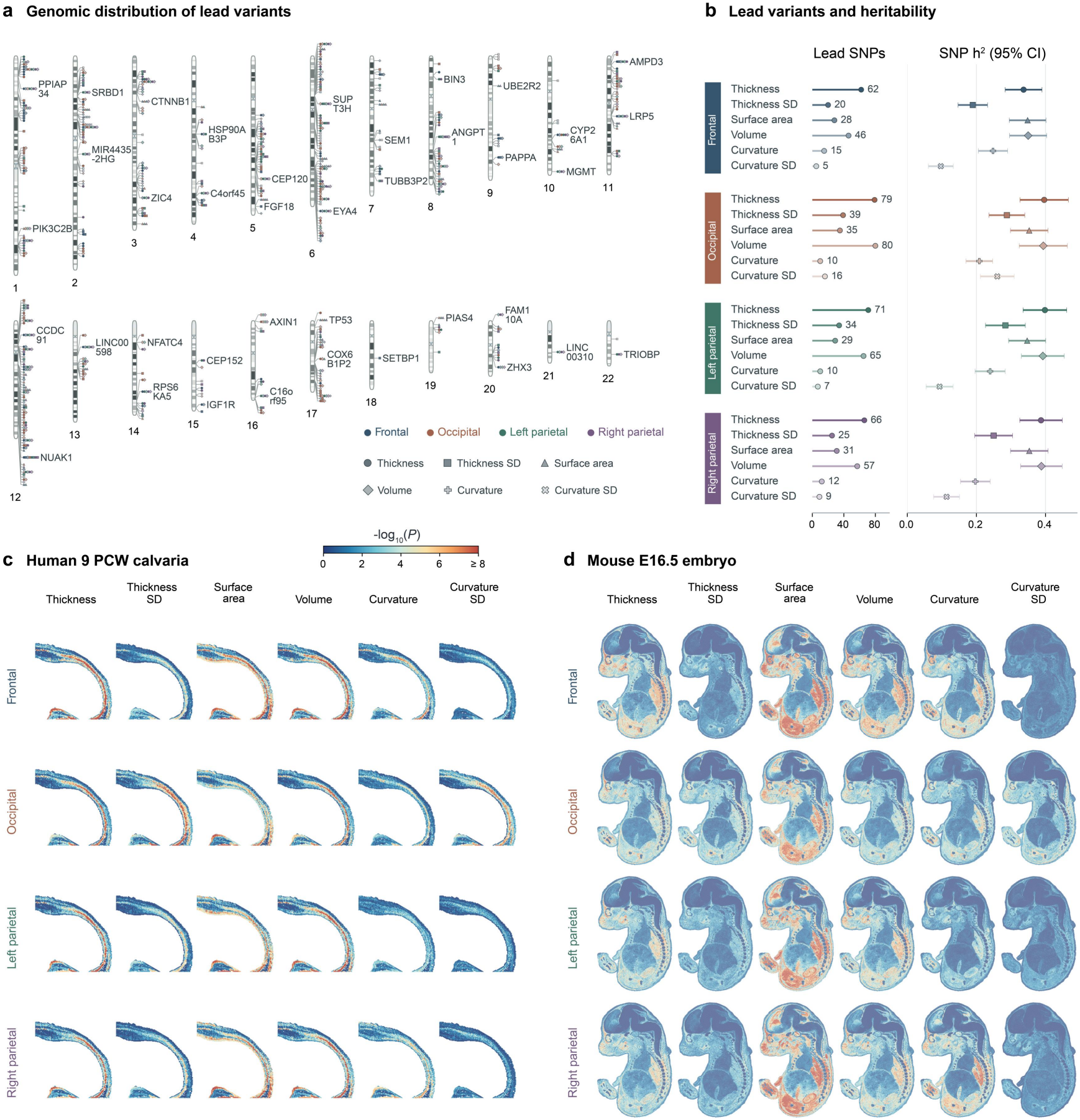
Genetic architecture and embryonic spatial mapping of regional calvarial morphology. **(a)** Genomic positions of FUMA lead variants across the 24 calvarial GWAS (*N* = 39,083). Colors denote calvarial regions, and shapes and shades denote measurements; selected nearest-gene labels are shown. **(b)** Lead SNP counts and LDSC SNP heritabilities (estimates and 95% CIs). **(c,d)** gsMap spatial association maps across a 9-PCW human calvarial section (c) and an E16.5 mouse whole-embryo section (d), arranged by region (rows) and measurement (columns) on a shared raw −log_10_(*P*) scale capped at 8 for display. PCW, post-conception weeks.

FUMA identified 489 distinct lead variants across 213 merged genomic regions, and MAGMA identified 275 significant genes (Fig. 3a; Supplementary Tables S5–S8). Prominent loci included *SRBD1* for parietal thickness and *NUAK1* for thickness SD. *LRP5* was associated with thickness, surface area and volume across all four regions; *CTNNB1* was associated with area and volume. *SEM1* was associated with six curvature traits, most strongly with frontal mean curvature (*P* = 1.20 × 10^-12^). Thirty-seven regions had no previous skeletal associations in the 50 DXA GWAS and published skeletal studies used for comparison (Supplementary Table S11). Gene-set analysis identified 74 significant associations across 37 sets, with 57 involving surface area. These included chromatin organization, Wnt signaling and mesenchymal stem-cell differentiation. All four area traits were associated with the KEGG endometrial-cancer gene set (*P* = 1.32 × 10^-6^ to 0.0286). Mean curvature was associated with tissue morphogenesis in the left parietal region (*P* = 0.0278) and neural-plate development in the right parietal region (*P* = 0.00399; Supplementary Table S9; Supplementary Figs. S88 and S89). Most gene-set associations involved surface area. Curvature results included *SEM1*, tissue morphogenesis and neural plate development.

### Calvarial GWAS show broad enrichment in sutural and skeletal developmental tissues

gsMap identified associations between calvarial traits and embryonic tissue annotations^28^. The human atlas at nine post-conception weeks covered the developing coronal suture and frontal bone^26^. Significant associations involved 182 of 216 trait–annotation pairs. Perisutural dura (Perisuture) and TWIST1-enriched sutural mesenchyme (SutureMes2) were associated with all 24 traits. HHIP-positive preosteoblasts at the bone-forming front were associated with 23 traits, including frontal thickness (*P* = 1.67 × 10^-12^). In the E16.5 mouse whole-embryo atlas^27^, 400 of 600 pairs were significant. Cartilage and cartilage primordium (developing cartilage anlagen) were each associated with 23 traits. Cartilage showed the strongest associations with thickness and volume in every region. Surface area had broader annotation coverage: all four regional traits were associated with all nine human annotations and the same 21 mouse annotations. Mouse brain and sympathetic nerve associations were confined to surface area. Surface-area associations extended across skeletal and neural annotations. Curvature SD was more region-specific, with the widest annotation profile in the occipital region in both atlases (Fig. 3c,d; Supplementary Table S12; Supplementary Figs. S33–S38).

We examined the tissue annotations with the highest median gene specificity scores (GSS) for MAGMA-supported candidates. *RUNX2* and *NFIC* were associated with left parietal thickness SD and bone volume, respectively (*P* = 7.89 × 10^-9^ and 8.06 × 10^-4^). *RUNX2* had its highest median GSS in human HHIP-positive preosteoblast spots; *NFIC* peaked equally in these spots and SutureMes2. Their GSS patterns correlated with the corresponding trait-specific spatial signals (*r* = 0.763 and 0.610). Mouse Runx2 and Nfic peaked in cartilage and cartilage primordium. *CTNNB1* was associated with frontal surface area (*P* = 6.60 × 10^-7^), with peak GSS in human preosteoblast spots and mouse choroid plexus. *PRDM5* was associated with occipital curvature SD (*P* = 0.0238) and peaked in human Perisuture spots and mouse cartilage primordium (spatial *r* = 0.380 and 0.584). Human *RUNX2*, *NFIC* and *CTNNB1* shared preosteoblast GSS peaks, whereas *PRDM5* peaked in perisutural dura.

### Calvarial measurements show different skeletal and brain association profiles

Across 50 DXA-derived skeletal traits, 883 of 1,200 phenotypic associations and 138 genetic correlations were significant (Fig. 4a; Supplementary Tables S13 and S14). Head bone mineral content (BMC) correlated positively with calvarial thickness (partial *r* = 0.539 to 0.634) and volume (*r* = 0.520 to 0.633) in all four regions. Thickness and volume accounted for 112 of the 138 genetic correlations, including occipital volume with head BMC (*r*_g_ = 0.708, 95% CI 0.646 to 0.770, *P* = 3.67 × 10^-110^). Surface area correlated positively with head BMC but negatively with all 48 non-head DXA measures; 190 of these 192 associations were significant. The only negative genetic correlations involved bilateral parietal mean curvature and head BMC (*r*_g_ = −0.297 and −0.356). Thickness and volume therefore showed positive associations with head mineral measures at both levels, while surface area showed opposing phenotypic associations with head and non-head measures.

**Fig. 4.**
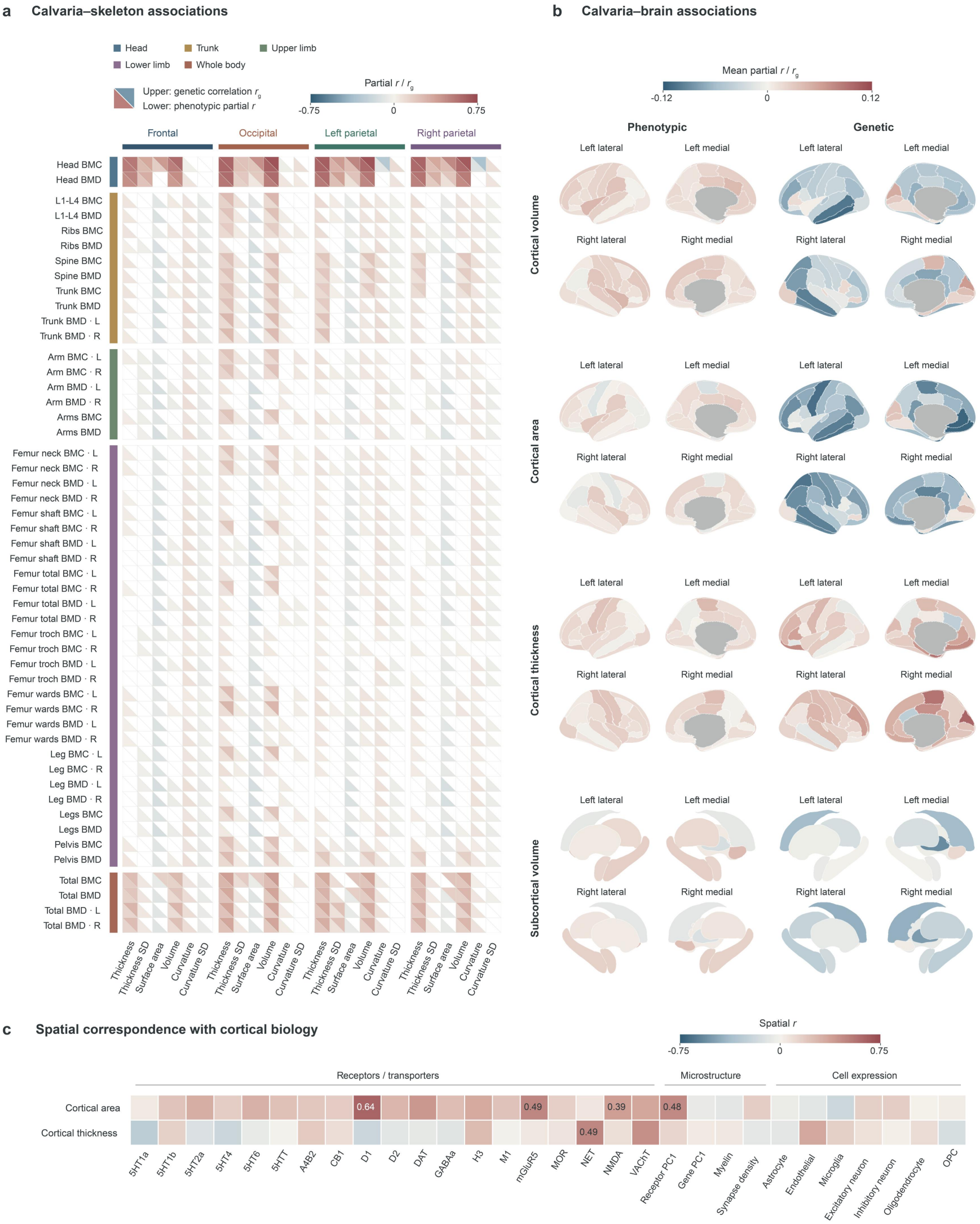
Cross-system associations of regional calvarial morphology with systemic bone mineral measures and brain architecture. **(a)** Associations between 24 calvarial traits and 50 DXA traits (lower-left: partial Pearson *r*; upper-right: bivariate LDSC *r*_g_; saturated triangles mark Bonferroni-adjusted *P* < 0.05 across 50 DXA traits per calvarial trait). **(b)** Signed mean partial correlations (left) and genetic correlations (right) averaged across 24 calvarial traits for cortical volume, surface area, and thickness (62 DKT regions) and subcortical volumes (14 structures). **(c)** Spatial Pearson correlations of aggregate calvarial–cortical surface-area and thickness association maps with 30 normative molecular and microstructural maps; labels mark BrainSMASH FDR-adjusted *P* < 0.05 across 60 tests. BMC, bone mineral content; BMD, bone mineral density.

Across 200 structural brain IDPs, 2,989 of 4,800 phenotypic associations were significant (Fig. 4b; Supplementary Table S15; Supplementary Figs. S39–S63). Surface area accounted for 725 associations, including 714 positive associations. Frontal calvarial surface area correlated positively with left lateral orbitofrontal volume (partial *r* = 0.207, 95% CI 0.197 to 0.216, *P* = 1.63 × 10^-351^). Occipital thickness correlated negatively with all 62 cortical surface-area measures. Of 205 significant genetic correlations, 203 were negative and 196 involved thickness or volume. These included right parietal thickness with left rostral anterior cingulate surface area (*r*_g_ = −0.345, 95% CI −0.450 to −0.241, *P* = 1.82 × 10^-8^; Supplementary Table S16; Supplementary Figs. S64–S87). Thus, surface area had broad positive phenotypic associations with brain structure, whereas negative genetic correlations were concentrated in thickness and volume.

We compared cortical maps of the mean signed partial correlation across all 24 calvarial traits with biological reference maps (Fig. 4c; Supplementary Table S18). The cortical surface-area association map correlated with dopamine D1 receptor density (*r* = 0.637; BrainSMASH *P* = 0.0060; spin *P* = 0.0060). BrainSMASH also supported associations with mGluR5 receptor density (*r* = 0.491, *P* = 0.0060) and NMDA receptor density (*r* = 0.389, *P* = 0.0120). Developmental and evolutionary maps showed no significant associations. D1 receptor density provided the clearest correspondence across both spatial tests: regions with higher D1 receptor density showed more positive calvarial–cortical surface-area associations.

### Colocalization identifies shared skeletal and brain signals at specific loci

Colocalization identified 209 calvarial–DXA pairs and 28 calvarial–brain pairs across 16 genomic regions (Fig. 5a; Supplementary Tables S19 and S20). Thickness and volume accounted for 192 of the 209 DXA pairs (91.9%). Near *WNT1–WNT10B*, occipital volume colocalized separately with head BMD and right precuneus cortical surface area (both PPH4 > 0.999 under the most conservative prior; Fig. 5b). At *EGFR–SEC61G*, surface area in all four calvarial regions colocalized with bilateral thalamic volumes (PPH4 = 0.961 to 0.972; Fig. 5c). These pairwise results supported shared signals for occipital volume, head BMD and cortical surface area near *WNT1–WNT10B*, and for calvarial area and thalamic volume at *EGFR–SEC61G*.

**Fig. 5.**
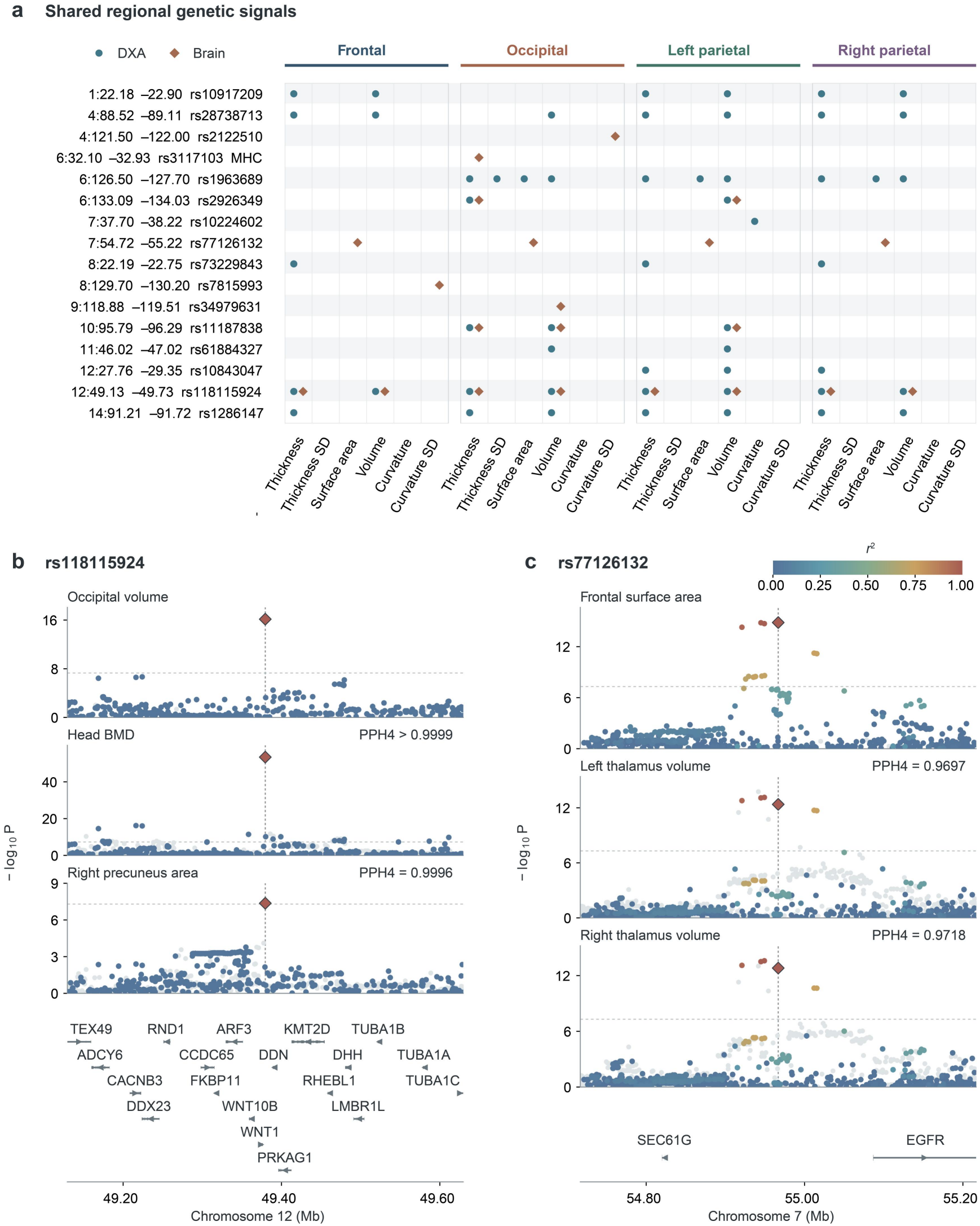
Locus-resolved colocalization of calvarial morphology with skeletal mineral traits and brain structure. **(a)** Stringent colocalization across 16 merged genomic blocks (GRCh37 Mb intervals and index SNPs; MHC flagged) and 24 calvarial traits for DXA (blue circles) and brain IDPs (brown diamonds). Criteria were PPH4 > 0.8 across *p*_12_ = 10^-6^, 10^-5^, and 5 × 10^-5^, shared-SNP *P* ≤ 5 × 10^-8^ in both traits, ≥ 50% coverage, and calvarial index-SNP retention. **(b)** Regional plots around rs118115924 on chromosome 12 (WNT1–WNT10B–KMT2D–DHH) for occipital volume, head BMD, and right precuneus cortical surface area. **(c)** Regional plots around rs77126132 on chromosome 7 (EGFR–SEC61G) for frontal surface area and bilateral thalamic volumes. Points show −log_10_(*P*), colored by 1000 Genomes European LD *r*^2^ with the index variant (diamonds). PPH4 values reflect conservative prior *p*_12_ = 10^-6^.

### Calvarial protein associations are enriched for extracellular matrix pathways

Among 4,832 participants, 252 significant associations involved 98 plasma proteins (Fig. 6a; Supplementary Table S21). Occipital volume and thickness had the most associations, with 54 and 52, respectively. Osteomodulin (OMD) was positively associated with occipital volume (*β* = 0.132, 95% CI 0.100 to 0.164, *P* = 1.16 × 10^-12^) and negatively associated with right parietal mean curvature (*β* = −0.141, 95% CI −0.176 to −0.107, *P* = 1.83 × 10^-12^). OMD and COL1A1 both showed positive associations with bone volume in all four regions and negative associations with bilateral parietal mean curvature. Enrichment highlighted collagen-containing extracellular matrix (*P* = 1.40 × 10^-3^), glycosaminoglycan binding (*P* = 0.0145), glycosaminoglycan metabolism (*P* = 7.27 × 10^-4^) and extracellular matrix degradation (*P* = 2.68 × 10^-3^). Tissue enrichments included blood vessels, liver, brain and adipose tissue (Fig. 6b; Supplementary Table S22; Supplementary Fig. S92). The high-confidence physical PPI network contained 15 interactions among 16 proteins. ACAN and PTPRZ1 each had four connections and formed a connected core with BCAN and NCAN (Fig. 6c; Supplementary Tables S23 and S24). OMD and COL1A1 were associated with greater bone volume and lower parietal mean curvature. Extracellular matrix and glycosaminoglycan-related proteins were prominent in both enrichment and interaction analyses.

**Fig. 6.**
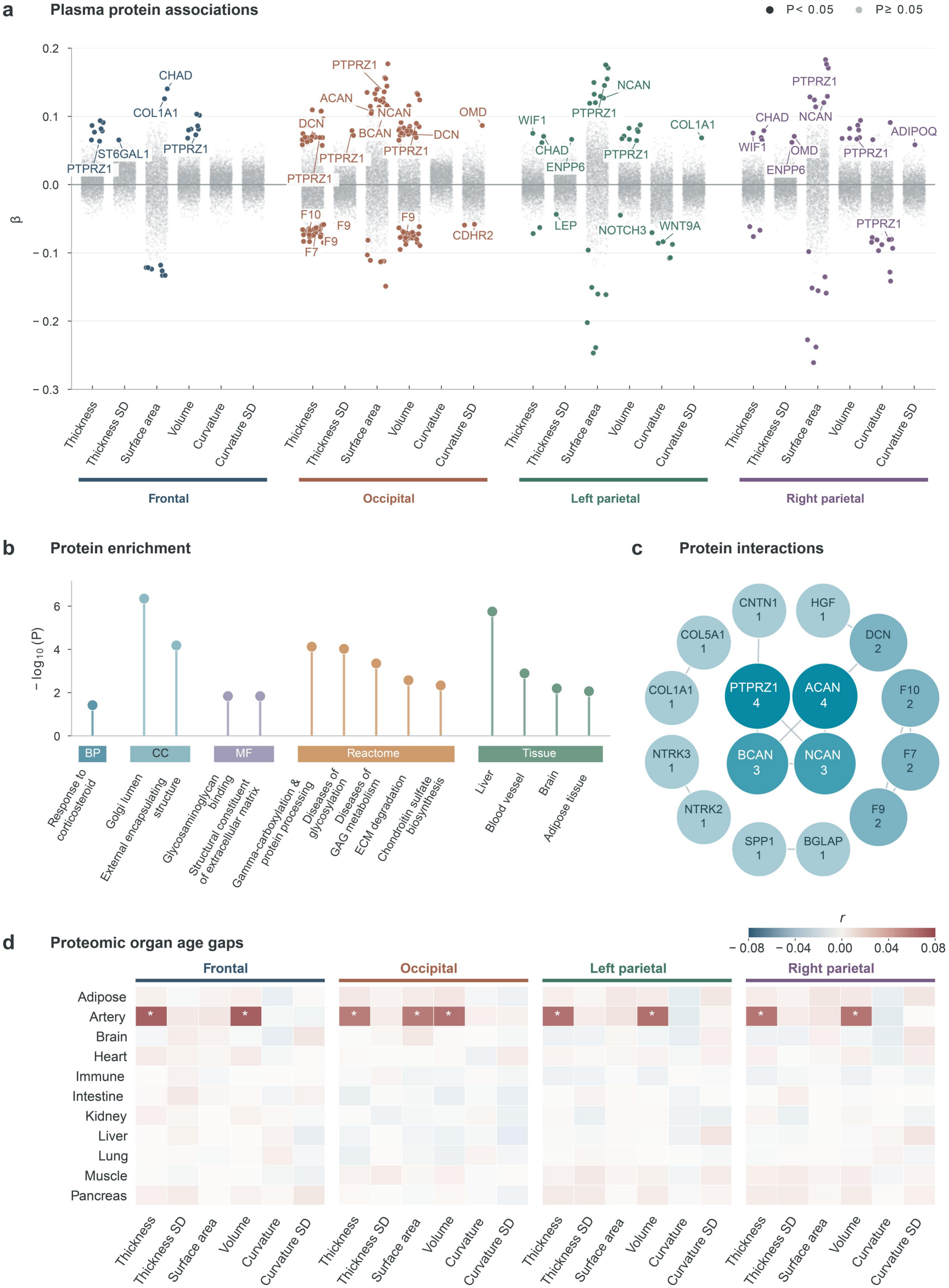
Plasma protein associations, extracellular matrix networks and proteomic organ age gaps. **(a)** Standardized coefficients (*β*) across 24 calvarial traits and 2,920 baseline plasma proteins. Colored points pass Bonferroni-adjusted *P* < 0.05 per calvarial trait. **(b)** Functional and tissue enrichments of the 98 associated proteins against 2,902 panel genes (FDR −log_10_(*P*)). **(c)** PPI network (score ≥ 700; 16 connected target nodes shown, sized and shaded by degree). **(d)** Partial Pearson correlations between 24 calvarial traits and 11 proteomic organ age gaps (Bonferroni-adjusted *P* < 0.05 across 11 organs per calvarial trait).

Across 11 proteomic organ age gaps in 3,369 participants, all nine significant associations involved the arterial proteomic age gap (Fig. 6d; Supplementary Table S36). Associations were positive for thickness and volume in all four regions and for occipital surface area (partial *r* = 0.057 to 0.070). Frontal volume had the largest coefficient (*r* = 0.070, 95% CI 0.036 to 0.104, *P* = 5.30 × 10^-4^). No other organ age gap showed significant associations. Higher arterial proteomic age gaps were consistently associated with greater calvarial thickness and volume across all four regions.

### Surface geometry carries prominent disease-related genetic associations

Across 332 diagnoses, 76 significant associations involved 22 prevalent diseases (Fig. 7a; Supplementary Table S28; Supplementary Fig. S93). Osteoporosis was associated with lower occipital thickness (*β* = −0.151, 95% CI −0.208 to −0.095, *P* = 4.84 × 10^-5^) and larger surface area in all four regions, including the occipital region (*β* = 0.133, 95% CI 0.101 to 0.166, *P* = 2.69 × 10^-13^). Type 2 diabetes and hypertension were associated with smaller regional surface areas and higher mean curvature. Endometriosis was associated with higher left parietal mean curvature (*β* = 0.119, 95% CI 0.060 to 0.178, *P* = 0.0252). Prospective analyses identified ten associations across five incident diagnoses, including left parietal volume with cataract and right parietal mean curvature with sleep disorders (hazard ratio, HR = 1.532, 95% CI 1.244 to 1.887, *P* = 0.0199; Supplementary Table S29; Supplementary Fig. S94). Clinical associations covered thickness and volume measures as well as surface geometry, with osteoporosis associated with lower thickness and larger surface area.

**Fig. 7.**
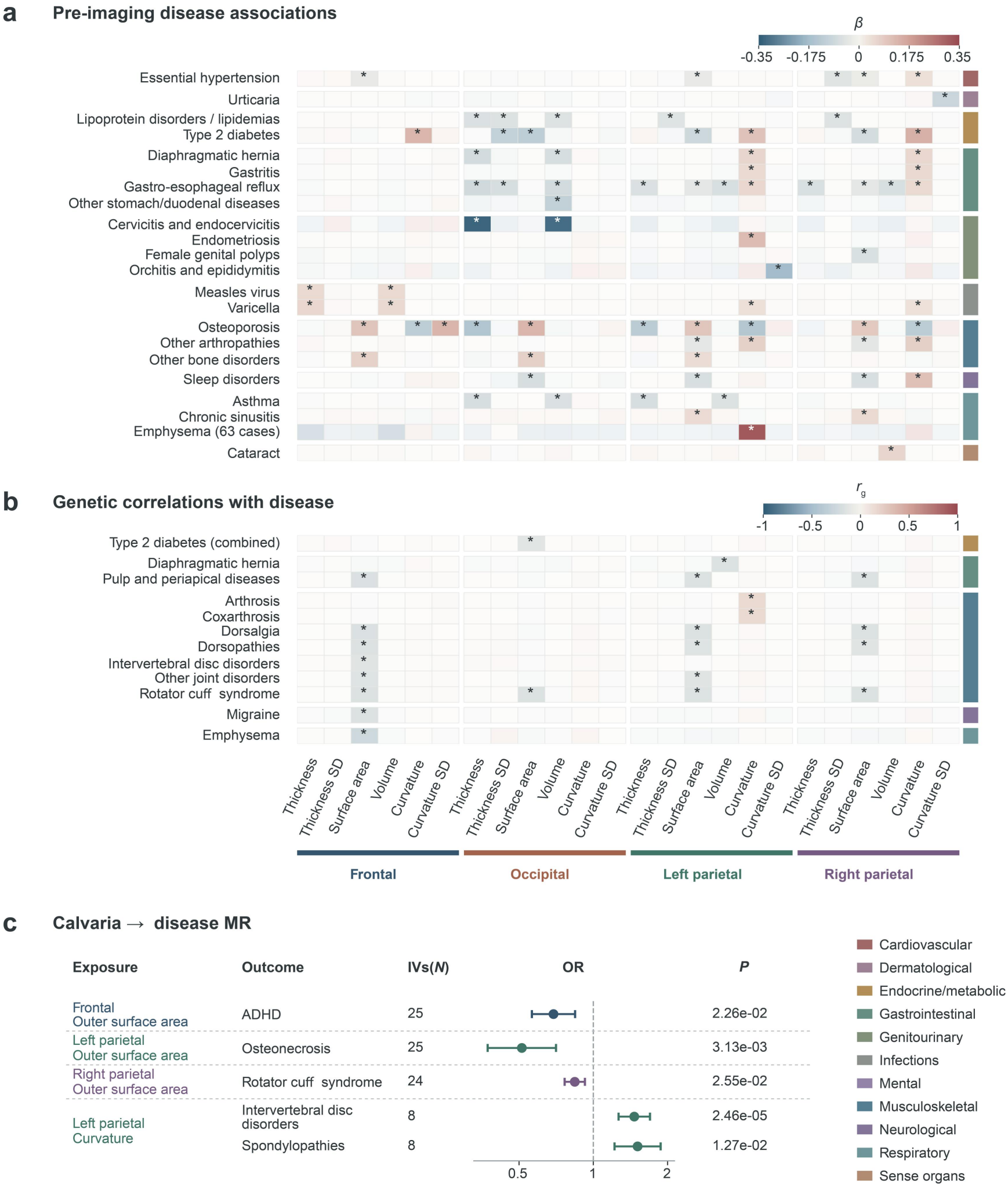
Disease associations, genetic correlations and Mendelian randomization. **(a)** Associations of calvarial traits with diseases. **(b)** LDSC genetic correlations (rg) of calvarial traits with diseases. Saturated cells and asterisks mark Bonferroni-adjusted *P* < 0.05 per calvarial trait. **(c)** All five Bonferroni-significant forward inverse-variance-weighted (IVW) Mendelian randomization (MR) estimates (OR and 95% CI; IVs(*N*), instrument count). Reverse MR results are in Supplementary Table S31 and Supplementary Fig. S95.

Disease-related genetic associations were concentrated in surface geometry. Across 75 disease GWAS, 22 genetic correlations involved 12 diseases, and 19 involved surface area (Fig. 7b; Supplementary Table S30). Surface area correlated negatively with rotator cuff syndrome in all four regions and with dorsalgia in the frontal and bilateral parietal regions. The frontal surface area–dorsalgia correlation was −0.170 (95% CI −0.242 to −0.097, *P* = 3.28 × 10^-4^). Left parietal mean curvature correlated positively with arthrosis and coxarthrosis. Surface area and curvature therefore showed complementary associations with musculoskeletal disease: negative correlations for surface area and positive correlations for mean curvature.

All five significant forward Mendelian randomization (MR) associations involved surface area or mean curvature, with estimates expressed per SD higher genetically predicted calvarial trait (Fig. 7c; Supplementary Table S31). Higher left parietal mean curvature was associated with higher odds of intervertebral disc disorders (OR = 1.466, 95% CI 1.266 to 1.697, *P* = 2.46 × 10^-5^) and spondylopathies. Larger surface area was associated with lower odds of osteonecrosis for the left parietal region, rotator cuff syndrome for the right parietal region (OR = 0.841, 95% CI 0.765 to 0.925, *P* = 0.0255), and disturbance of activity and attention for the frontal region (OR = 0.690, 95% CI 0.564 to 0.844, *P* = 0.0226). Reverse MR identified 14 associations across four disorders, including 11 single-variant estimates for Parkinson disease (Supplementary Table S31; Supplementary Fig. S95). Both genetic correlation and forward MR showed inverse associations between surface area and rotator cuff syndrome. Forward MR also showed positive associations between parietal mean curvature and spinal disorders.

## Discussion

Studies of skull shape^7–10^, head bone mineral density (BMD), and marrow adiposity^11–15^ have overlooked regional and structural diversity across calvarial bones interacting with the meninges and brain^2–5^. In 46,292 UK Biobank adults^36^, we characterized this diversity through 24 regional calvarial wall and surface traits. In females, older age was associated with greater calvarial thickness, bone volume, and outer surface area across all four calvarial bones, whereas the direction of age associations in males varied among individual calvarial bones. Genetic and spatial analyses identified 37 novel skeletal loci, human sutural enrichment across all traits, and mouse neural enrichment confined to calvarial surface area. Calvarial thickness and volume captured genetic associations with skeletal mineral traits, inverse genetic correlations with brain structure, and arterial aging, whereas calvarial surface geometry distinguished the structural features accompanying osteoporosis and carried genetic associations with musculoskeletal and neurodevelopmental disorders. Characterizing calvarial bones through wall thickness and volume alongside surface geometry shows that the adult calvarium preserves an enduring record of early development, systemic aging, and disease susceptibility beyond local cranial pathology.

This distinction holds within individual calvarial bones, where mean thickness and volume correlated closely, reflecting greater plate volume per unit area, whereas mean curvature correlated inversely with surface area and weakly with thickness. Genetically, occipital surface area correlated inversely with right parietal mean curvature, the osteogenic Wnt co-receptor *LRP5*^37,38^ influenced thickness, surface area, and volume across all regions, and curvature implicated *SEM1* and gene sets related to morphogenesis and neural plate development.

The distinction between calvarial wall thickness and surface geometry is particularly informative in the context of skeletal aging. Anatomically, calvarial wall thickness spans the outer and inner cortical tables and the intervening diploë, each of which varies across regions and with age^6,15,16,39^. In females, older age was associated with greater thickness, bone volume, and outer surface area throughout the calvarium, with the strongest age associations for thickness in the bilateral parietal bones. This widespread pattern extends beyond the predominantly frontal thickening described in postmenopausal females with hyperostosis frontalis interna^40^ and contrasts with the loss of bone mineral density accompanying the menopausal transition at postcranial skeletal sites^32,41^. The layered architecture of the calvarium offers a possible explanation for this apparent divergence. Computed tomography studies have documented age-related thinning of the calvarial cortical tables in females^6,39^, while recent evidence indicates substantial expansion of the intervening calvarial marrow compartment with age, particularly in females^42^. Expansion of the diploë could therefore accommodate a thicker calvarial wall despite cortical thinning. The accompanying positive age associations with calvarial surface area further suggest that skeletal aging in females encompasses both the internal architecture and external geometry of the calvarium. Together, these observations implicate the adult calvarium as a distinctive site of sex-dependent skeletal remodeling.

Alongside these sex-dependent patterns of adult skeletal remodeling, the genetic architecture of regional calvarial morphology retains features of the developmental organization of the calvarium. Homologous parietal traits showed genetic correlations near unity, whereas occipital curvature SD showed more than twice the heritability of curvature SD elsewhere, consistent with posterior vault formation from multiple dual-lineage ossification centers^18–20^. Together, bilateral concordance and posterior specificity raise two questions: which embryonic tissues unify calvarial traits, and which distinguish wall thickness from surface geometry?

Spatial mapping with gsMap^28^ addresses both questions. In the human coronal-suture atlas at nine post-conception weeks^26^, all 24 traits showed enrichment in perisutural dura and *TWIST1*-enriched sutural mesenchyme, with 23 also enriched in *HHIP*-positive preosteoblasts. Underlying dura inhibits premature suture obliteration^21,43^, whereas sutural mesenchyme, which contains *Gli1*- and *Axin2*-positive niches coordinated with Hedgehog/GLI3 signaling, supplies osteoblasts to growing bone margins^22,23,44,45^. Human *TWIST1* mutations cause coronal synostosis, and vault-shape variants show enrichment in *TWIST1*-sensitive chromatin^10,24,46–48^. Across the E16.5 mouse embryo^27^, cartilage showed the strongest enrichment for thickness and volume in every region, whereas surface area spanned 21 annotations, uniquely including brain and sympathetic nerve. The frontal surface-area candidate *CTNNB1* peaked in human preosteoblasts and mouse choroid plexus.

Gene-level specificity shows how distinct tissues implicate specific regulators. The candidate gene *RUNX2* for left parietal thickness SD peaked in human HHIP-positive preosteoblasts and mouse cartilage. The osteoblast factor *NFIC*^49^, associated with parietal bone volume, showed a parallel pattern across human preosteoblast and sutural spots and mouse cartilage. The parietal plate ossifies directly from mesenchyme^18,26^, where *RUNX2* drives osteoblast maturation and *RUNX2* haploinsufficiency in humans impairs cranial ossification^25,47,50,51^. Mouse *Runx2* also regulates endochondral chondrocyte hypertrophy^38,52,53^; these dual peaks reflect a conserved regulator across distinct skeletogenic tissues and suggest that osteoblast maturation at bone margins shapes parietal thickness uniformity. For occipital curvature SD, the candidate *PRDM5* peaked in human perisutural dura and mouse cartilage primordium; because *PRDM5* drives fibrillar collagen and proteoglycan transcription and prevents matrix fragility^54,55^, dural matrix organization may underlie posterior curvature variability.

Adult skeletal and brain comparisons tested this division. Head DXA-derived skeletal traits carry genetic profiles partially distinct from those of postcranial sites, while BMD loci implicate osteoblast and osteocyte pathways^11–14,30^. Thickness and volume accounted for 112 of the 138 genetic correlations between calvarial and skeletal traits and for 192 of the 209 colocalizations. Their positive correlations with head BMC in all regions, alongside negative non-head DXA-derived skeletal traits correlations for surface area, locate inherited cranial mineral variation in wall dimensions.

By contrast, across 200 structural brain phenotypes^56–58,^ 714 of 725 intracranial-volume-adjusted associations with calvarial surface area were positive. These associations aligned spatially with cortical dopamine D1 receptor density^59–61^, and calvarial surface area colocalized across all regions with thalamic volumes at the *EGFR–SEC61G* locus containing the osteogenic regulator *EGFR*^62^. Patent sutures accommodate brain growth and craniofacial and brain shape share genetic influences^1,9,29,63^, whereas 203 of 205 genome-wide brain genetic correlations were negative and 196 involved thickness or volume. Colocalization^64^ nonetheless pinpointed shared developmental signaling: *WNT1* mutations cause osteoporosis^65^ and *Wnt10b* stimulates osteoblastogenesis^66^, while *Wnt1* patterns posterior brain^67^, *β*-catenin expands cortical precursors^68^, and cortical surface-area GWAS implicate Wnt pathways^57^. Separate colocalizations of occipital volume with head BMD and right precuneus cortical surface area near *WNT1–WNT10B* identify one interval where osteogenic and cortical regulation converge.

Proteomic and disease analyses demonstrate why this distinction matters physiologically and clinically. Osteoblast matrix governs mineralization and bone toughness^31,33,69^. Higher plasma osteomodulin (OMD) and COL1A1^34^ tracked greater bone volume across all four regions and lower bilateral parietal mean curvature. OMD regulates type I collagen fibril assembly^70,71^, enhances BMP2-mediated osteogenesis^72^, and maintains transverse cortical bone size in mice^73^. Collagen assembly may therefore couple bone volume to calvarial contour, alongside glycosaminoglycan pathways^74,75^ and the associations of thickness and volume across all four regions with the arterial proteomic age gap^35^.

Clinically, prevalent osteoporosis paired thinner occipital walls with larger calvarial surface areas across all four calvarial bones. This combination is particularly informative in light of the age-related differences in calvarial morphology observed in females. Whereas greater calvarial surface area accompanied greater wall thickness at older ages in females, the larger calvarial surface area associated with osteoporosis coincided with reduced occipital thickness. The two dimensions of calvarial morphology thus showed concordant associations with age in females but divergent associations with osteoporosis. This pattern parallels postmenopausal endocortical loss accompanied by periosteal diameter expansion at the radius and hip^32,41^, where bone size and microarchitecture independently influence fragility^13,76–78^. Joint profiling of calvarial wall thickness and surface geometry may therefore help distinguish the structural features of skeletal aging from those accompanying systemic bone fragility. In diabetes and hypertension, calvarial surface areas were smaller and mean curvature was higher, extending the clinical associations of calvarial geometry beyond disorders of skeletal mineralization to common cardiometabolic diseases.

Genetically, calvarial surface area accounted for 19 of 22 disease correlations^79^, including inverse correlations with dorsalgia and rotator cuff syndrome, complemented by positive correlations between mean curvature and arthrosis. All five significant forward Mendelian randomization associations^80,81^ involved surface area or mean curvature. The convergence of genetic correlation and Mendelian randomization for rotator cuff syndrome is particularly notable, linking calvarial surface geometry to disease susceptibility at a distant musculoskeletal site. Genetically predicted left parietal mean curvature increased the risk of intervertebral disc disorders and spondylopathies, whereas larger parietal surface area lowered the risk of rotator cuff syndrome^82,83^ and osteonecrosis. These findings align with disc pathology involving sulfate transport (*SLC13A1*), proteoglycan sulfation (*CHST3*), cartilage loci, and aggrecan-mediated load bearing^84–88^. Together with the enrichment of calvarial protein associations in glycosaminoglycan metabolism, these observations raise the possibility that shared extracellular matrix biology contributes to the relationship between calvarial geometry and spinal disease. Larger genetically predicted frontal surface area lowered attention-deficit/hyperactivity disorder (ADHD) risk, aligning with shared ADHD–intracranial-volume genetics^89,90^, delayed cortical surface maturation^91,92^. The anatomical distribution of these associations links parietal surface geometry to musculoskeletal susceptibility and frontal surface area to neurodevelopmental susceptibility, extending emerging evidence for systemic disease associations of central nervous system morphology^93^.

As developing sutures supply bone around the expanding brain, adult calvarial anatomy preserves genetic signals from dural–sutural niches and embryonic skeletogenic tissues^22,26,27^ in two distinct structural readouts. Calvarial wall thickness and bone volume capture osteogenic programs shared with systemic mineralization, bone–brain polygenic partitioning, and arterial aging, whereas calvarial outer surface area and curvature index coordinated cranial–cortical expansion and inherited musculoskeletal and neurodevelopmental susceptibility. The concordant associations of greater calvarial thickness, bone volume, and surface area with older age in females extend this developmental perspective into adult skeletal remodeling. In osteoporosis, the coexistence of occipital wall thinning and larger calvarial surface area illustrates how these structural dimensions can diverge in disease. Parietal surface geometry further links the calvarium to spinal and shoulder disorders, while frontal surface area connects calvarial morphology to attention-related susceptibility. These systematic characterizations establish the human calvarium as a structured biological interface linking embryonic morphogenesis, sex-dependent skeletal aging, matrix homeostasis, and multisystem disease (Fig. 8).

**Fig. 8.**
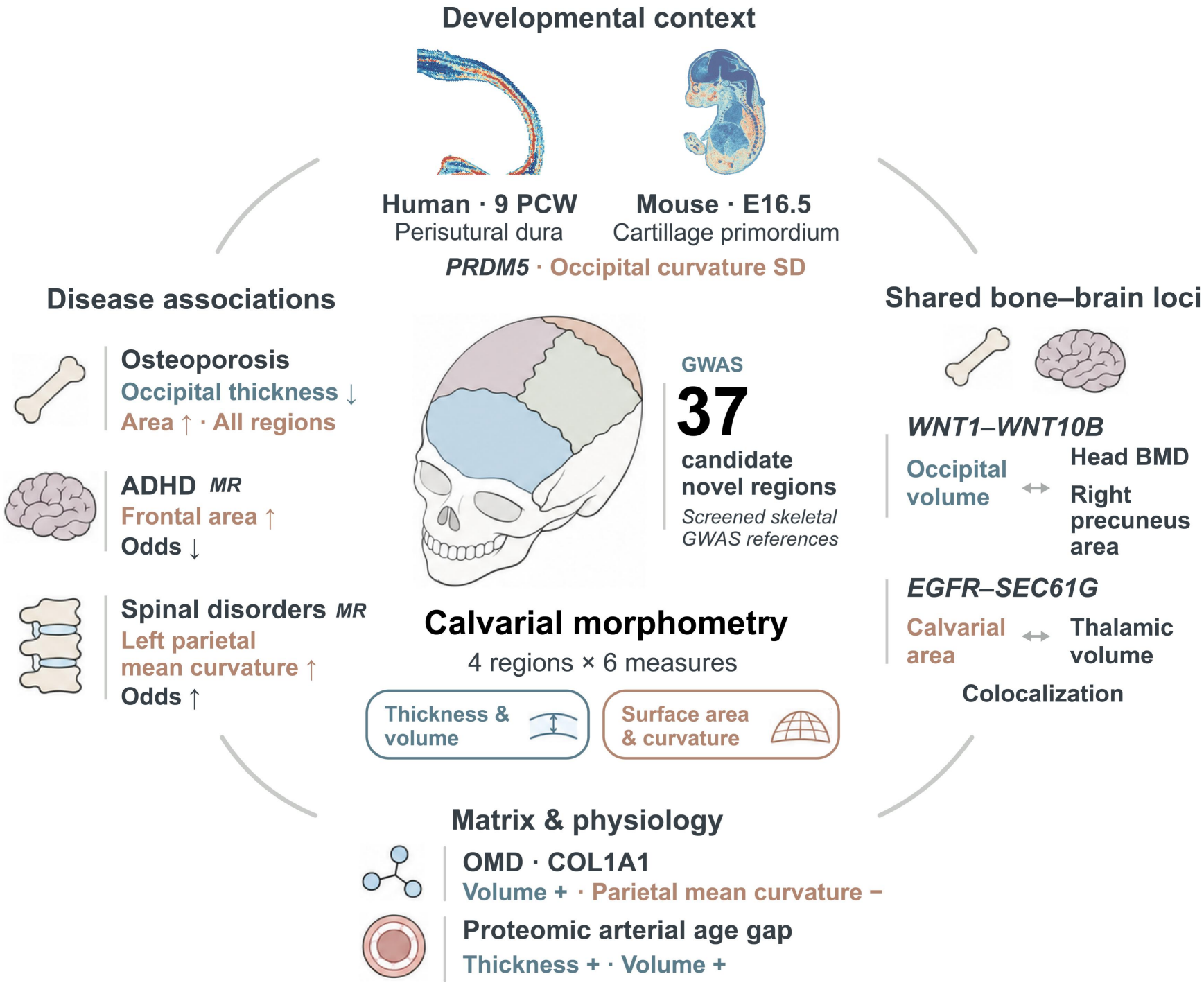
Integrative overview of human calvarial morphology. Twenty-four calvarial traits (four regions × six measures) form two complementary dimensions: thickness and volume (blue) and surface area and curvature (orange). The four surrounding panels summarize representative findings in developmental context, shared bone–brain loci, matrix and physiology, and disease associations. ↑/↓ and +/− indicate the direction of associations, and ↔ indicates colocalization. PCW, post-conception weeks; E16.5, embryonic day 16.5; BMD, bone mineral density; MR, Mendelian randomization; ADHD, attention-deficit/hyperactivity disorder.

Two directions for future research follow from these findings. First, our adult measurements were cross-sectional; longitudinal repeat assessments of the same participants^36,94^ can directly test within-person age trajectories of regional thickness, volume, and surface geometry. Second, the human section at nine post-conception weeks sampled the coronal suture and frontal bone^26^; profiling sagittal, lambdoid, and metopic sutures across additional gestational ages^45^ will further localize parietal and occipital developmental signals.

## Conclusion

In summary, this study reveals how distinct dimensions of human calvarial morphology encode complementary biological programs linking embryonic dural – sutural development, extracellular matrix biology, and shared bone–brain genetics to skeletal mineralization, cortical organization, and arterial aging. The association of older age with greater calvarial thickness, bone volume, and surface area in females highlights a distinctive pattern of sex-dependent skeletal remodeling. By redefining the adult calvarium from a passive protective shell into a structured multisystem interface, this work illuminates shared biological pathways underlying skeletal aging and musculoskeletal, vascular, and neurodevelopmental disorders.

## Methods

### Study cohort and participants

We analyzed prospective genetic, multimodal imaging, proteomic, and linked health-record data from UK Biobank^95^. UK Biobank received ethical approval from the North West Multi-Centre Research Ethics Committee (REC reference 11/NW/0382; renewed 16/NW/0274 and 21/NW/0157), and all participants provided electronic informed consent at recruitment. This study was conducted under UK Biobank application number 71901; analyses of publicly available summary-level data, including FinnGen^79^ release 13, required no additional ethical approval. Participants with first-imaging-visit (instance 2) T1-weighted head MRI^36^ passing calvarial quality control formed the primary cohort (*N* = 46,292), including the White British GWAS subset (*N* = 39,083) and the complete-covariate phenotypic sample (*N* = 37,178; proteomics *N* = 4,832).

### Calvarial morphometry

Defaced instance-2 T1-weighted head MRI scans were segmented in native space using pretrained TissUnet^17^, and the Boney head-bone atlas^16^ was affinely registered to each full-head volume to define frontal, occipital, left parietal, and right parietal regions. Regional bone volume (mL) was computed from native bone-labeled voxel counts and voxel volume. From a Gaussian-smoothed bone mask (σ = 1 mm), we extracted the 0.5 external isosurface mesh (cosine threshold 0.25) and summed physical triangle areas per region to obtain outer surface area (cm^2^), excluding internal cut faces.

Calvarial wall thickness (mm) was sampled along inward normals through the raw native-space mask at 0.25-mm steps (0.5–20 mm, excluding a 3-mm border) to yield area-weighted mean thickness and thickness SD. Signed local mean curvature H = (k1 + k2)/2 (mm^-1^; H = +1/R for a convex sphere) was estimated on the external surface via weighted local quadratic fits within an 8-mm radius (normal dot product > 0.5, ≥50 points, condition number < 10^4^, weights = area × exp(−2(d/8)^2^)), yielding regional mean curvature and curvature SD over a 3-mm exterior-trimmed domain (core3mm) retaining inter-regional interfaces. Automated quality control required finite values across all 24 traits, no unusable flags, thickness valid-area fraction ≥ 0.90, curvature valid-area fraction ≥ 0.95, and anatomical-order checks, retaining full distribution tails.

### Covariates, inter-trait correlations and age-by-sex GAMs

Phenotypic models adjusted for 13 complete-case covariates without imputation: imaging age (21003-2.0), baseline Townsend deprivation index (22189-0.0), body mass index (21001-2.0), sleep duration (1160-2.0), physical activity (22040-2.0), standing height (50-2.0), intracranial volume (ICV, 26521-2.0), sex (31-0.0), ethnicity (21000-0.0), smoking (20116-2.0), alcohol use (20117-2.0), education (6138-2.0 to 6138-2.5), and imaging center (54-2.0). Unadjusted correlations across 276 pairs (*N* = 46,292) used Pearson (Fisher-z 95% CIs) and Spearman tests with Benjamini–Hochberg false discovery rate (BH-FDR) control. Age-by-sex associations (*N* = 37,178) used generalized additive models (GAMs; Gaussian identity link) with natural cubic splines. Orthogonalizing nonlinear basis functions separated 1-df linear (trait SD per age SD), 4-df nonlinear, and 5-df joint terms across 11 contrasts via HC3 robust Wald tests (Bonferroni-adjusted across 24 traits per contrast).

### Genome-wide association studies and heritability

Autosomal GWAS of the 24 calvarial traits were run in REGENIE^96^ v4.1.3 (*N* = 39,083), adjusting for genetic sex, age, and gene PC1–PC20. Step 1 used leave-one-chromosome-out fivefold cross-validation (block size 1,000; MAC ≥ 100, MAF ≥ 0.01, missingness ≤ 0.01, Hardy–Weinberg equilibrium [HWE] *P* ≥ 10^-6^). Step 2 tested 4,040,603 imputed biallelic SNPs (block size 400; MAF ≥ 0.01, missingness ≤ 0.01, HWE P ≥ 10^-6^, MAC ≥ 20; *P* < 5 × 10^-8^). SNP heritability (h²) and within-calvarium genetic correlations (*r*_g_; BH-FDR across 276 pairs) were estimated in LDSC^97,98^ v3.0.1 using European GRCh38 LD scores and HapMap3 variants outside the extended MHC (chr6:25–34 Mb) with free intercepts.

### Functional annotation and novel loci

Genomic loci and annotations were defined in FUMA^99^ v1.8.2 using *P* < 5 × 10^-8^, independent *r*^2^ < 0.6, lead *r*^2^ < 0.1, candidate *P* < 0.05, 250-kb merging, 10-kb positional mapping, and xQTL lookup. MAGMA^100^ tested 18,021 genes, 17,003 gene sets, and GTEx^101^ v8 profiles (30 general, 54 specific tissues) (Bonferroni per family and trait). Candidate novel skeletal loci required no associations (*P* < 5 × 10^-6^) within merged intervals across 50 dual-energy X-ray absorptiometry (DXA) GWAS, published cranial/skeletal GWAS, 200 brain GWAS, and GWAS Catalog records.

### Embryonic spatial genetic mapping

GWAS summary statistics were mapped onto embryonic spatial transcriptomics via gsMap^28^ v2.0.0b2 across the 9-post-conception-week (9-PCW) human coronal-suture Visium section^26^ (3,335 spots, 17,544 genes; dominant cell2location labels yielding nine annotations) and E16.5 mouse whole-embryo MOSTA E1S1 section^27^ (121,767 spots/cells mapped via human–mouse homologs). One-sided spot-level stratified LDSC *P* values were combined via Cauchy combination and BH-FDR-adjusted across 155 planned atlas–annotation tests per trait (unavailable tests set to *P* = 1). For MAGMA-supported candidates, we evaluated median gsMap gene specificity scores (GSS) per annotation and spot-level Pearson correlations with trait spatial signals.

### Skeletal DXA associations

Associations with 50 instance-2 DXA-derived skeletal traits^30^ (23 bone mineral content [BMC], 27 bone mineral density [BMD]) were tested phenotypically via standardized HC3 ordinary least squares (OLS) and covariate-residualized partial Pearson correlations across the 13 covariates. External bivariate LDSC^98^ used harmonized autosomal non-palindromic HapMap3 SNPs (MAF ≥ 0.01, INFO ≥ 0.9) across the 50 DXA GWAS^30^ with free intercepts. Both analyses applied Bonferroni correction across 50 traits per calvarial trait.

### Brain imaging associations

Phenotypic associations were tested against 200 structural brain imaging-derived phenotypes (IDPs; volume, surface area, and thickness across 62 cortical DKT parcels plus 14 ASEG subcortical volumes) and 210 resting-state ICA edges) via standardized HC3 OLS and partial Pearson correlations. External bivariate LDSC^98^ harmonized autosomal non-palindromic HapMap3 SNPs (MAF ≥ 0.01, INFO ≥ 0.9) across 200 Oxford BIG40^58^ structural brain IDP GWAS with free intercepts (Bonferroni across 200 structural or 210 functional traits per calvarial trait).

### Cortical chemoarchitectural alignment

Signed partial correlations for cortical surface area and thickness were averaged equally across all 24 calvarial traits in 62 DKT parcels (Connectome Workbench v2.2.1) and correlated with 30 normative molecular and microstructural maps (19 PET receptor/transporter maps and SVD PC1^61^; myelin, synapse density, Allen Human Brain Atlas abagen-processed expression PC1, and seven cell-type maps^102–104^) and four right-hemisphere developmental and evolutionary maps. Two-sided Monte Carlo P values used 10,000 BrainSMASH surrogates^60^ and 10,000 spherical spins^59^ (BH-FDR across 60 molecular/microstructural and eight developmental/evolutionary tests per null).

### Genetic colocalization

Single-signal approximate Bayes factor colocalization^64^ was run against all 250 DXA and brain traits across 843 trait-specific calvarial loci (*P* < 5 × 10^-8^, *r*^2^ = 0.1 within 1,000 kb; ±250-kb windows; 210,750 tests). Summary statistics (MAF ≥ 0.01; external INFO ≥ 0.9) were harmonized to the 1000 Genomes European GRCh37 reference^105^. Default colocalization required PPH4 > 0.8 (p_1_ = p_2_ = 10^-4^, p_12_ = 10^-5^), ≥50% shared-SNP coverage, and index-SNP retention; stringent colocalization additionally required PPH4 > 0.8 across p12 = 10^-6^ and 5 × 10^-5^ and shared-SNP *P* ≤ 5 × 10^-8^ in both traits.

### Plasma proteomics and pathway enrichment

Plasma proteins were measured using Olink Explore proximity extension assays in the UK Biobank Pharma Proteomics Project and provided as log_2_ normalised protein expression (NPX)^34^. Missing expression values were imputed using the Python package miceforest. For each protein, predictors were proteins missing in no more than 30% of participants; we generated one imputed dataset using up to five iterations and otherwise default parameters. Standardized baseline levels of 2,920 plasma proteins were regressed on each standardized calvarial trait and the 13 covariates (*N*= 4,832) via HC3 OLS (Bonferroni across 2,920 proteins per trait). The 98 associated proteins were tested against 2,902 uniquely mapped background genes via one-sided hypergeometric enrichment across MSigDB Gene Ontology^106^, Reactome^107^, KEGG, and 37 Human Protein Atlas v26 tissue-high sets^108^ (library-wise BH-FDR), and mapped onto STRING^109^ v12 physical protein–protein interactions (PPI; score ≥ 700).

### Proteomic organ age gaps

Proteomic ages were obtained using the Olink-based organ-ageing framework^110^, which predicts chronological age from organ-enriched protein panels using LASSO regression. The 11 measures covered adipose tissue, artery, brain, heart, immune system, intestine, kidney, liver, lung, muscle and pancreas. Organ age gaps were calculated as predicted organ age minus chronological age and standardised within the analysis sample. Organ age gaps and calvarial traits were covariate-residualized in 3,369 complete-covariate participants to compute partial Pearson correlations (Bonferroni across 11 organs per calvarial trait).

### Proteomic cis-Mendelian randomization and cis-colocalization

Across the 98 associated proteins (71 instrumentable autosomal), we evaluated cis-Mendelian randomization^80,81,111^ (cis-MR; gene body ± 1 Mb; UKB-PPP European GWAS^34^; *P* < 5 × 10^-8^, *F* > 10, *r*^2^ = 0.001 within 10,000 kb; Wald ratio or inverse-variance-weighted [IVW], plus weighted-median and MR-Egger) and coloc v5.2.3 cis-colocalization^64^ (p_12_ = 10^-6^, 10^-5^, 5 × 10^-5^; ≥ 50% coverage).

### Clinical disease associations

UK Biobank First occurrences (Category 1712) were mapped to phecodeX^112^, yielding 332 sex-consistent diseases with >100 dated cases (up to *N* = 37,168). Prevalent analyses (diagnoses preceding MRI) regressed standardized calvarial traits on disease status and the 13 covariates via HC3 OLS. Incident analyses (post-MRI diagnoses through 31 October 2022; ≥20 events, *N* ≥ 500) used Cox proportional-hazards models stratified by imaging center and ethnicity, adjusting for remaining covariates to estimate hazard ratios (HRs; Bonferroni across 332 diseases per trait per design).

### Disease genetic correlations and bidirectional Mendelian randomization

External disease genetics evaluated 75 GWAS (74 FinnGen release 13 endpoints^79^, including 47 prespecified^93^ and 28 ICD-matched to the 25 clinical hits, plus one GWAS Catalog Lewy body dementia GWAS) using bivariate LDSC across 1,800 pairs (Bonferroni across 75 diseases per trait) and bidirectional two-sample MR^80,81,111^ across 3,600 comparisons. MR independently selected non-palindromic instruments (*P* < 5 × 10^-8^, *F* > 10, *r*^2^ = 0.001 within 10,000 kb) per direction, using Wald ratio or IVW primary estimates with weighted-median, MR-Egger, Cochran’s Q, Egger-intercept, and leave-one-out sensitivity analyses. Forward estimates represent odds ratios (ORs) per 1-SD higher calvarial trait and reverse estimates represent trait-SD change per disease log-odds (Bonferroni across 75 diseases per trait and direction).

### Statistical analysis

Except for one-sided functional enrichment and spot-level stratified LDSC tests, all tests were two-sided with unadjusted 95% CI. Significance was defined at adjusted *P*< 0.05 using the analysis-specific Bonferroni or BH-FDR procedures above; association P values in the Results reflect these adjustments, while genome-wide selection thresholds and Bayesian priors are stated separately.

### Data availability and code availability

UK Biobank data are available to approved researchers (application number 71901) through https://www.ukbiobank.ac.uk/. All software and methods used in this study are publicly available and described in the Methods section. Custom analysis code is available at https://github.com/shaomin-wh/Calvaria.

## Data Availability

UK Biobank data are available to approved researchers (application number 71901) through https://www.ukbiobank.ac.uk/.

## Acknowledgements

We want to acknowledge the participants and investigators of the UK Biobank (application number: 71901) and FinnGen studies. We are grateful to all authors and institutions that made gene expression, cortical annotations, and GWAS summary-level data publicly available.

## Contributors

Min Shao designed the study; Min Shao performed data analysis. The original draft was written by Min Shao; Ya-Zhuo Kong and Xiao-Min Lin performing review and editing. All authors reviewed and accepted the final draft of the manuscript.

