## Supplemental Figures for "Genetic architecture and multisystem associations of regional human calvarial morphology"

### Catalog



Supplementary Fig. S1~S6. Age and sex associations. ... 1~6

Supplementary Fig. S7. Distributions of 24 calvarial traits. ... 7

Supplementary Fig. S8~S31. GWAS of 24 calvarial traits. ... 8~31

Supplementary Fig. S32. Phenotypic and genetic correlations among 24 calvarial traits. ... 32

Supplementary Fig. S33. Human 9 PCW calvaria spatial associations. ... 33

Supplementary Fig. S34. Human 9 PCW calvaria annotations. ... 34

Supplementary Fig. S35. Human 9 PCW calvaria annotation associations. ... 35

Supplementary Fig. S36. Mouse E16.5 embryo spatial associations. ... 36

Supplementary Fig. S37. Mouse E16.5 embryo annotations. ... 37

Supplementary Fig. S38. Mouse E16.5 embryo annotation associations. ... 38

Supplementary Fig. S39. Manhattan Plots: Phenotypic and genetic associations with brain structure. ... 39

Supplementary Fig. S40~S63. Phenotypic brain associations with 24 calvarial traits. ... 40~63

Supplementary Fig. S64~S87. Genetic brain associations with 24 calvarial traits. ... 64~87

Supplementary Fig. S88~S99. GWAS gene-set enrichment. ... 88~99

Supplementary Fig. S90~S91. GWAS tissue expression enrichment. ... 90~91

Supplementary Fig. S92. Functional and tissue enrichment of associated proteins. ... 92

Supplementary Fig. S93. Associations with pre-imaging diseases. ... 93

Supplementary Fig. S94. Associations with incident diseases. ... 94

Supplementary Fig. S95. Multi-instrument disease-to-calvaria Mendelian randomization. ... 95

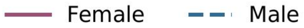


**Frontal**

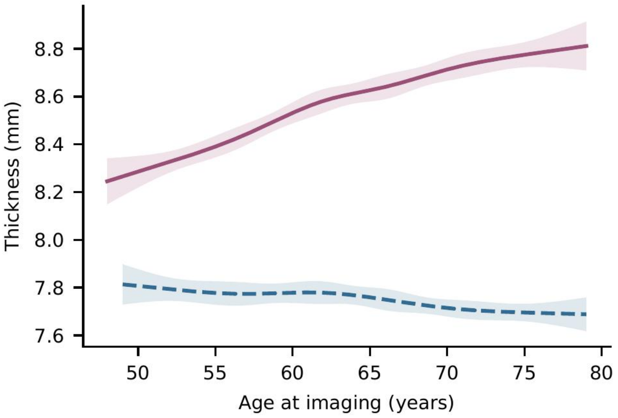


| **Effect** | Linear / main | | Nonlinear |
|---|---|---|---|
| | $\beta$ | $P$ | $P$ |
| Age | 0.0436 | 1.8e-14 | 1.000 |
| Sex | -0.649 | 1.5e-139 | |
| Age × sex | -0.138 | 3.1e-40 | 1.000 |
| Female | 0.112 | 4.9e-45 | 1.000 |
| Male | -0.0253 | 0.007 | 1.000 |

**Occipital**

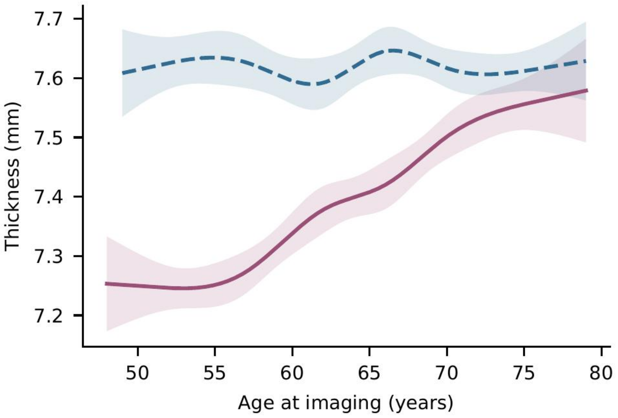


| **Effect** | Linear / main | | Nonlinear |
|---|---|---|---|
| | $\beta$ | $P$ | $P$ |
| Age | 0.0458 | 1.3e-16 | 1.000 |
| Sex | 0.195 | 5.8e-14 | |
| Age × sex | -0.0915 | 1.3e-18 | 1.000 |
| Female | 0.0916 | 2.1e-34 | 1.000 |
| Male | 2.73e-05 | 1.000 | 1.000 |

**Left parietal**

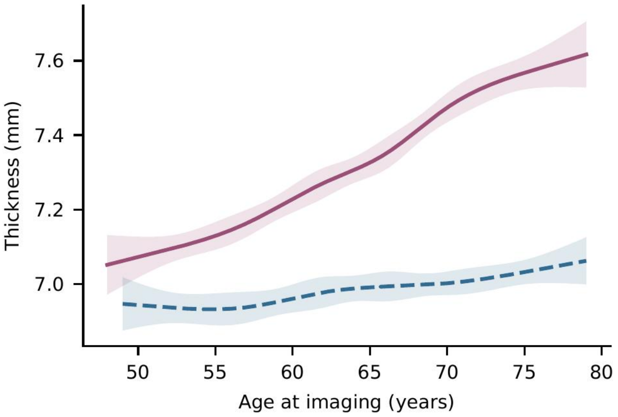


| **Effect** | Linear / main | | Nonlinear |
|---|---|---|---|
| | $\beta$ | $P$ | $P$ |
| Age | 0.0869 | 2.4e-55 | 1.000 |
| Sex | -0.299 | 6.0e-29 | |
| Age × sex | -0.115 | 2.2e-27 | 1.000 |
| Female | 0.144 | 6.8e-75 | 1.000 |
| Male | 0.0294 | 0.001 | 1.000 |

**Right parietal**

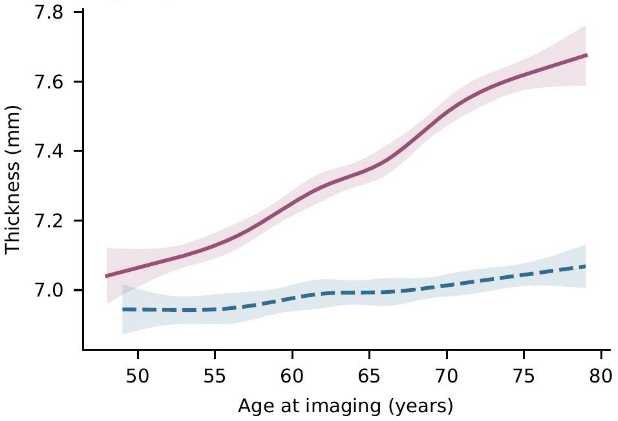


| **Effect** | Linear / main | | Nonlinear |
|---|---|---|---|
| | $\beta$ | $P$ | $P$ |
| Age | 0.0952 | 1.1e-66 | 1.000 |
| Sex | -0.317 | 1.9e-32 | |
| Age × sex | -0.131 | 2.0e-35 | 1.000 |
| Female | 0.161 | 1.4e-93 | 1.000 |
| Male | 0.0298 | 9.4e-4 | 1.000 |

**Supplementary Fig. S1. Age and sex associations with thickness.**
Purple solid and blue dashed curves show female and male adjusted estimates; shading indicates pointwise 95% confidence intervals. Insets report standardized linear or sex coefficients and nonlinear Wald tests. $P$ values are Bonferroni-adjusted across 24 traits separately for each effect.

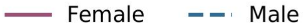


**Frontal**

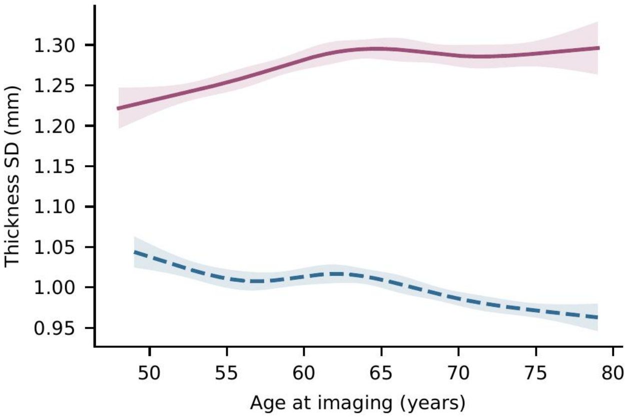


| **Effect** | Linear / main | | Nonlinear |
|---|---|---|---|
| | $\beta$ | $P$ | $P$ |
| Age | -0.00231 | 1.000 | 0.002 |
| Sex | -0.798 | 7.2e-216 | |
| Age × sex | -0.0933 | 7.9e-19 | 1.000 |
| Female | 0.0443 | 2.8e-6 | 0.043 |
| Male | -0.0489 | 4.3e-14 | 0.599 |

**Occipital**

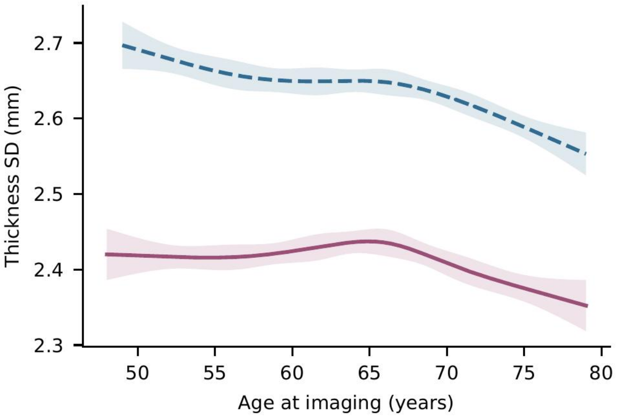


| **Effect** | Linear / main | | Nonlinear |
|---|---|---|---|
| | $\beta$ | $P$ | $P$ |
| Age | -0.0392 | 2.4e-12 | 7.9e-5 |
| Sex | 0.428 | 1.3e-64 | |
| Age × sex | -0.0311 | 0.043 | 1.000 |
| Female | -0.0237 | 0.030 | 0.003 |
| Male | -0.0548 | 4.6e-13 | 0.418 |

**Left parietal**

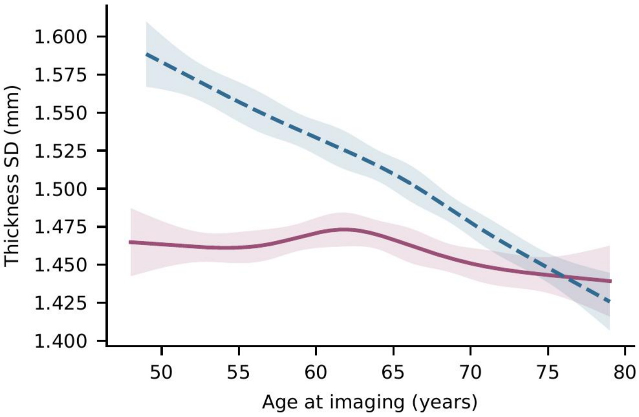


| **Effect** | Linear / main | | Nonlinear |
|---|---|---|---|
| | $\beta$ | $P$ | $P$ |
| Age | -0.0763 | 1.1e-42 | 1.000 |
| Sex | 0.136 | 3.3e-6 | |
| Age × sex | -0.109 | 2.2e-24 | 1.000 |
| Female | -0.0218 | 0.078 | 1.000 |
| Male | -0.131 | 1.5e-63 | 1.000 |

**Right parietal**

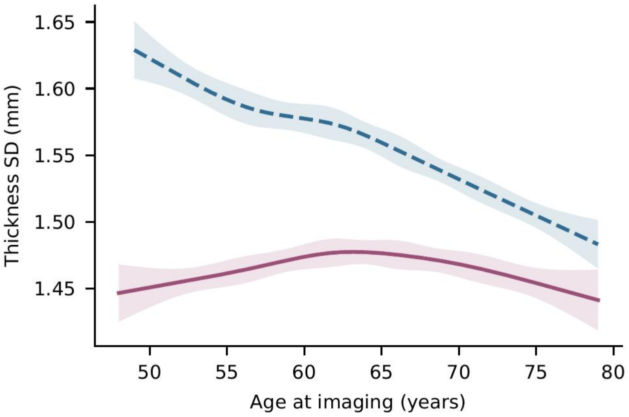


| **Effect** | Linear / main | | Nonlinear |
|---|---|---|---|
| | $\beta$ | $P$ | $P$ |
| Age | -0.0563 | 1.1e-23 | 0.037 |
| Sex | 0.269 | 1.2e-24 | |
| Age × sex | -0.111 | 1.4e-25 | 1.000 |
| Female | -0.000718 | 1.000 | 0.017 |
| Male | -0.112 | 7.3e-47 | 1.000 |

**Supplementary Fig. S2. Age and sex associations with thickness SD.**
Purple solid and blue dashed curves show female and male adjusted estimates; shading indicates pointwise 95% confidence intervals. Insets report standardized linear or sex coefficients and nonlinear Wald tests. $P$ values are Bonferroni-adjusted across 24 traits separately for each effect.

Female — Male

**Frontal**

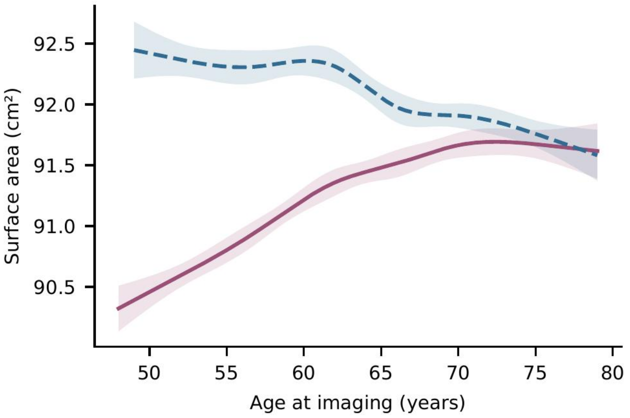


| **Effect** | Linear / main | | Nonlinear |
|---|---|---|---|
| | $\beta$ | $P$ | $P$ |
| Age | 0.0112 | 0.003 | 1.1e-4 |
| Sex | 0.0932 | 2.7e-10 | |
| Age × sex | -0.0961 | 1.9e-67 | 0.583 |
| Female | 0.0592 | 2.4e-56 | 6.9e-6 |
| Male | -0.0369 | 1.5e-16 | 1.000 |

**Occipital**

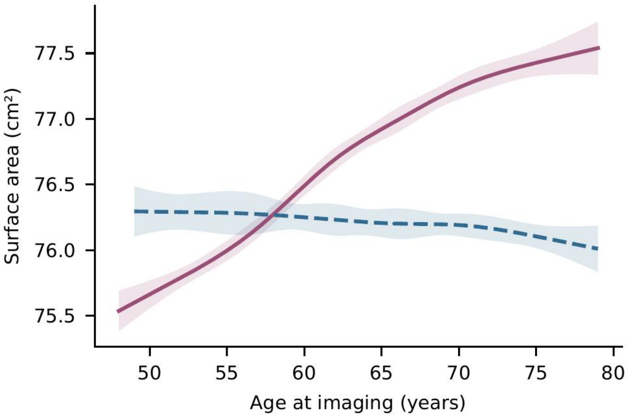


| **Effect** | Linear / main | | Nonlinear |
|---|---|---|---|
| | $\beta$ | $P$ | $P$ |
| Age | 0.0511 | 1.3e-57 | 0.154 |
| Sex | -0.146 | 2.7e-20 | |
| Age × sex | -0.127 | 5.2e-77 | 1.000 |
| Female | 0.115 | 4.9e-186 | 4.3e-4 |
| Male | -0.0125 | 0.418 | 1.000 |

**Left parietal**

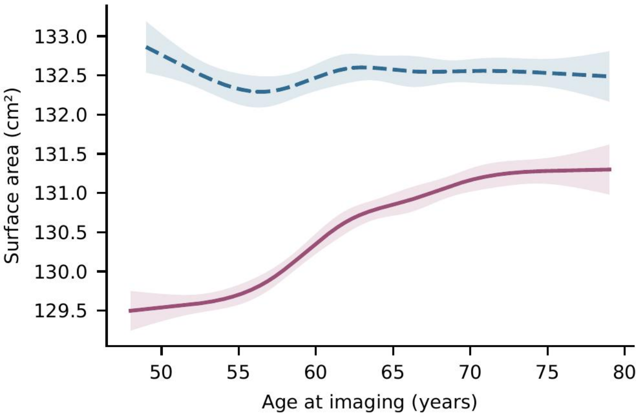


| **Effect** | Linear / main | | Nonlinear |
|---|---|---|---|
| | $\beta$ | $P$ | $P$ |
| Age | 0.0327 | 2.4e-31 | 6.7e-4 |
| Sex | 0.186 | 1.2e-41 | |
| Age × sex | -0.0629 | 2.7e-31 | 1.000 |
| Female | 0.0641 | 2.2e-80 | 9.1e-5 |
| Male | 0.00121 | 1.000 | 1.000 |

**Right parietal**

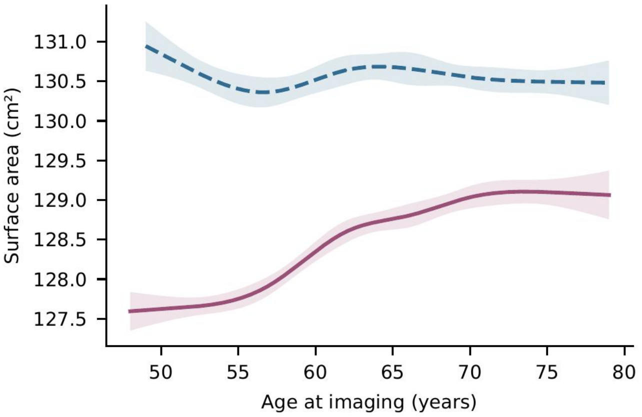


| **Effect** | Linear / main | | Nonlinear |
|---|---|---|---|
| | $\beta$ | $P$ | $P$ |
| Age | 0.0267 | 2.2e-22 | 1.3e-4 |
| Sex | 0.213 | 8.8e-52 | |
| Age × sex | -0.0584 | 1.8e-30 | 1.000 |
| Female | 0.0559 | 1.8e-63 | 8.1e-5 |
| Male | -0.00249 | 1.000 | 0.862 |

**Supplementary Fig. S3. Age and sex associations with outer surface area.**
Purple solid and blue dashed curves show female and male adjusted estimates; shading indicates pointwise 95% confidence intervals. Insets report standardized linear or sex coefficients and nonlinear Wald tests. $P$ values are Bonferroni-adjusted across 24 traits separately for each effect.

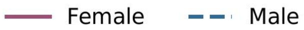


**Frontal**

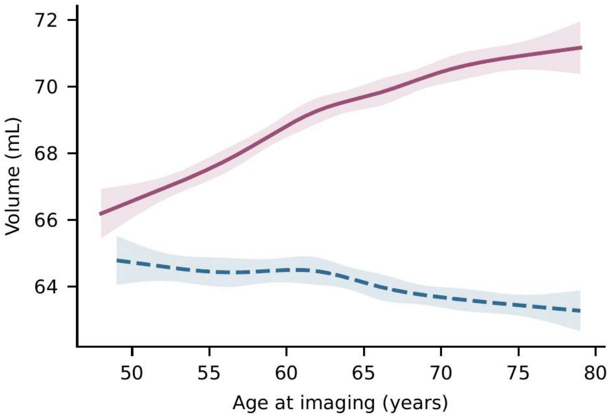


| **Effect** | Linear / main | | Nonlinear |
|---|---|---|---|
| | $\beta$ | $P$ | $P$ |
| Age | 0.0405 | 1.5e-13 | 1.000 |
| Sex | -0.49 | 5.0e-87 | |
| Age × sex | -0.154 | 1.7e-54 | 1.000 |
| Female | 0.117 | 4.0e-60 | 0.899 |
| Male | -0.0366 | 7.9e-6 | 1.000 |

**Occipital**

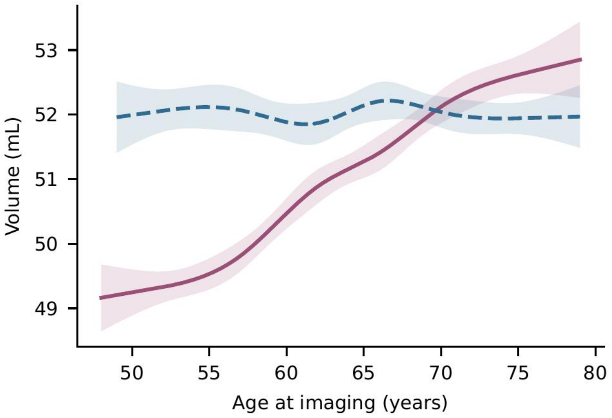


| **Effect** | Linear / main | | Nonlinear |
|---|---|---|---|
| | $\beta$ | $P$ | $P$ |
| Age | 0.0615 | 1.2e-36 | 1.000 |
| Sex | 0.0952 | 4.4e-4 | |
| Age × sex | -0.125 | 1.9e-41 | 1.000 |
| Female | 0.124 | 5.6e-87 | 1.000 |
| Male | -0.00077 | 1.000 | 1.000 |

**Left parietal**

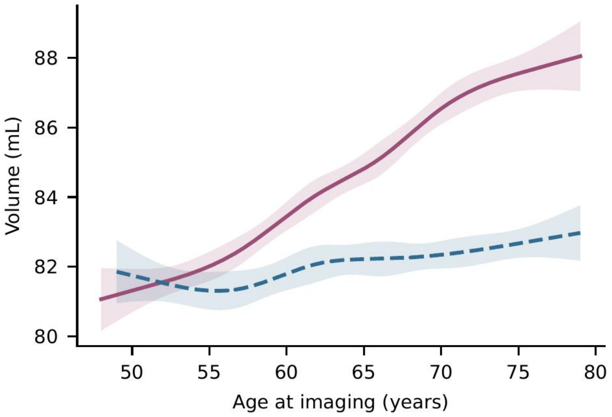


| **Effect** | Linear / main | | Nonlinear |
|---|---|---|---|
| | $\beta$ | $P$ | $P$ |
| Age | 0.0842 | 2.5e-62 | 1.000 |
| Sex | -0.178 | 2.4e-12 | |
| Age × sex | -0.113 | 1.4e-31 | 1.000 |
| Female | 0.141 | 1.9e-95 | 1.000 |
| Male | 0.0278 | 0.002 | 1.000 |

**Right parietal**

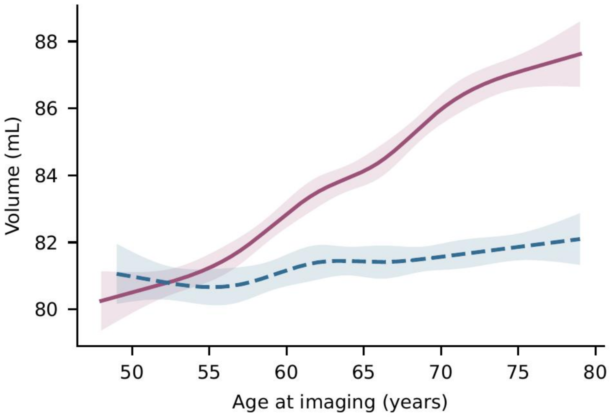


| **Effect** | Linear / main | | Nonlinear |
|---|---|---|---|
| | $\beta$ | $P$ | $P$ |
| Age | 0.0872 | 1.1e-66 | 1.000 |
| Sex | -0.188 | 1.1e-13 | |
| Age × sex | -0.125 | 2.2e-38 | 1.000 |
| Female | 0.149 | 7.6e-108 | 1.000 |
| Male | 0.0249 | 0.009 | 1.000 |

**Supplementary Fig. S4. Age and sex associations with bone volume.**
Purple solid and blue dashed curves show female and male adjusted estimates; shading indicates pointwise 95% confidence intervals. Insets report standardized linear or sex coefficients and nonlinear Wald tests. $P$ values are Bonferroni-adjusted across 24 traits separately for each effect.

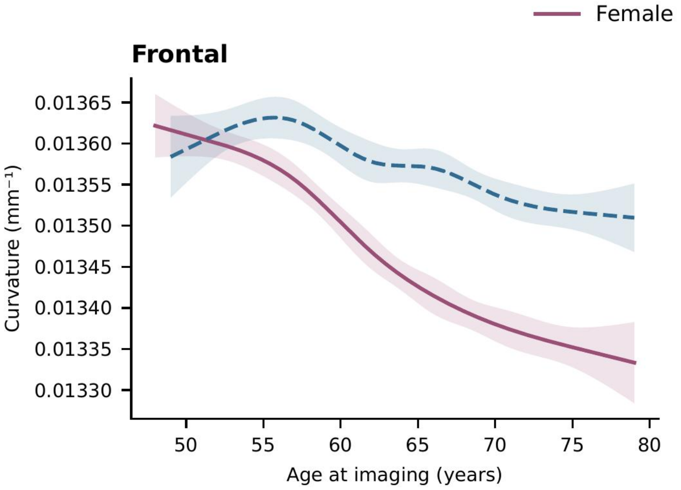


| **Effect** | Linear / main | | Nonlinear |
| --- | --- | --- | --- |
| | $\beta$ | $P$ | $P$ |
| Age | -0.0879 | 9.2e-64 | 0.107 |
| Sex | 0.213 | 2.5e-18 | |
| Age × sex | 0.077 | 1.1e-13 | 1.000 |
| Female | -0.126 | 2.3e-77 | 0.179 |
| Male | -0.0494 | 1.0e-9 | 1.000 |

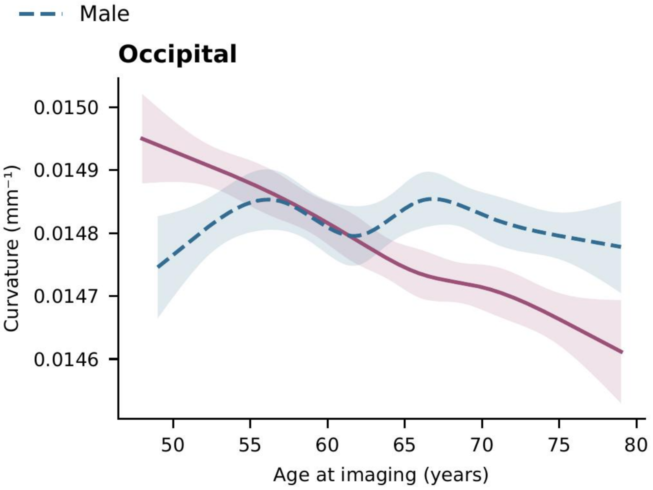


| **Effect** | Linear / main | | Nonlinear |
| --- | --- | --- | --- |
| | $\beta$ | $P$ | $P$ |
| Age | -0.0357 | 6.3e-10 | 1.000 |
| Sex | 0.0796 | 0.034 | |
| Age × sex | 0.0717 | 3.8e-11 | 1.000 |
| Female | -0.0716 | 1.8e-23 | 1.000 |
| Male | 0.000118 | 1.000 | 1.000 |

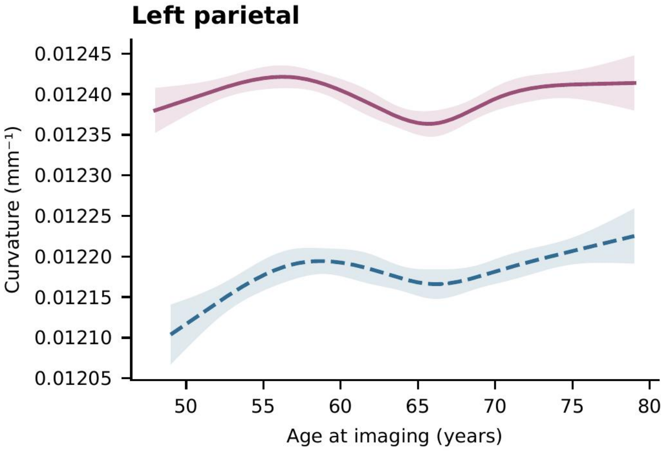


| **Effect** | Linear / main | | Nonlinear |
| --- | --- | --- | --- |
| | $\beta$ | $P$ | $P$ |
| Age | 0.0107 | 0.360 | 1.5e-7 |
| Sex | -0.329 | 2.2e-58 | |
| Age × sex | 0.0299 | 0.008 | 1.000 |
| Female | -0.00421 | 1.000 | 9.9e-6 |
| Male | 0.0256 | 0.002 | 0.021 |

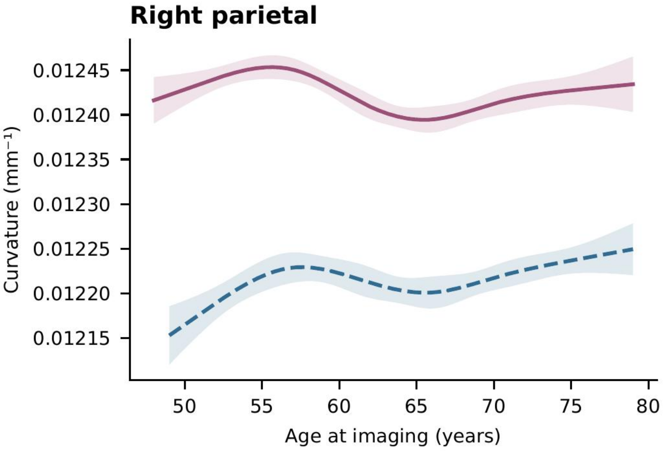


| **Effect** | Linear / main | | Nonlinear |
| --- | --- | --- | --- |
| | $\beta$ | $P$ | $P$ |
| Age | 0.00284 | 1.000 | 1.3e-7 |
| Sex | -0.342 | 5.8e-62 | |
| Age × sex | 0.0341 | 5.4e-4 | 1.000 |
| Female | -0.0142 | 0.217 | 9.6e-6 |
| Male | 0.0199 | 0.038 | 0.040 |

**Supplementary Fig. S5. Age and sex associations with curvature.**
Purple solid and blue dashed curves show female and male adjusted estimates; shading indicates pointwise 95% confidence intervals. Insets report standardized linear or sex coefficients and nonlinear Wald tests. $P$ values are Bonferroni-adjusted across 24 traits separately for each effect.

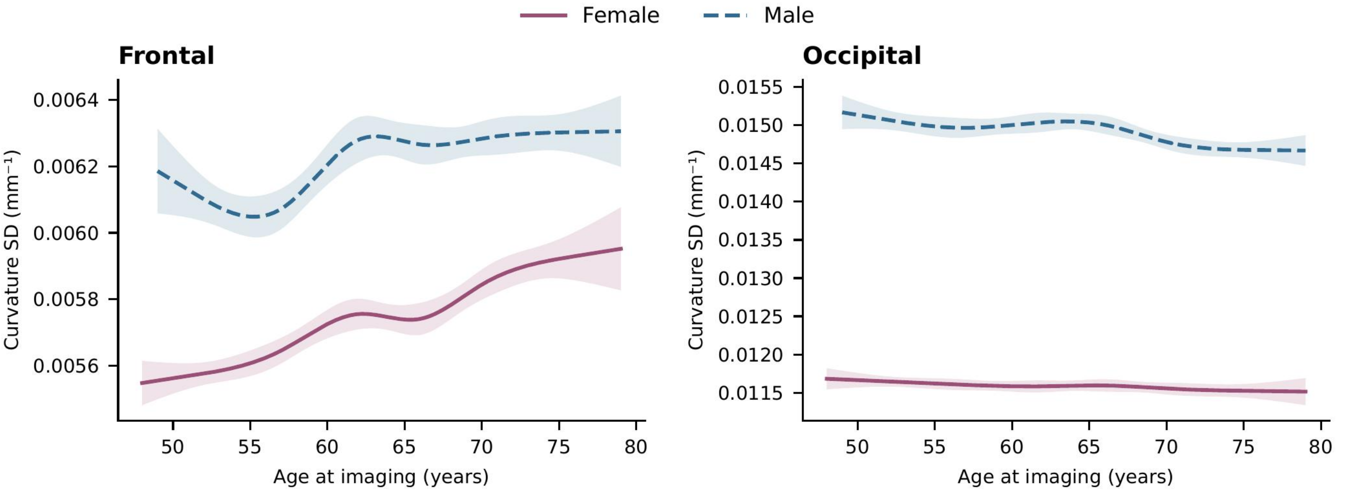


**Frontal**

| **Effect** | Linear / main | | Nonlinear |
|---|---|---|---|
| | $\beta$ | $P$ | $P$ |
| Age | 0.0598 | 7.4e-25 | 0.103 |
| Sex | 0.354 | 2.1e-42 | |
| Age × sex | -0.025 | 0.470 | 0.765 |
| Female | 0.0723 | 4.3e-26 | 1.000 |
| Male | 0.0473 | 1.6e-6 | 0.106 |

**Occipital**

| **Effect** | Linear / main | | Nonlinear |
|---|---|---|---|
| | $\beta$ | $P$ | $P$ |
| Age | -0.0241 | 4.3e-6 | 1.000 |
| Sex | 1.04 | 6.9e-493 | |
| Age × sex | -0.0264 | 0.063 | 1.000 |
| Female | -0.0109 | 0.696 | 1.000 |
| Male | -0.0373 | 1.5e-5 | 1.000 |

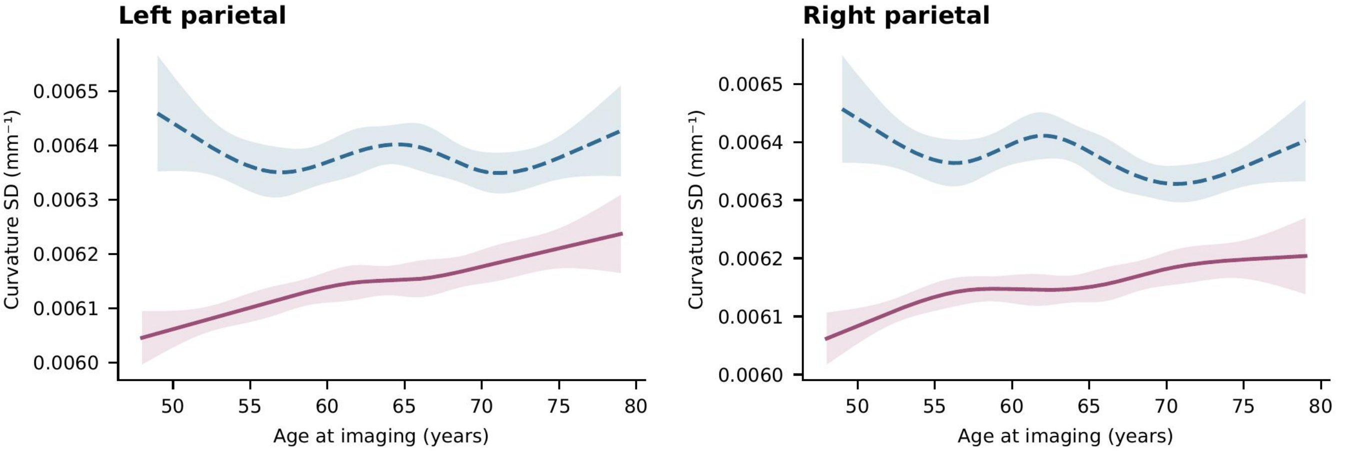


**Left parietal**

| **Effect** | Linear / main | | Nonlinear |
|---|---|---|---|
| | $\beta$ | $P$ | $P$ |
| Age | 0.0168 | 0.085 | 1.000 |
| Sex | 0.235 | 1.9e-18 | |
| Age × sex | -0.0452 | 9.4e-4 | 1.000 |
| Female | 0.0394 | 7.3e-9 | 1.000 |
| Male | -0.00576 | 1.000 | 1.000 |

**Right parietal**

| **Effect** | Linear / main | | Nonlinear |
|---|---|---|---|
| | $\beta$ | $P$ | $P$ |
| Age | 0.00522 | 1.000 | 1.000 |
| Sex | 0.249 | 2.5e-20 | |
| Age × sex | -0.0518 | 4.9e-5 | 0.893 |
| Female | 0.0311 | 3.3e-5 | 1.000 |
| Male | -0.0207 | 0.605 | 0.822 |

**Supplementary Fig. S6. Age and sex associations with curvature SD.**
Purple solid and blue dashed curves show female and male adjusted estimates; shading indicates pointwise 95% confidence intervals. Insets report standardized linear or sex coefficients and nonlinear Wald tests. $P$ values are Bonferroni-adjusted across 24 traits separately for each effect.

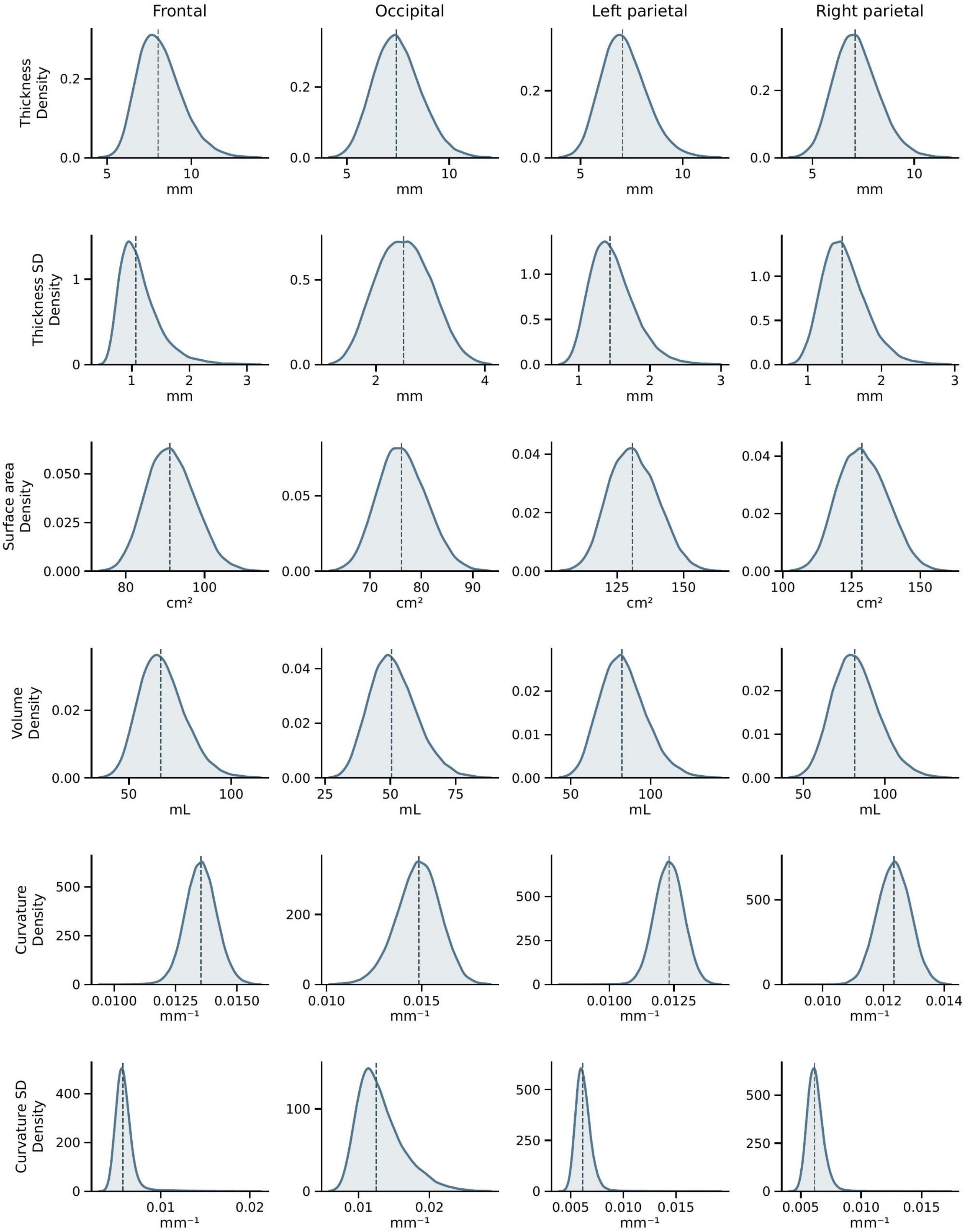


**Supplementary Fig. S7. Distributions of 24 calvarial traits.**
Curves show Gaussian kernel density estimates. Dashed lines mark medians. Columns denote calvarial regions and rows denote measurements. All observations were used to estimate density; the central 99.8% range is displayed.

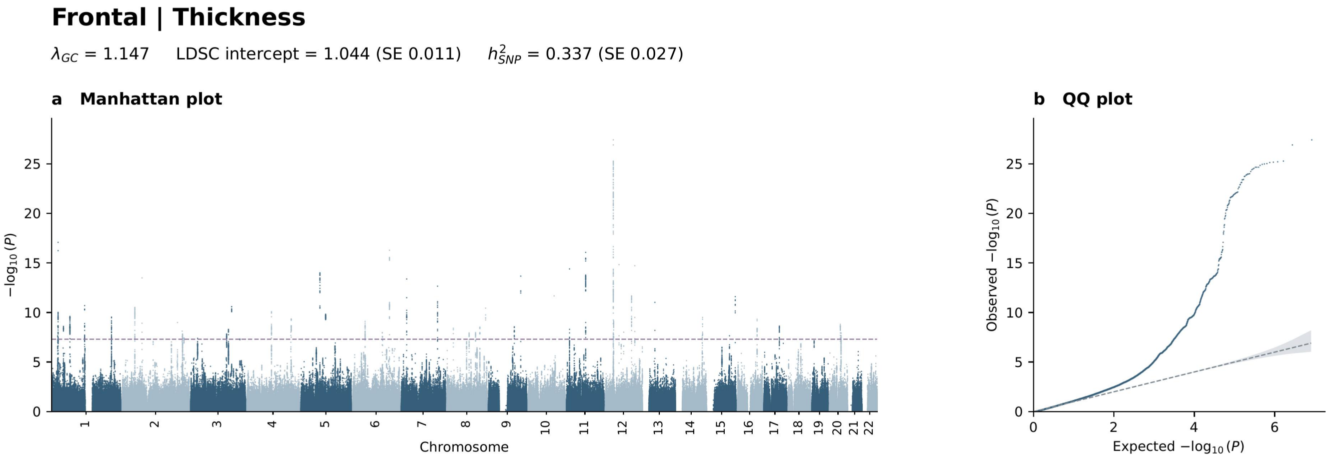


**Supplementary Fig. S8. GWAS of frontal thickness.**
Manhattan and quantile–quantile plots. Alternating blue shades distinguish chromosomes; the dashed horizontal line marks $P = 5 \times 10^{-8}$ . The QQ band shows the null 95% interval. Genomic inflation, LDSC intercept and SNP heritability are reported with their available standard errors.

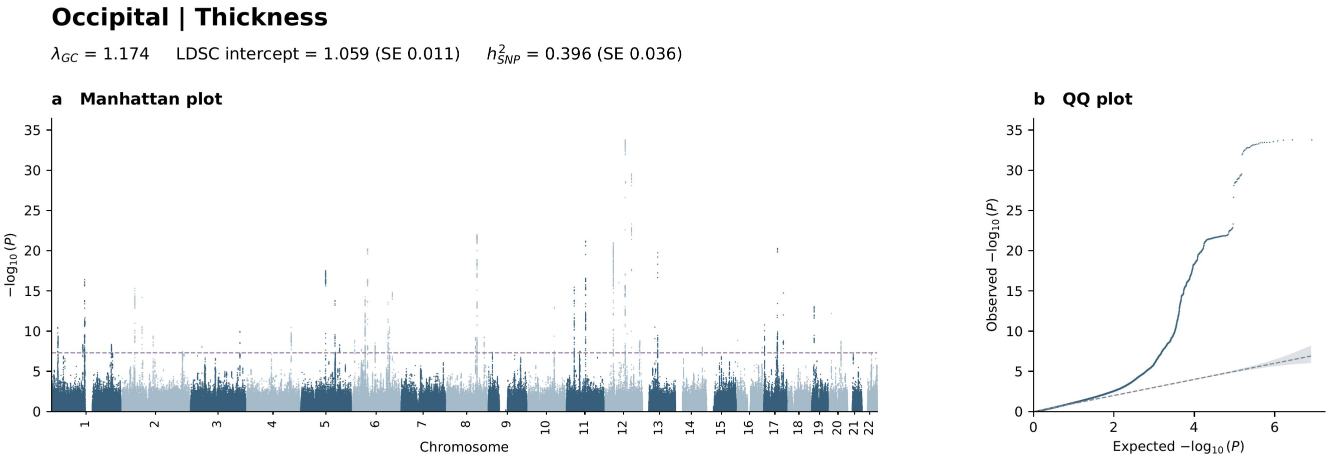



**Supplementary Fig. S9. GWAS of occipital thickness.**
Manhattan and quantile–quantile plots. Alternating blue shades distinguish chromosomes; the dashed horizontal line marks $P = 5 \times 10^{-8}$ . The QQ band shows the null 95% interval. Genomic inflation, LDSC intercept and SNP heritability are reported with their available standard errors.

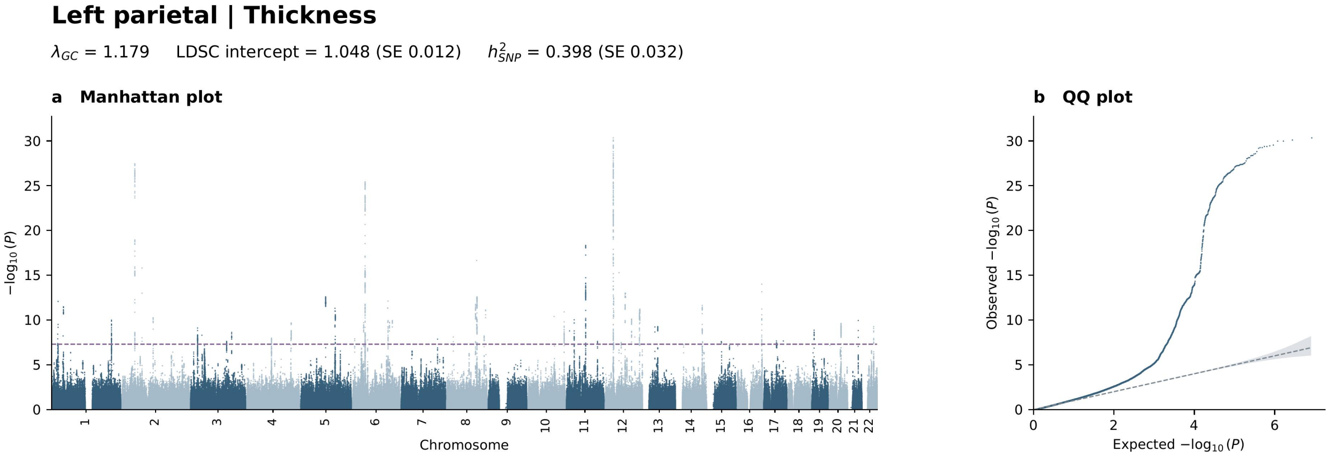


**Supplementary Fig. S10. GWAS of left parietal thickness.**
Manhattan and quantile–quantile plots. Alternating blue shades distinguish chromosomes; the dashed horizontal line marks $P = 5 \times 10^{-8}$. The QQ band shows the null 95% interval. Genomic inflation, LDSC intercept and SNP heritability are reported with their available standard errors.

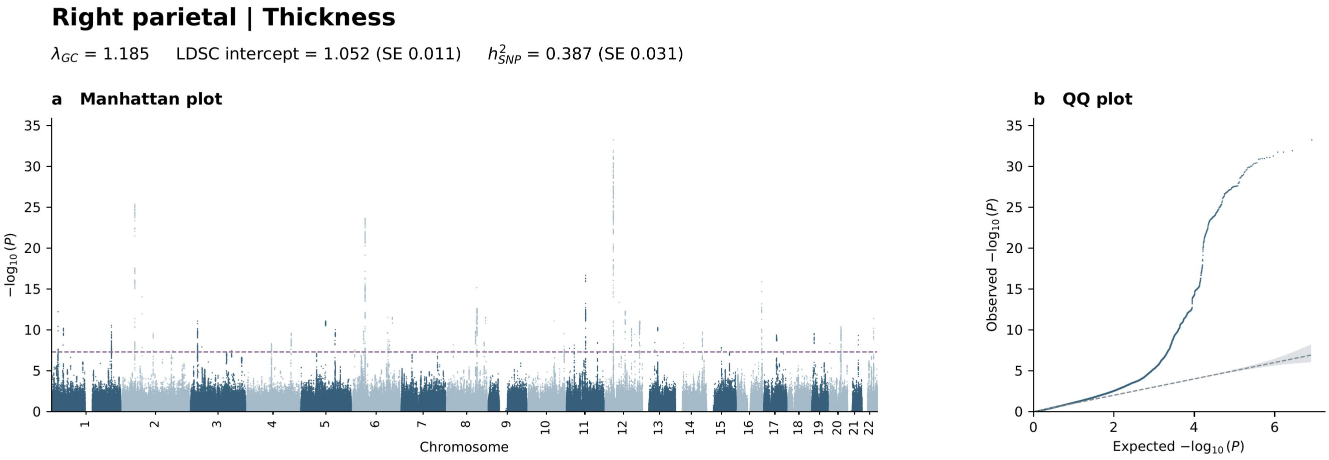


**Supplementary Fig. S11. GWAS of right parietal thickness.**
Manhattan and quantile–quantile plots. Alternating blue shades distinguish chromosomes; the dashed horizontal line marks $P = 5 \times 10^{-8}$ . The QQ band shows the null 95% interval. Genomic inflation, LDSC intercept and SNP heritability are reported with their available standard errors.

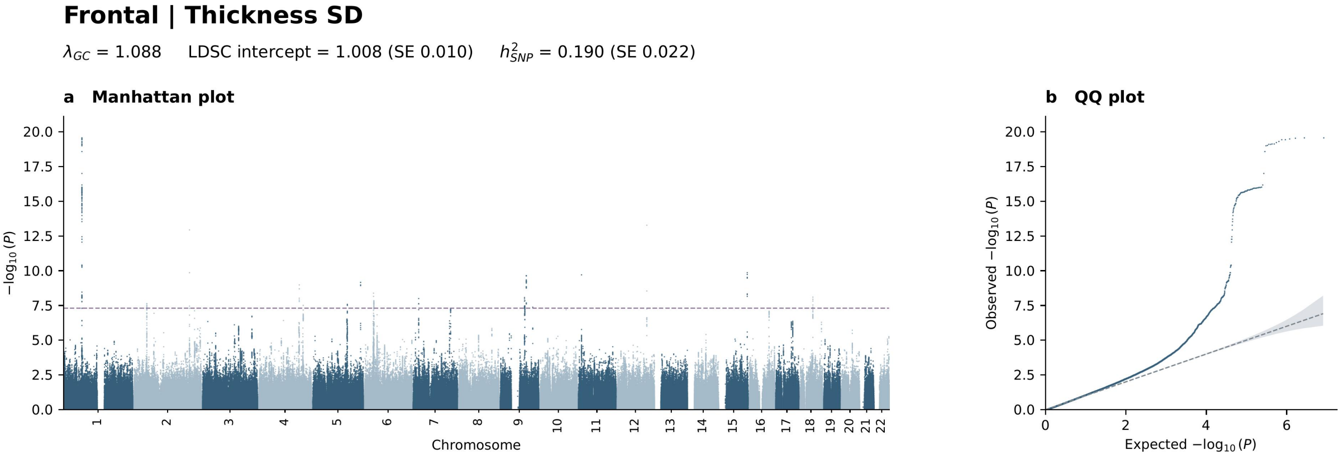


**Supplementary Fig. S12. GWAS of frontal thickness SD.**
Manhattan and quantile–quantile plots. Alternating blue shades distinguish chromosomes; the dashed horizontal line marks $P = 5 \times 10^{-8}$ . The QQ band shows the null 95% interval. Genomic inflation, LDSC intercept and SNP heritability are reported with their available standard errors.

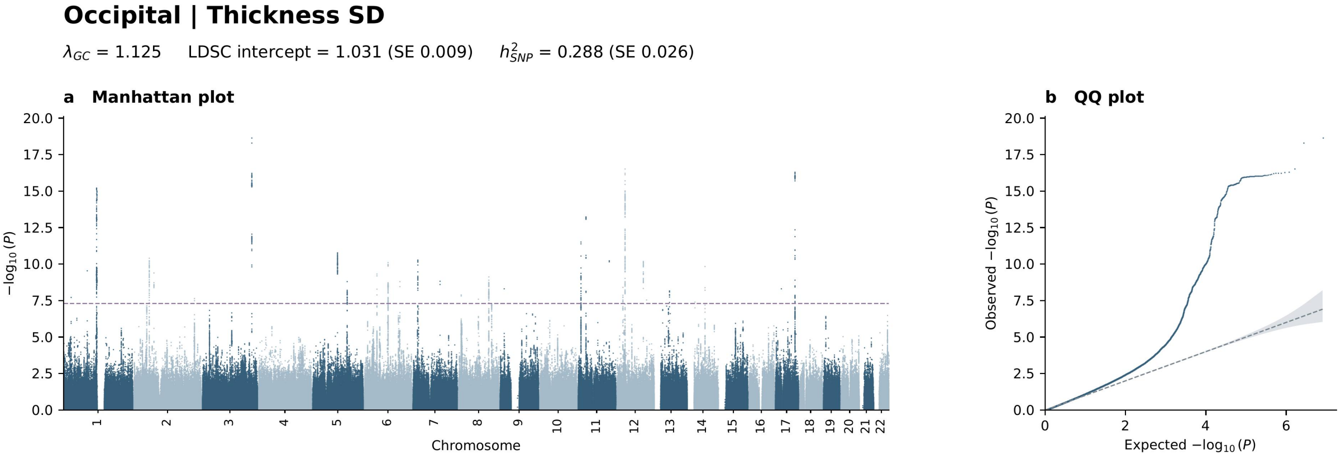


**Supplementary Fig. S13. GWAS of occipital thickness SD.**
Manhattan and quantile–quantile plots. Alternating blue shades distinguish chromosomes; the dashed horizontal line marks $P = 5 \times 10^{-8}$ . The QQ band shows the null 95% interval. Genomic inflation, LDSC intercept and SNP heritability are reported with their available standard errors.

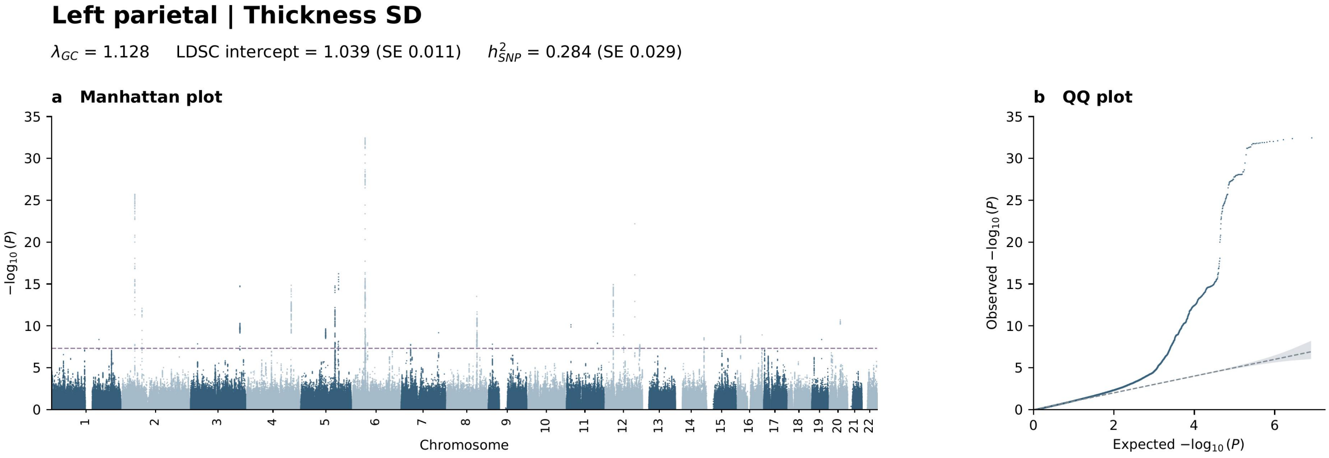


**Supplementary Fig. S14. GWAS of left parietal thickness SD.**
Manhattan and quantile–quantile plots. Alternating blue shades distinguish chromosomes; the dashed horizontal line marks $P = 5 \times 10^{-8}$ . The QQ band shows the null 95% interval. Genomic inflation, LDSC intercept and SNP heritability are reported with their available standard errors.

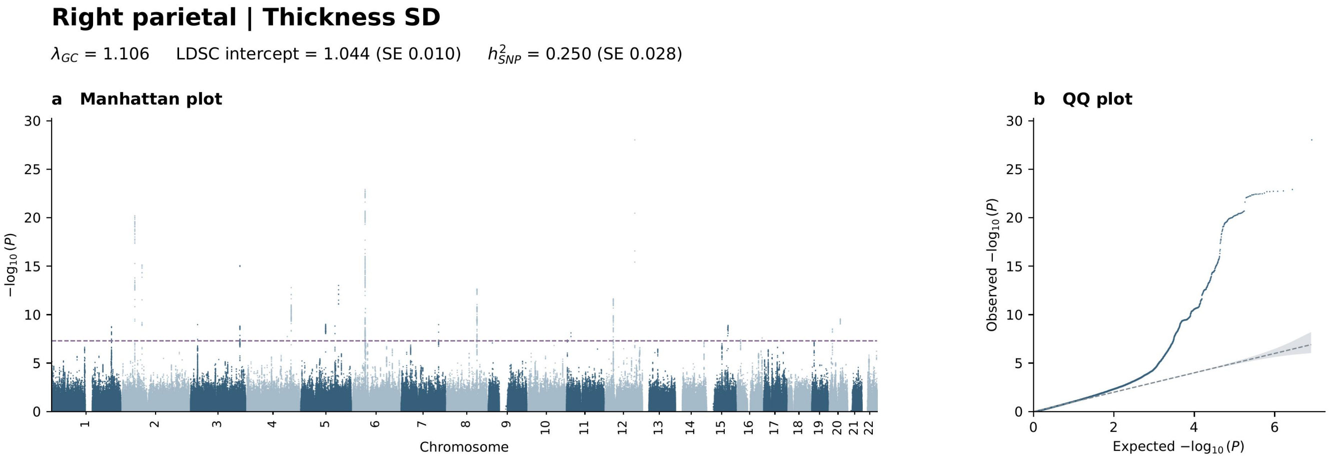



**Supplementary Fig. S15. GWAS of right parietal thickness SD.**
Manhattan and quantile–quantile plots. Alternating blue shades distinguish chromosomes; the dashed horizontal line marks $P = 5 \times 10^{-8}$ . The QQ band shows the null 95% interval. Genomic inflation, LDSC intercept and SNP heritability are reported with their available standard errors.

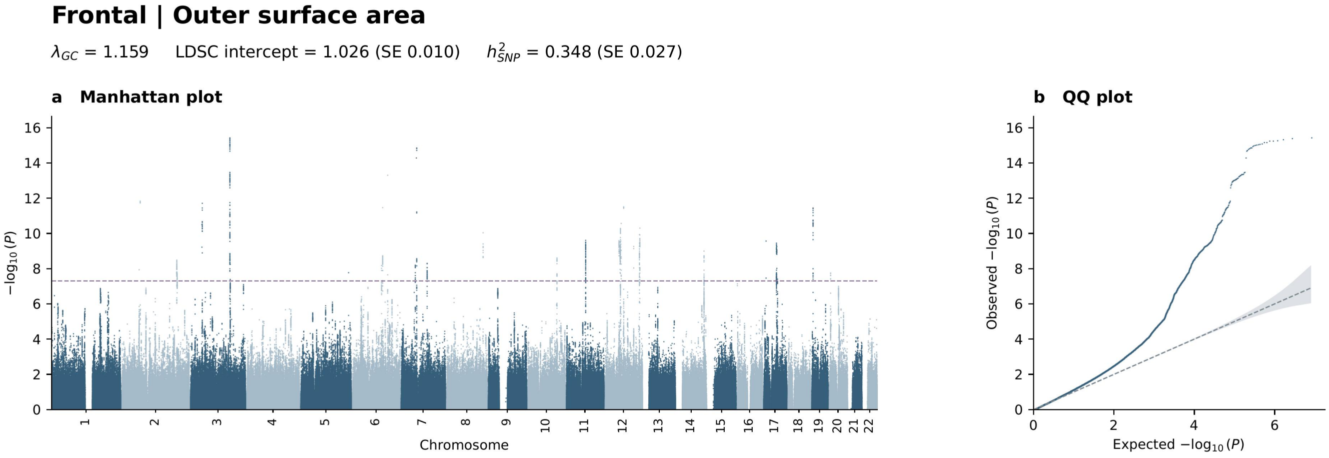


**Supplementary Fig. S16. GWAS of frontal outer surface area.**
Manhattan and quantile–quantile plots. Alternating blue shades distinguish chromosomes; the dashed horizontal line marks $P = 5 \times 10^{-8}$ . The QQ band shows the null 95% interval. Genomic inflation, LDSC intercept and SNP heritability are reported with their available standard errors.

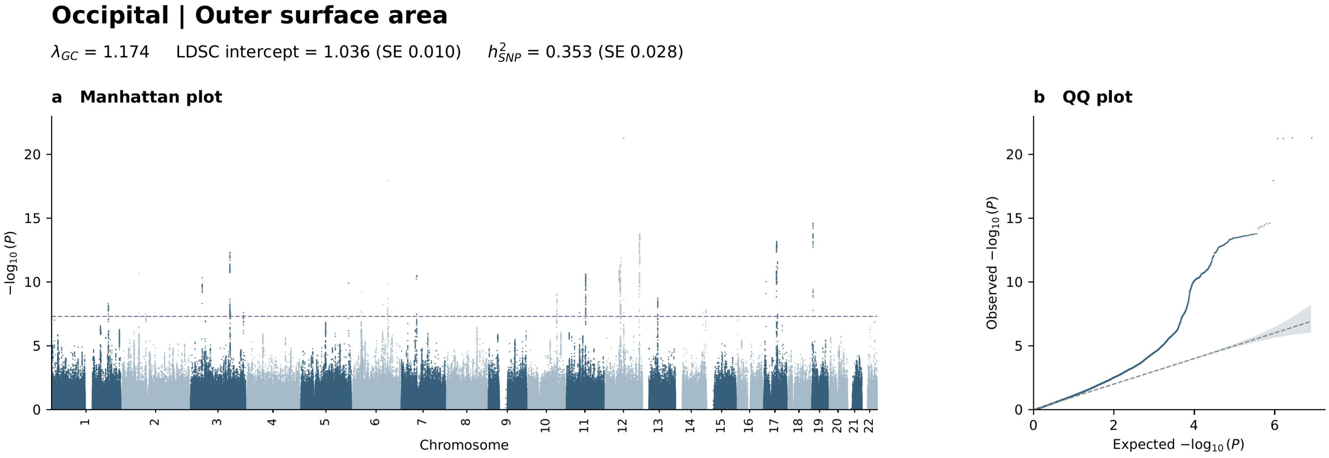


**Supplementary Fig. S17. GWAS of occipital outer surface area.**
Manhattan and quantile–quantile plots. Alternating blue shades distinguish chromosomes; the dashed horizontal line marks $P = 5 \times 10^{-8}$ . The QQ band shows the null 95% interval. Genomic inflation, LDSC intercept and SNP heritability are reported with their available standard errors.

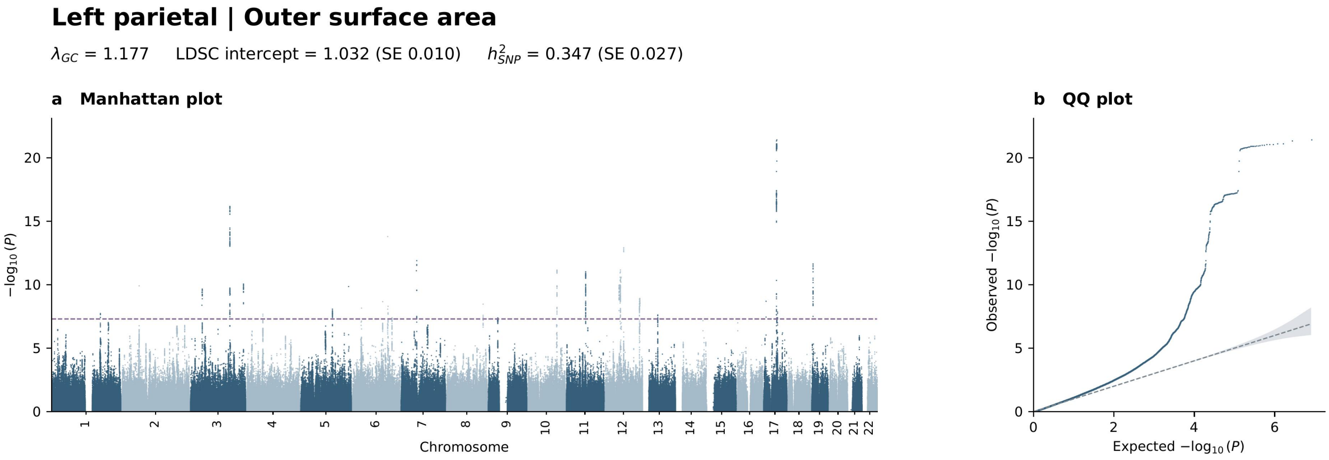


**Supplementary Fig. S18. GWAS of left parietal outer surface area.**
Manhattan and quantile–quantile plots. Alternating blue shades distinguish chromosomes; the dashed horizontal line marks $P = 5 \times 10^{-8}$ . The QQ band shows the null 95% interval. Genomic inflation, LDSC intercept and SNP heritability are reported with their available standard errors.

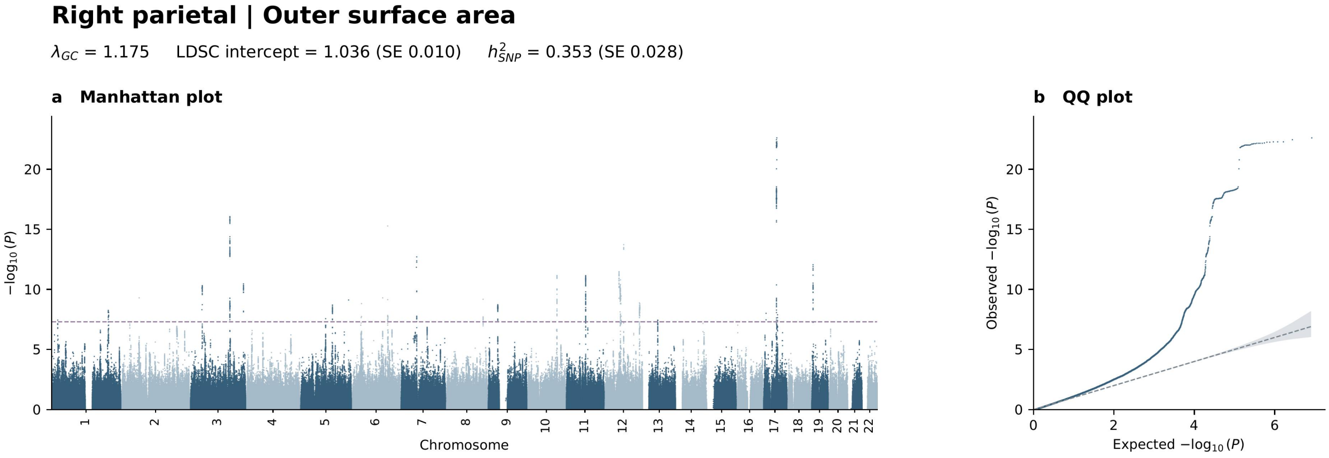


**Supplementary Fig. S19. GWAS of right parietal outer surface area.**
Manhattan and quantile–quantile plots. Alternating blue shades distinguish chromosomes; the dashed horizontal line marks $P = 5 \times 10^{-8}$ . The QQ band shows the null 95% interval. Genomic inflation, LDSC intercept and SNP heritability are reported with their available standard errors.

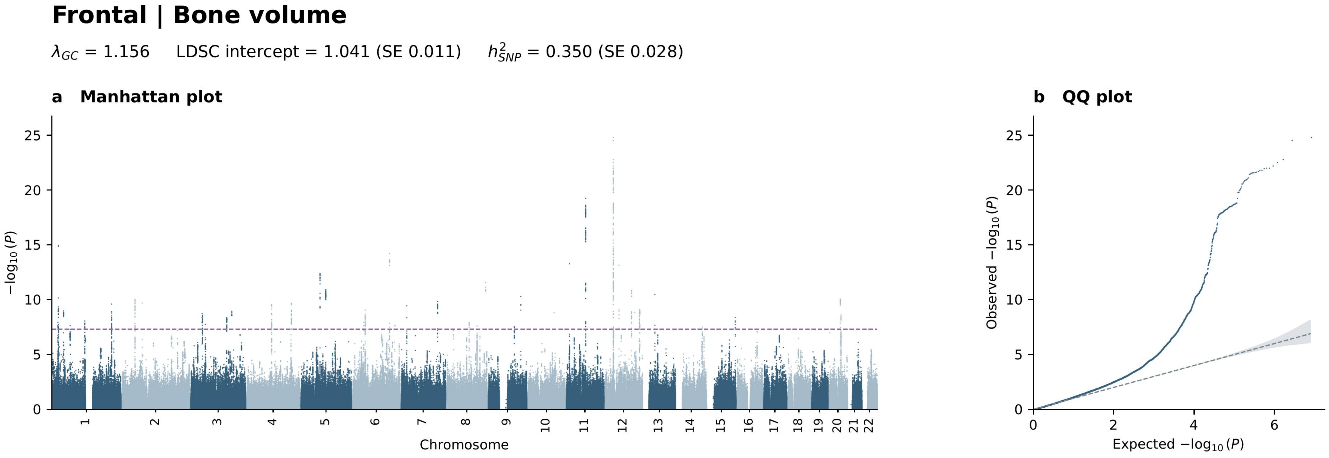


**Supplementary Fig. S20. GWAS of frontal bone volume.**
Manhattan and quantile–quantile plots. Alternating blue shades distinguish chromosomes; the dashed horizontal line marks $P = 5 \times 10^{-8}$. The QQ band shows the null 95% interval. Genomic inflation, LDSC intercept and SNP heritability are reported with their available standard errors.

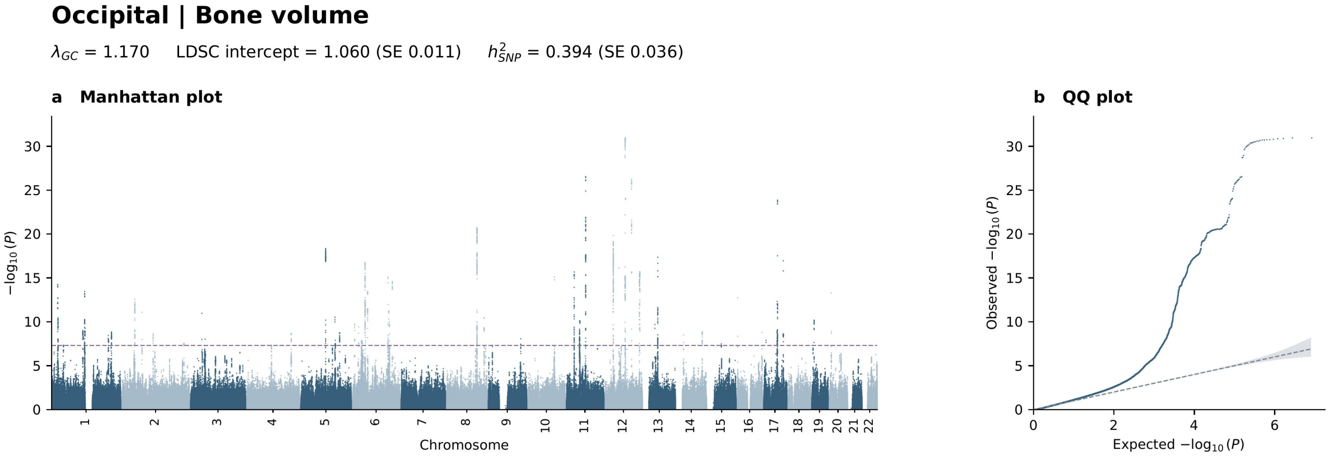


**Supplementary Fig. S21. GWAS of occipital bone volume.**
Manhattan and quantile–quantile plots. Alternating blue shades distinguish chromosomes; the dashed horizontal line marks $P = 5 \times 10^{-8}$. The QQ band shows the null 95% interval. Genomic inflation, LDSC intercept and SNP heritability are reported with their available standard errors.

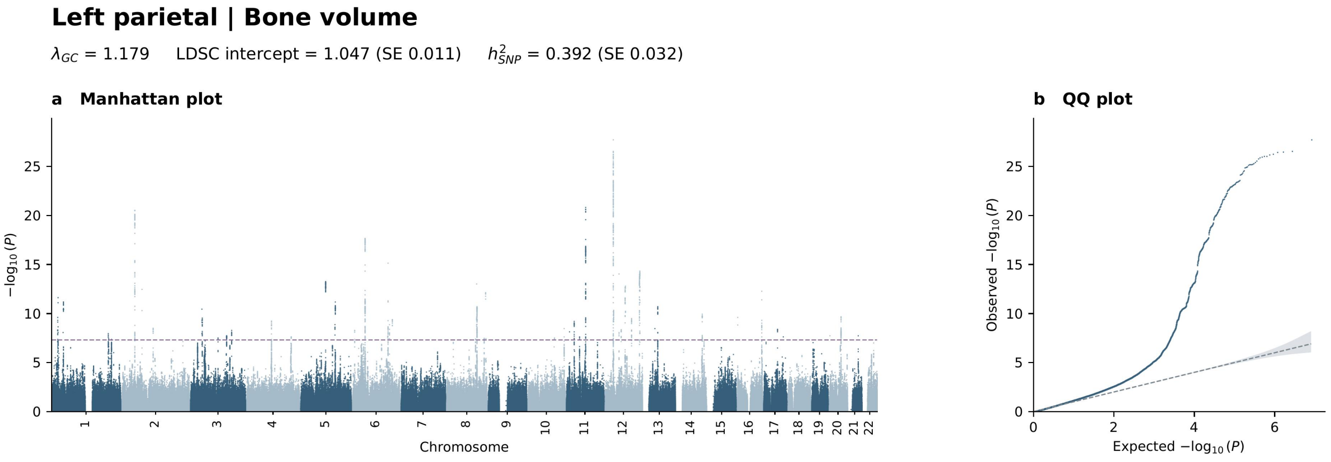


**Supplementary Fig. S22. GWAS of left parietal bone volume.**
Manhattan and quantile–quantile plots. Alternating blue shades distinguish chromosomes; the dashed horizontal line marks $P = 5 \times 10^{-8}$ . The QQ band shows the null 95% interval. Genomic inflation, LDSC intercept and SNP heritability are reported with their available standard errors.

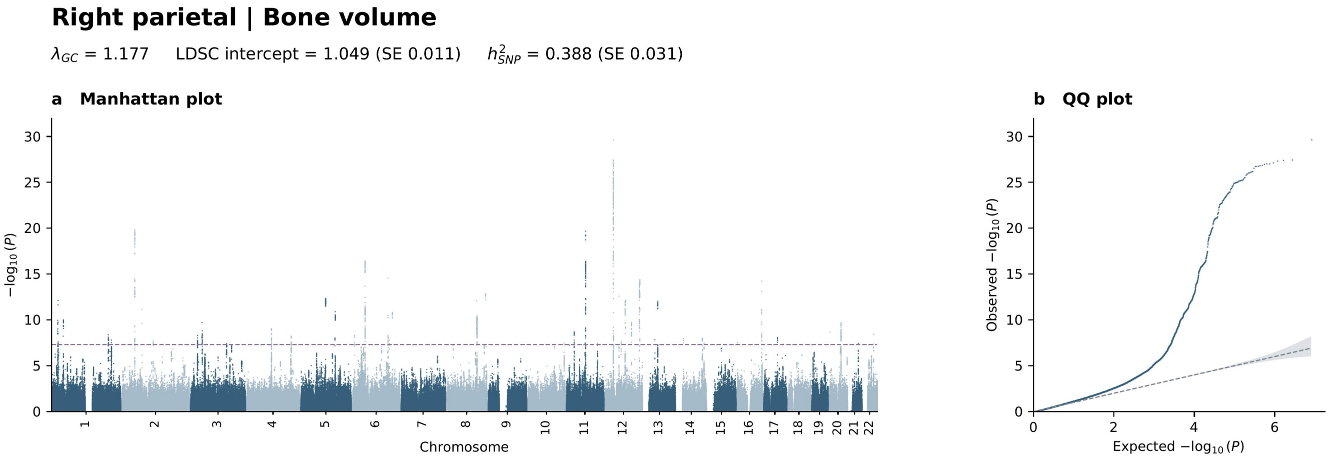


**Supplementary Fig. S23. GWAS of right parietal bone volume.**
Manhattan and quantile–quantile plots. Alternating blue shades distinguish chromosomes; the dashed horizontal line marks $P = 5 \times 10^{-8}$ . The QQ band shows the null 95% interval. Genomic inflation, LDSC intercept and SNP heritability are reported with their available standard errors.

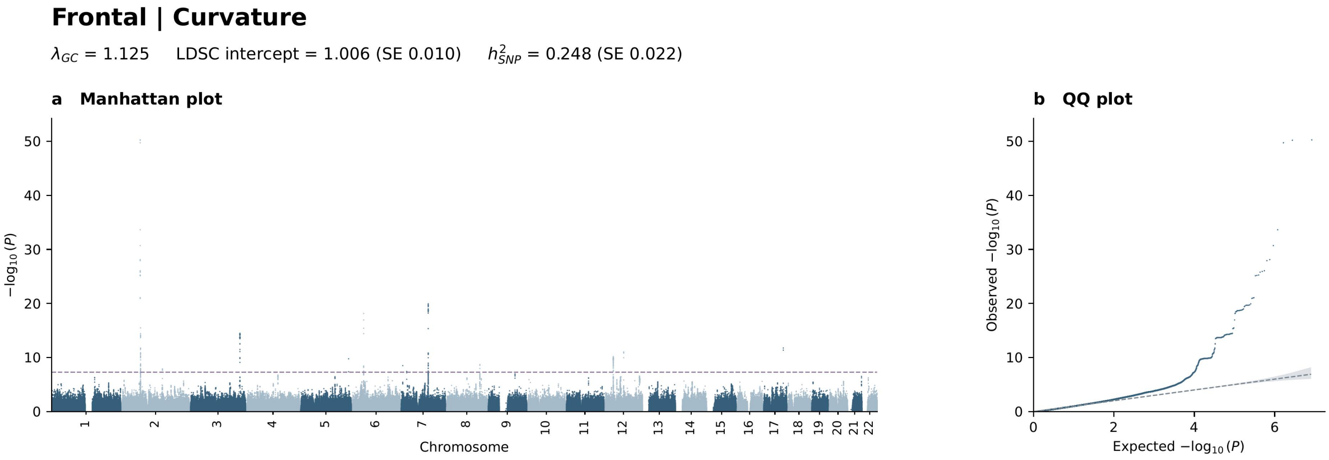


**Supplementary Fig. S24. GWAS of frontal curvature.**
Manhattan and quantile–quantile plots. Alternating blue shades distinguish chromosomes; the dashed horizontal line marks $P = 5 \times 10^{-8}$ . The QQ band shows the null 95% interval. Genomic inflation, LDSC intercept and SNP heritability are reported with their available standard errors.

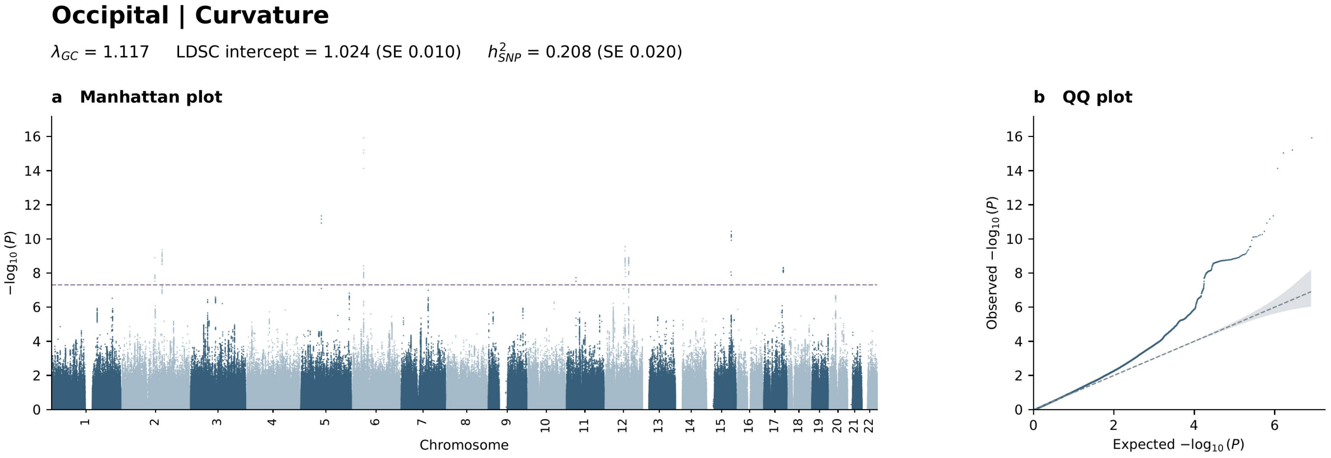


**Supplementary Fig. S25. GWAS of occipital curvature.**
Manhattan and quantile–quantile plots. Alternating blue shades distinguish chromosomes; the dashed horizontal line marks $P = 5 \times 10^{-8}$. The QQ band shows the null 95% interval. Genomic inflation, LDSC intercept and SNP heritability are reported with their available standard errors.

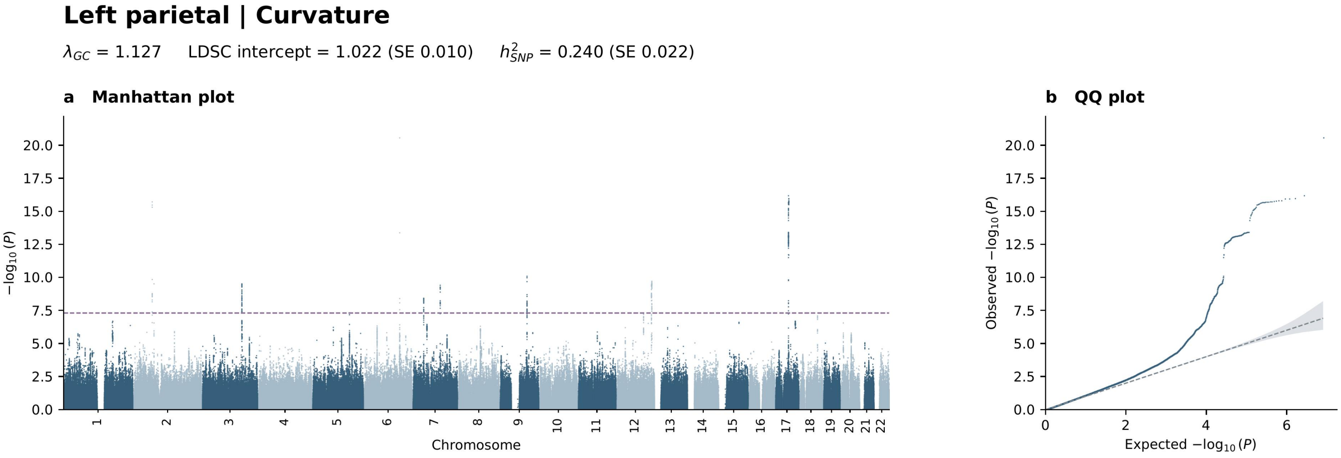


**Supplementary Fig. S26. GWAS of left parietal curvature.**
Manhattan and quantile–quantile plots. Alternating blue shades distinguish chromosomes; the dashed horizontal line marks $P = 5 \times 10^{-8}$ . The QQ band shows the null 95% interval. Genomic inflation, LDSC intercept and SNP heritability are reported with their available standard errors.

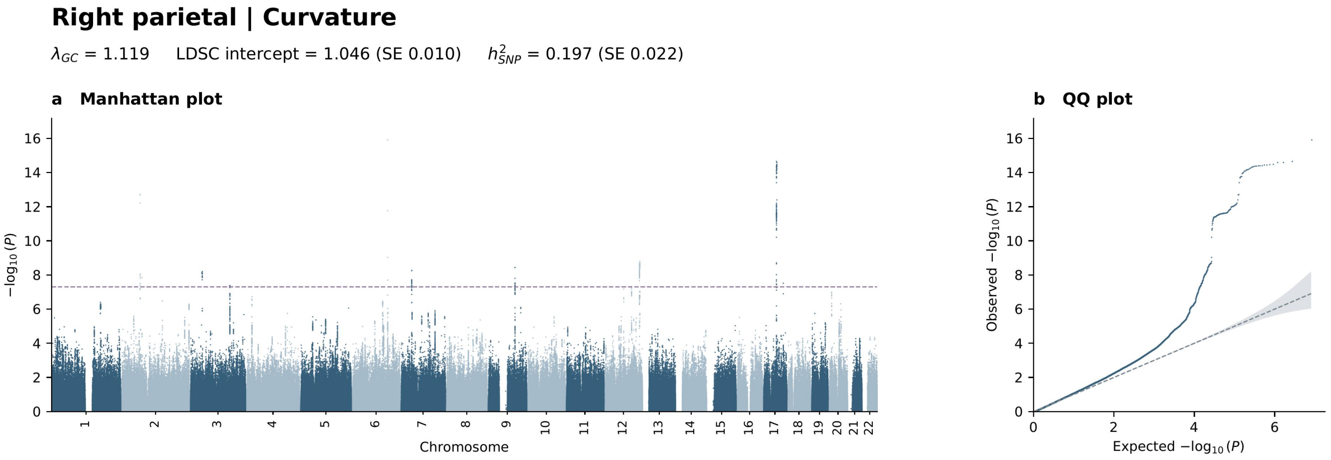


**Supplementary Fig. S27. GWAS of right parietal curvature.**
Manhattan and quantile–quantile plots. Alternating blue shades distinguish chromosomes; the dashed horizontal line marks $P = 5 \times 10^{-8}$ . The QQ band shows the null 95% interval. Genomic inflation, LDSC intercept and SNP heritability are reported with their available standard errors.

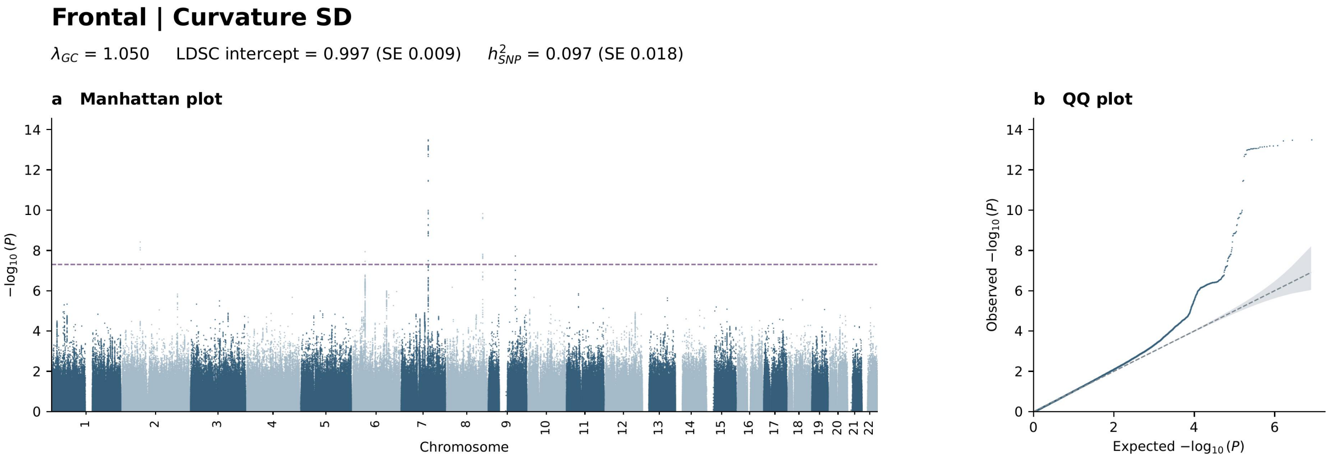


**Supplementary Fig. S28. GWAS of frontal curvature SD.**
Manhattan and quantile–quantile plots. Alternating blue shades distinguish chromosomes; the dashed horizontal line marks $P = 5 \times 10^{-8}$. The QQ band shows the null 95% interval. Genomic inflation, LDSC intercept and SNP heritability are reported with their available standard errors.

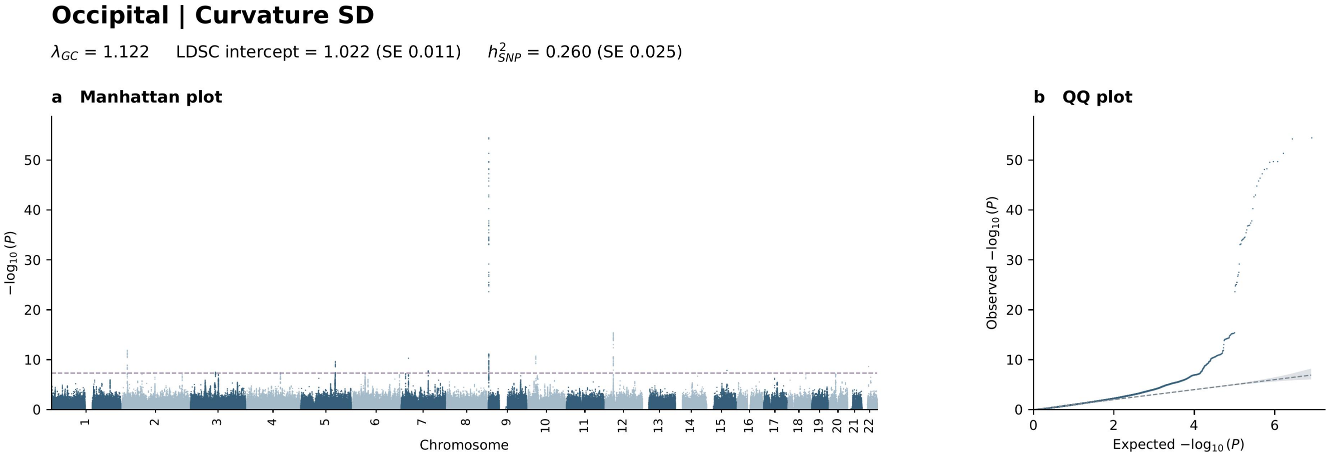


**Supplementary Fig. S29. GWAS of occipital curvature SD.**
Manhattan and quantile–quantile plots. Alternating blue shades distinguish chromosomes; the dashed horizontal line marks $P = 5 \times 10^{-8}$ . The QQ band shows the null 95% interval. Genomic inflation, LDSC intercept and SNP heritability are reported with their available standard errors.

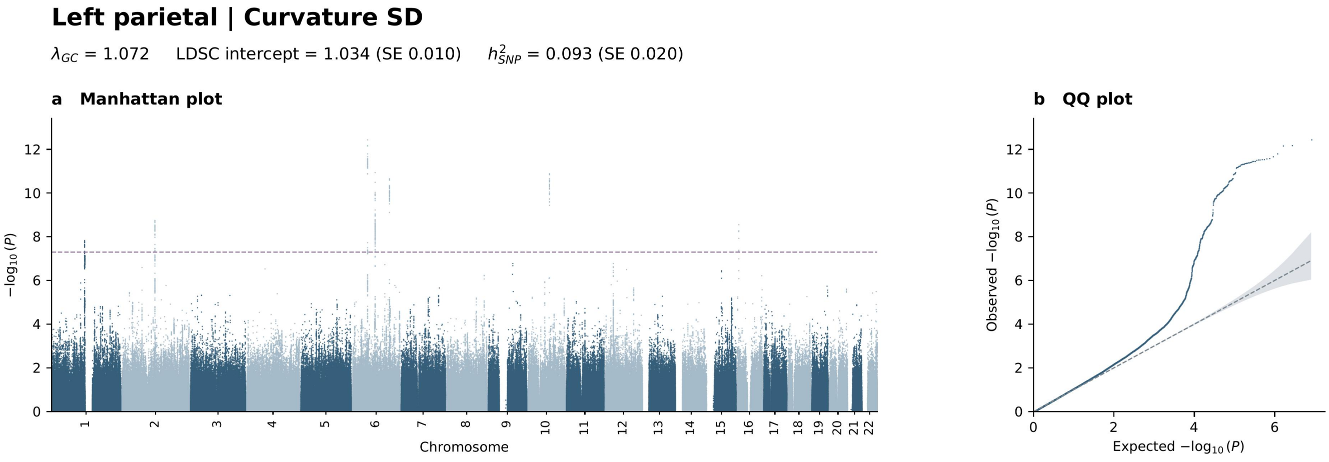


**Supplementary Fig. S30. GWAS of left parietal curvature SD.**
Manhattan and quantile–quantile plots. Alternating blue shades distinguish chromosomes; the dashed horizontal line marks $P = 5 \times 10^{-8}$ . The QQ band shows the null 95% interval. Genomic inflation, LDSC intercept and SNP heritability are reported with their available standard errors.

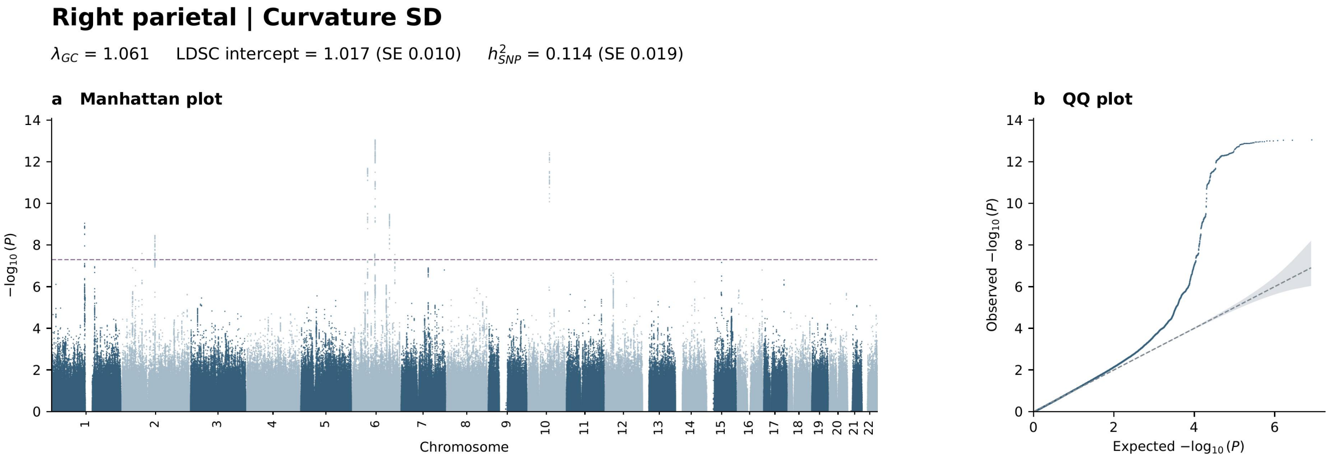


**Supplementary Fig. S31. GWAS of right parietal curvature SD.**
Manhattan and quantile–quantile plots. Alternating blue shades distinguish chromosomes; the dashed horizontal line marks $P = 5 \times 10^{-8}$ . The QQ band shows the null 95% interval. Genomic inflation, LDSC intercept and SNP heritability are reported with their available standard errors.

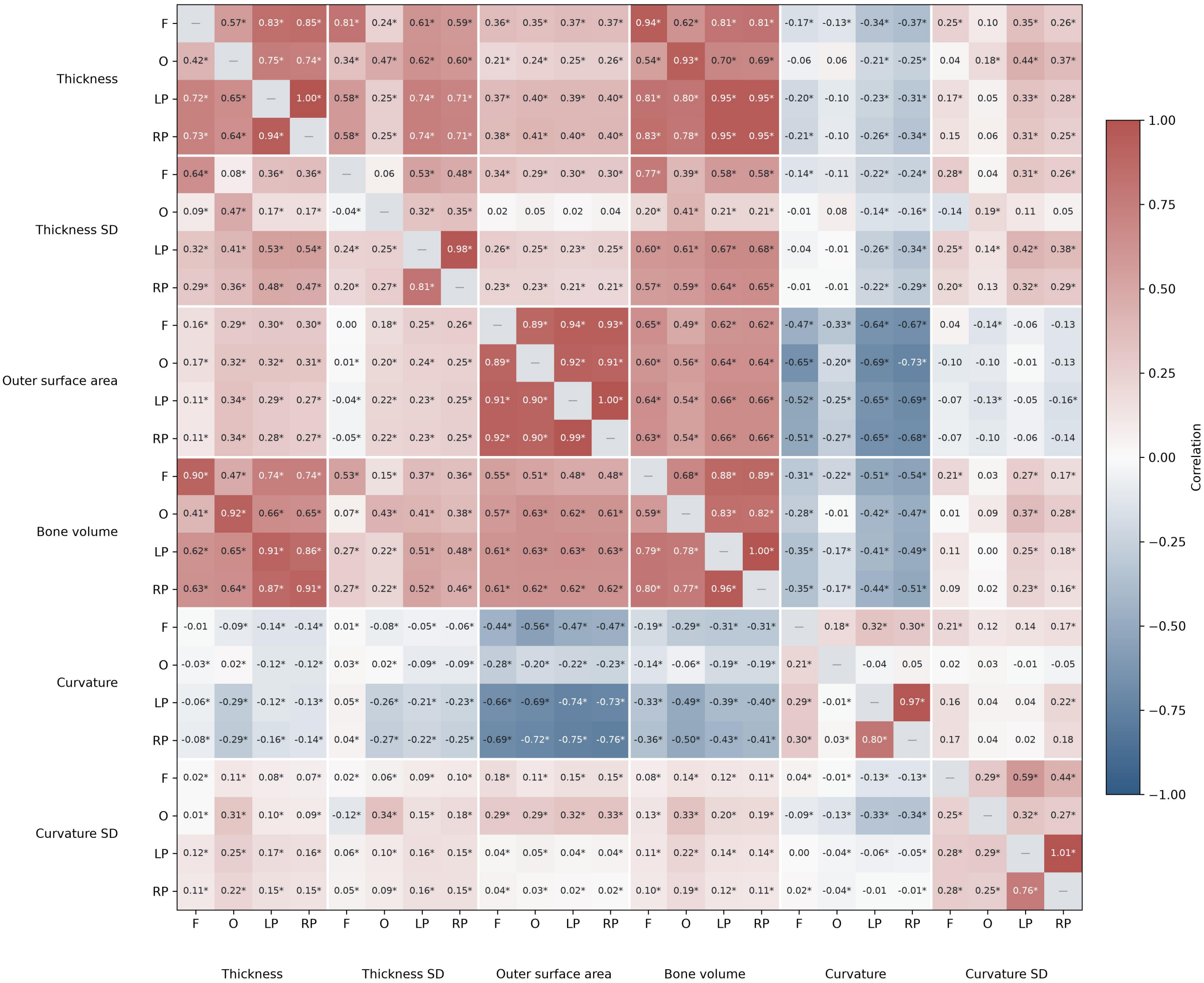


**Supplementary Fig. S32. Phenotypic and genetic correlations among 24 calvarial traits.**
Lower and upper triangles show Spearman phenotypic correlations and LDSC genetic correlations, respectively. Colors indicate correlation direction and magnitude. Asterisks denote FDR-adjusted $P < 0.05$, with correction across 276 pairs separately for each correlation type. F, frontal; O, occipital; LP, left parietal; RP, right parietal.

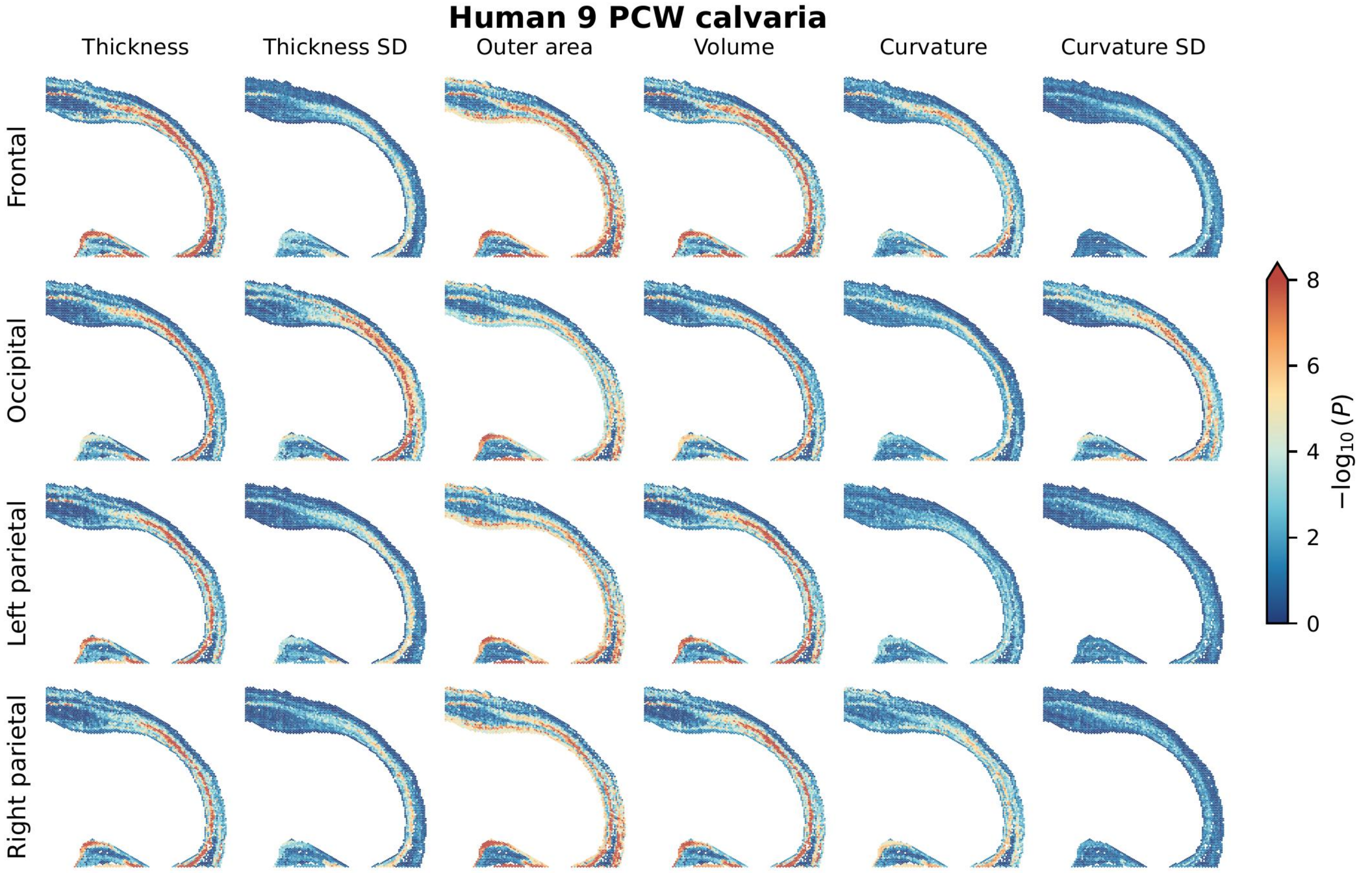


**Supplementary Fig. S33. Human 9 PCW calvaria spatial associations.**
Rows denote calvarial regions and columns denote measurements. Colors represent $-\log_{10}$ of the spatial association $P$ value, with the display saturated at 8. All observed spatial points are retained.

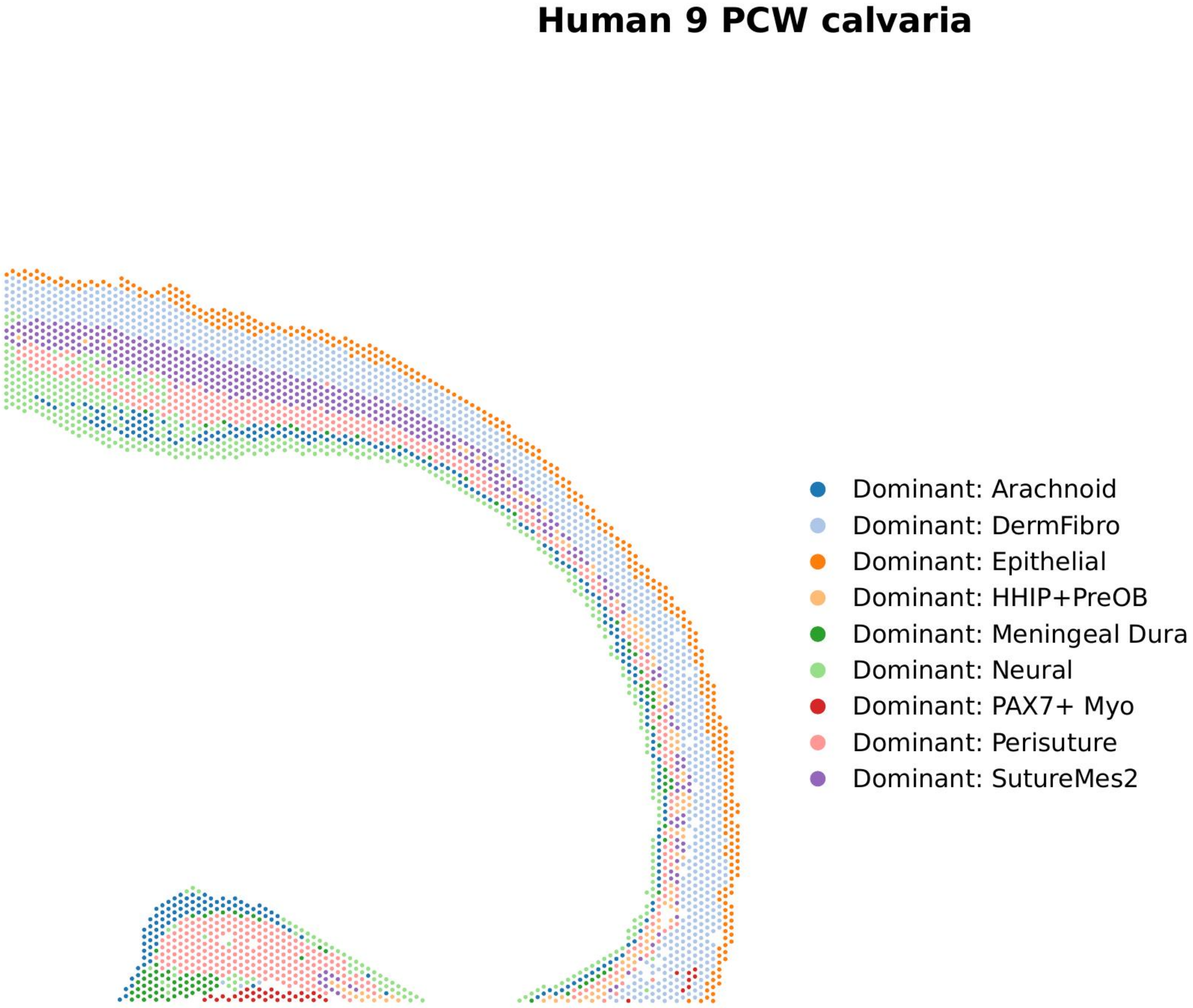


**Supplementary Fig. S34. Human 9 PCW calvaria annotations.**
Colors identify the dominant inferred cell2location component in each mixed spatial spot. Annotation names are listed in the legend.

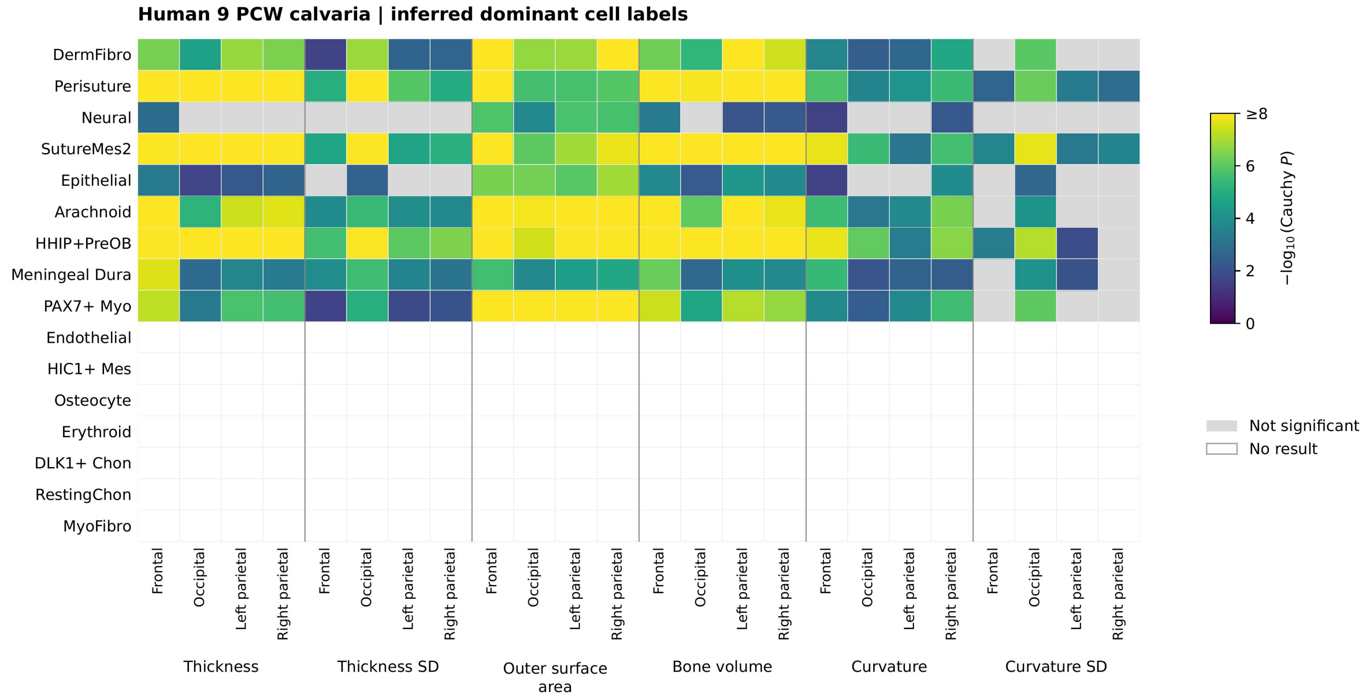


**Supplementary Fig. S35. Human 9 PCW calvaria annotation associations.**
Rows denote atlas annotations and columns denote calvarial traits. Color encodes $-\log_{10}$ of the raw Cauchy $P$ value for associations passing within-trait FDR correction; gray and white indicate nonsignificant and unavailable results, respectively.

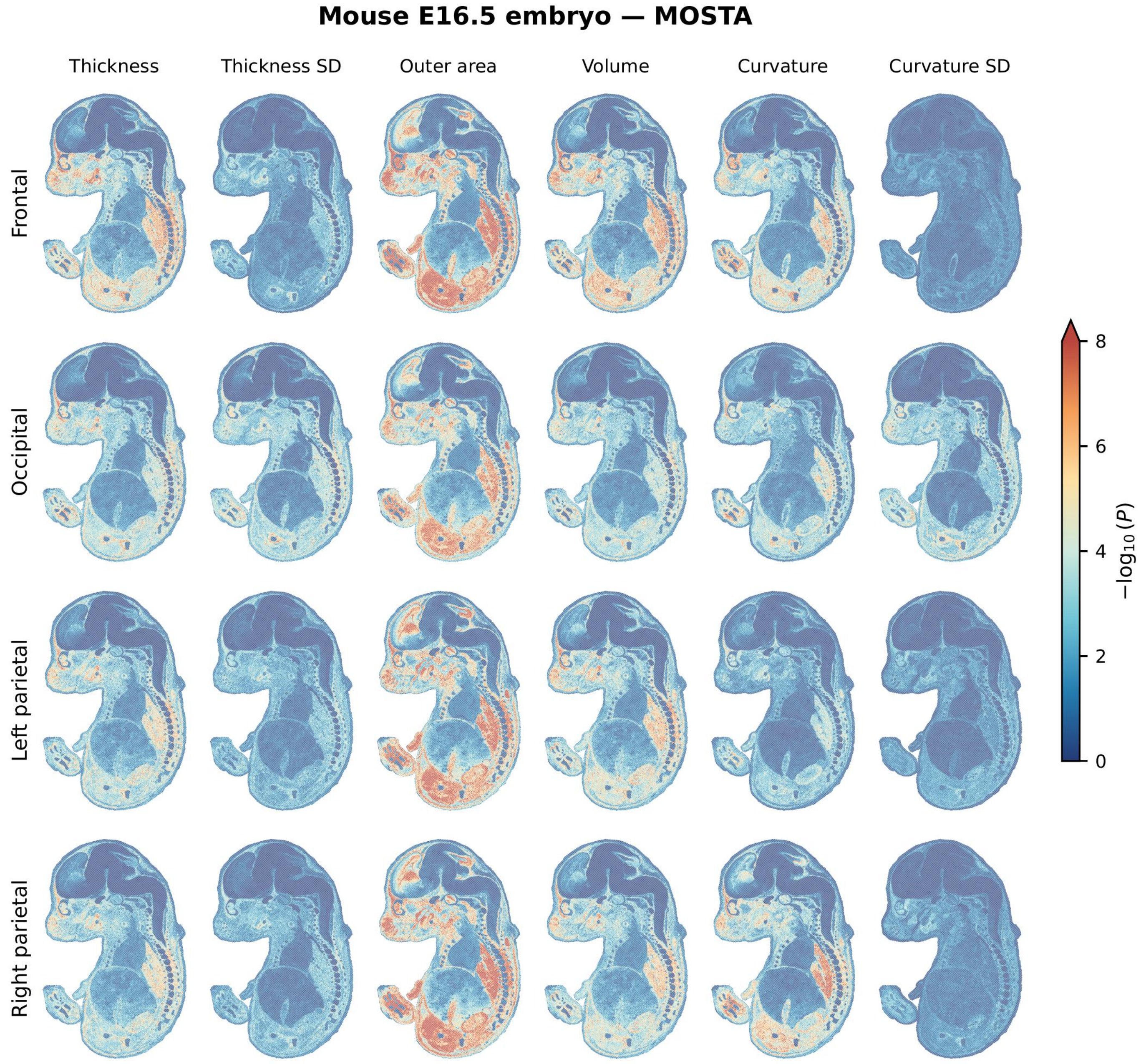


**Supplementary Fig. S36. Mouse E16.5 embryo spatial associations.**
Rows denote calvarial regions and columns denote measurements. Colors represent $-\log_{10}$ of the spatial association $P$ value, with the display saturated at 8. All observed spatial points are retained.

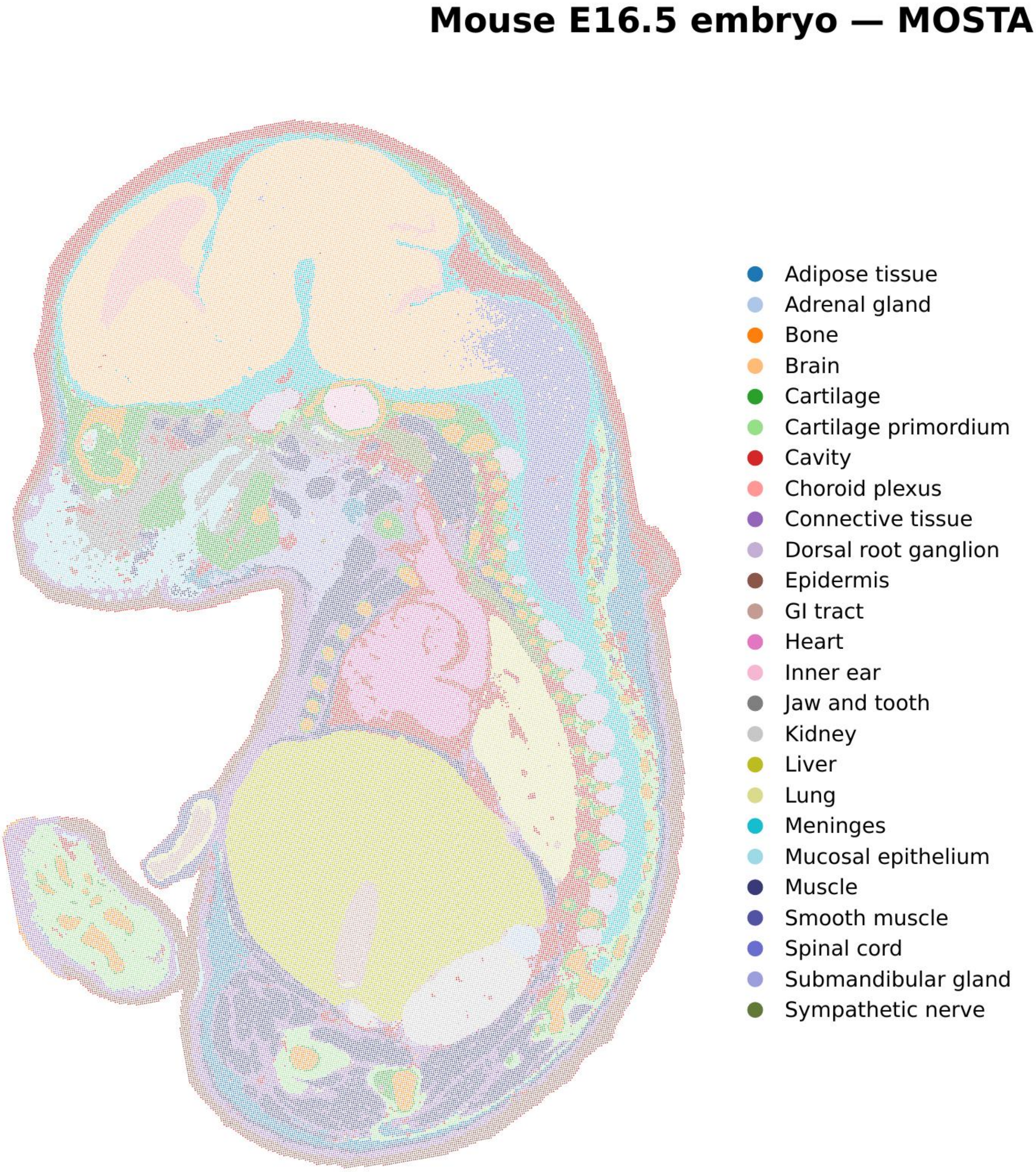


**Supplementary Fig. S37. Mouse E16.5 embryo annotations.**
Colors identify the original tissue annotations listed in the legend.

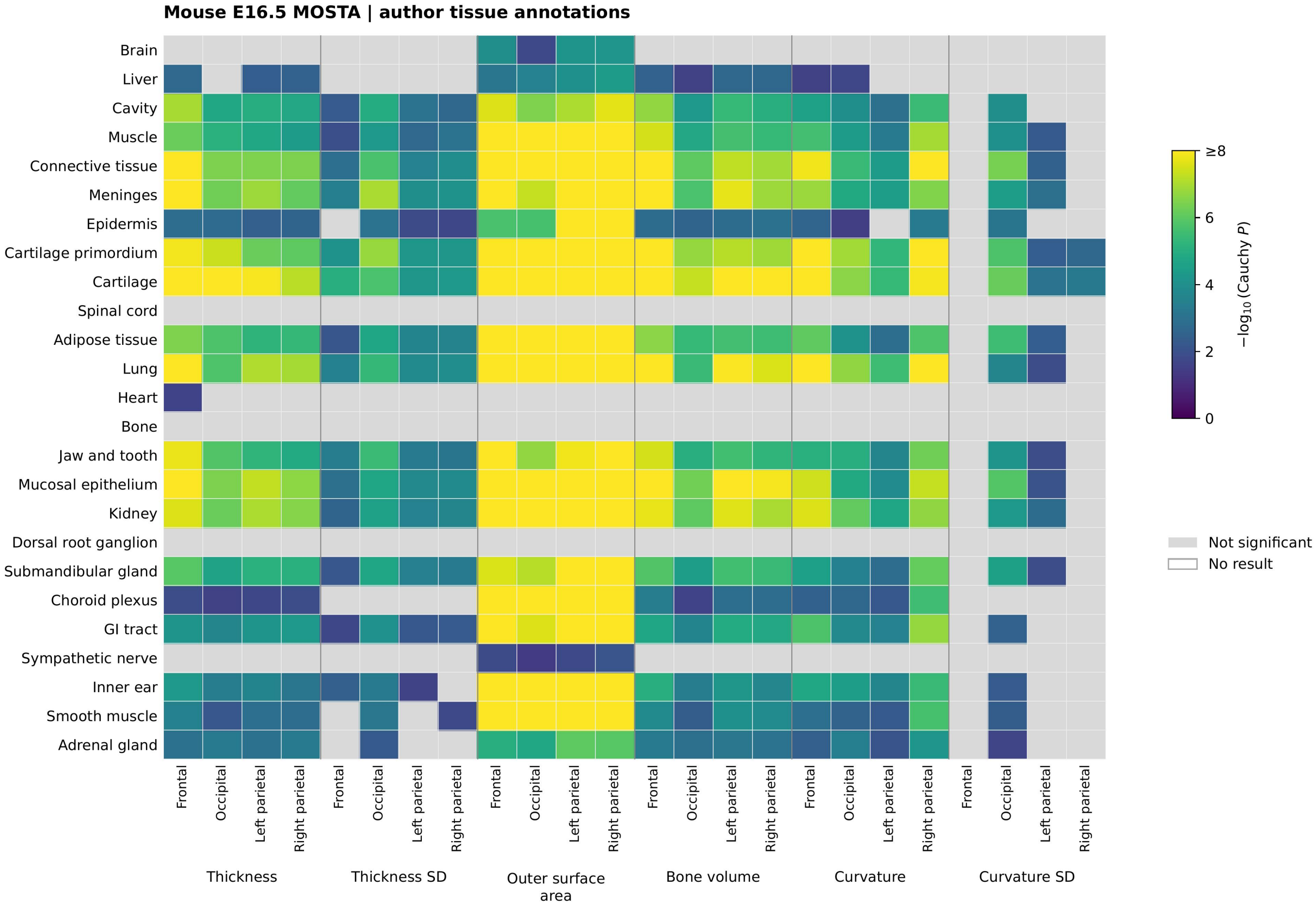


**Supplementary Fig. S38. Mouse E16.5 embryo annotation associations.**
Rows denote atlas annotations and columns denote calvarial traits. Color encodes $-\log_{10}$ of the raw Cauchy $P$ value for associations passing within-trait FDR correction; gray and white indicate nonsignificant and unavailable results, respectively.

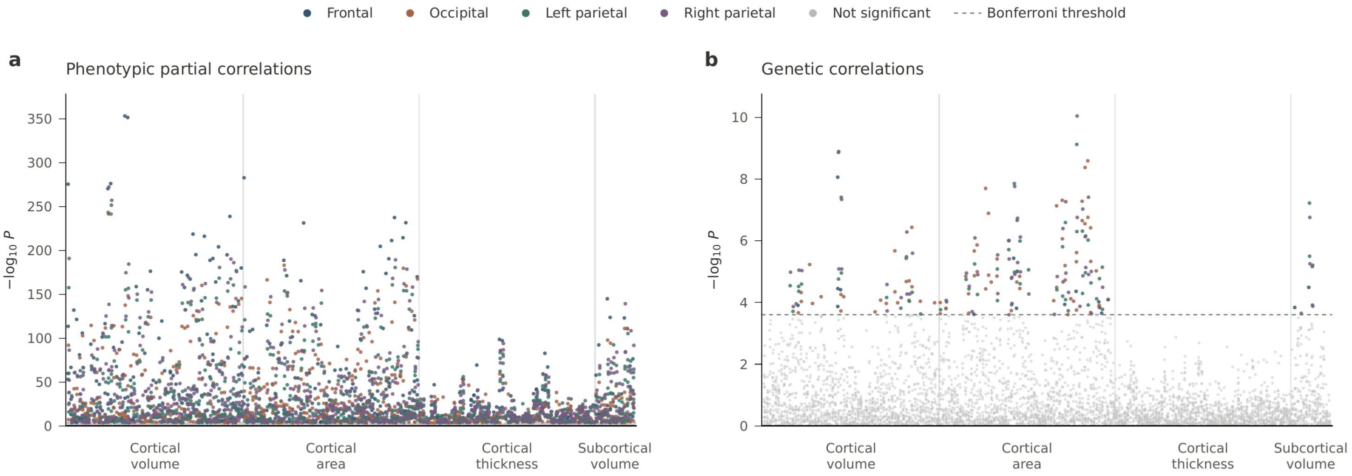


**Supplementary Fig. S39. Phenotypic and genetic associations with brain structure.**
Points represent calvarial–brain associations, grouped by cortical volume, cortical area, cortical thickness and subcortical volume. Colored significant points distinguish the four calvarial regions; gray points are nonsignificant. Dashed lines mark the Bonferroni threshold across 200 brain traits.

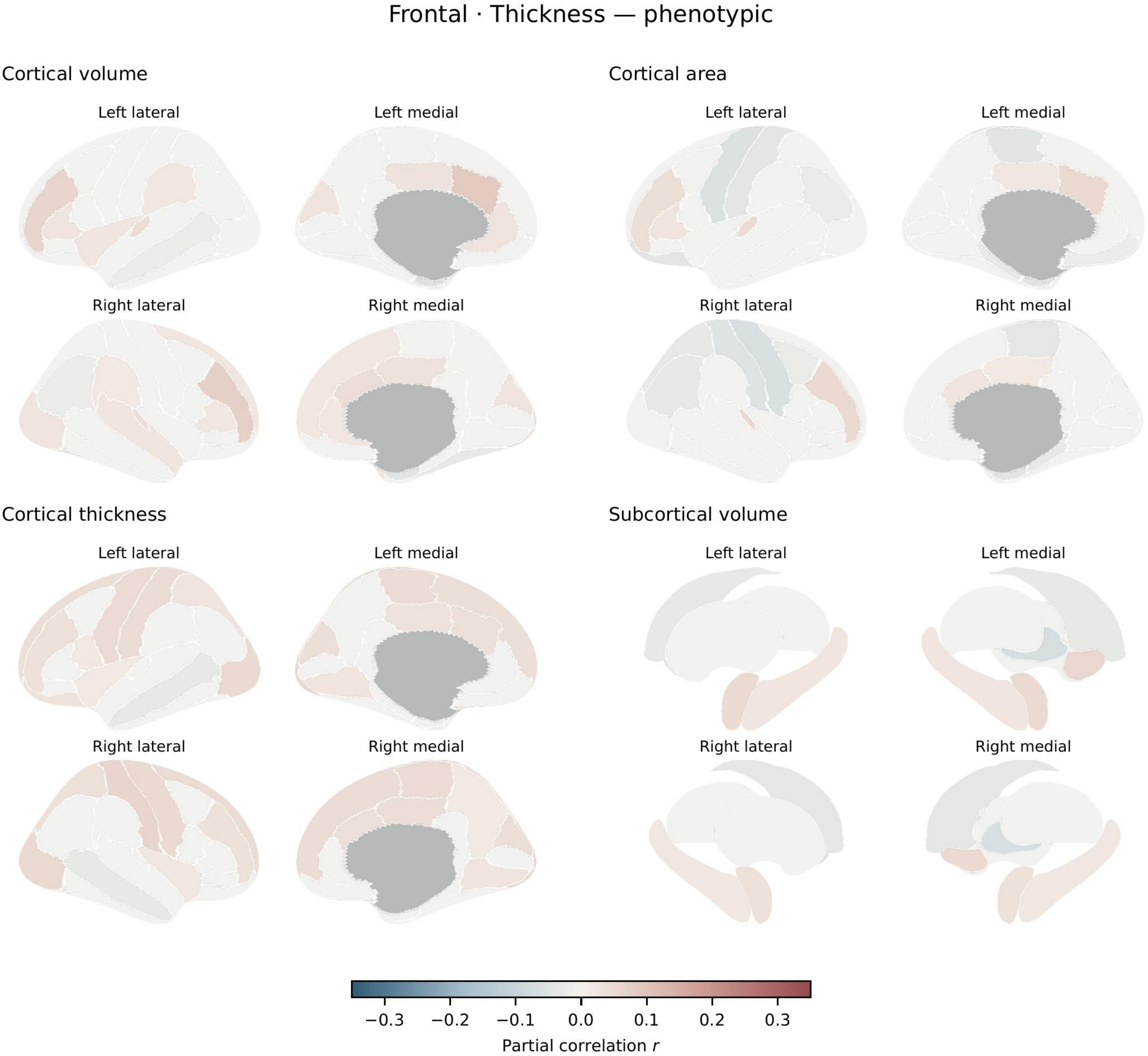


**Supplementary Fig. S40. Phenotypic brain associations with Frontal · Thickness.**
Colors show adjusted partial correlations for the calvarial trait named in the figure. Only Bonferroni-significant brain regions are colored; other regions are pale gray. White lines mark regional boundaries. Surface views are labeled; a common color scale is used across individual-trait maps.

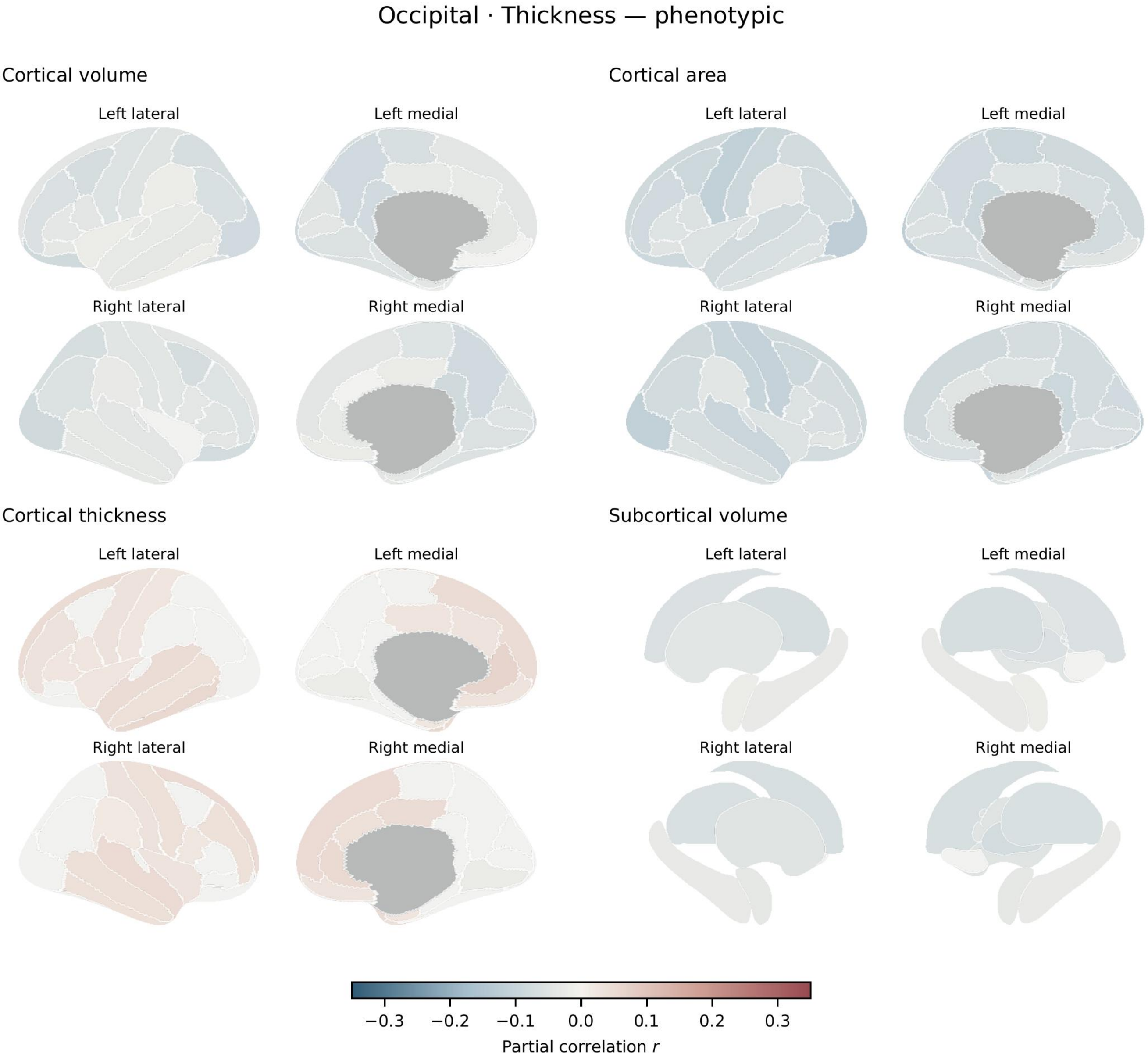


**Supplementary Fig. S41. Phenotypic brain associations with Occipital · Thickness.**
Colors show adjusted partial correlations for the calvarial trait named in the figure. Only Bonferroni-significant brain regions are colored; other regions are pale gray. White lines mark regional boundaries. Surface views are labeled; a common color scale is used across individual-trait maps.

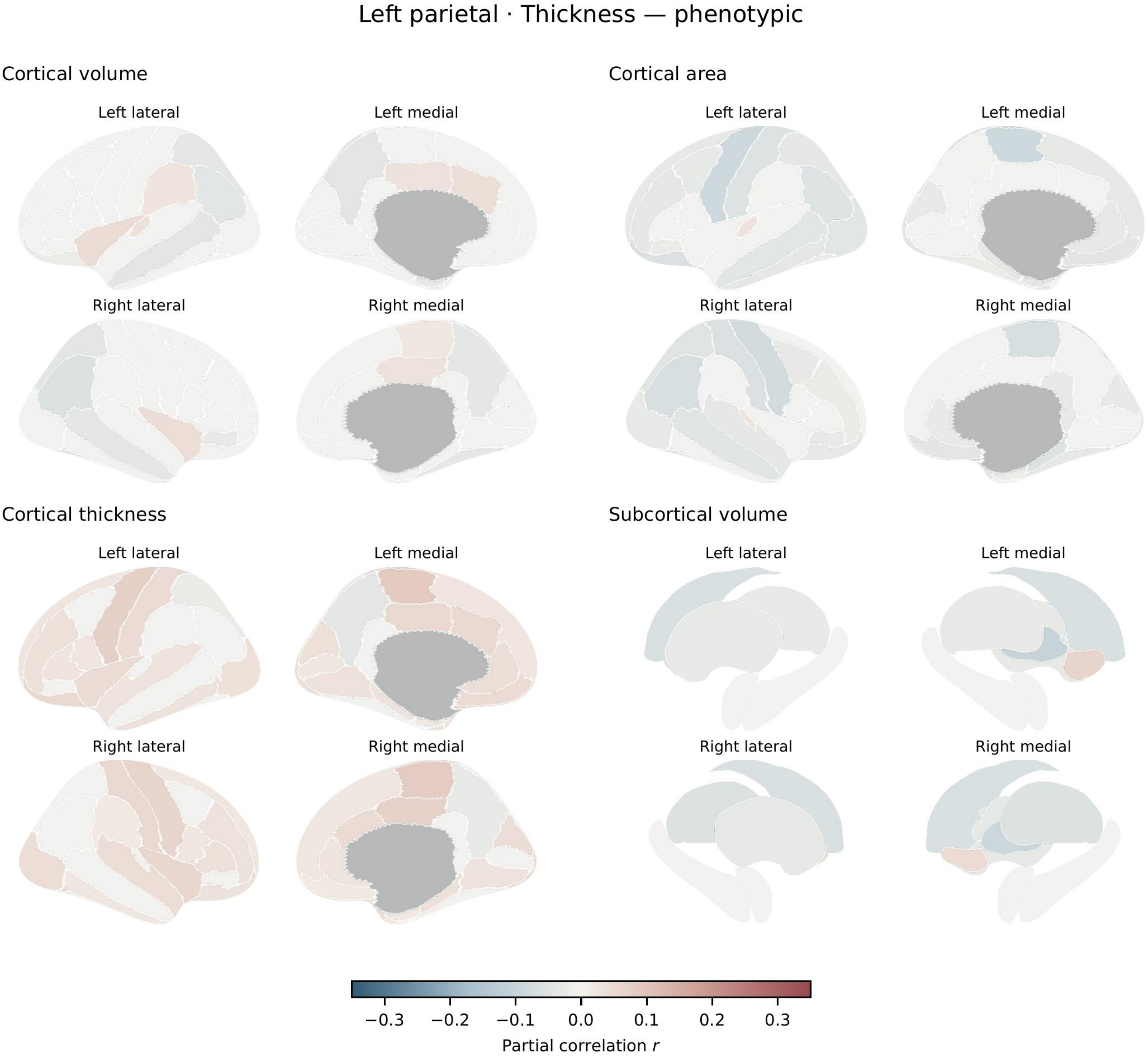


**Supplementary Fig. S42. Phenotypic brain associations with Left parietal · Thickness.**
Colors show adjusted partial correlations for the calvarial trait named in the figure. Only Bonferroni-significant brain regions are colored; other regions are pale gray. White lines mark regional boundaries. Surface views are labeled; a common color scale is used across individual-trait maps.

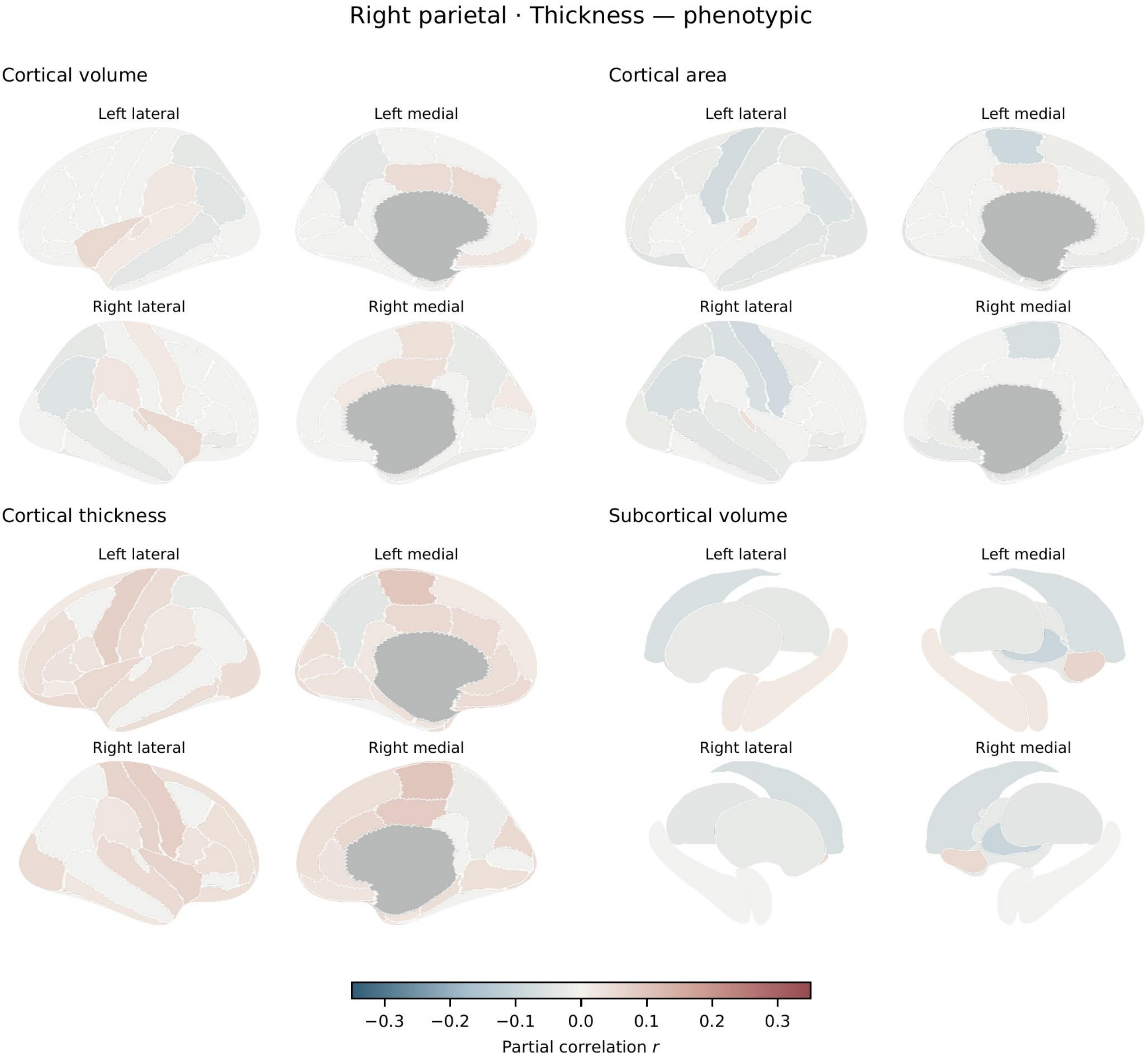


**Supplementary Fig. S43. Phenotypic brain associations with Right parietal · Thickness.**
Colors show adjusted partial correlations for the calvarial trait named in the figure. Only Bonferroni-significant brain regions are colored; other regions are pale gray. White lines mark regional boundaries. Surface views are labeled; a common color scale is used across individual-trait maps.

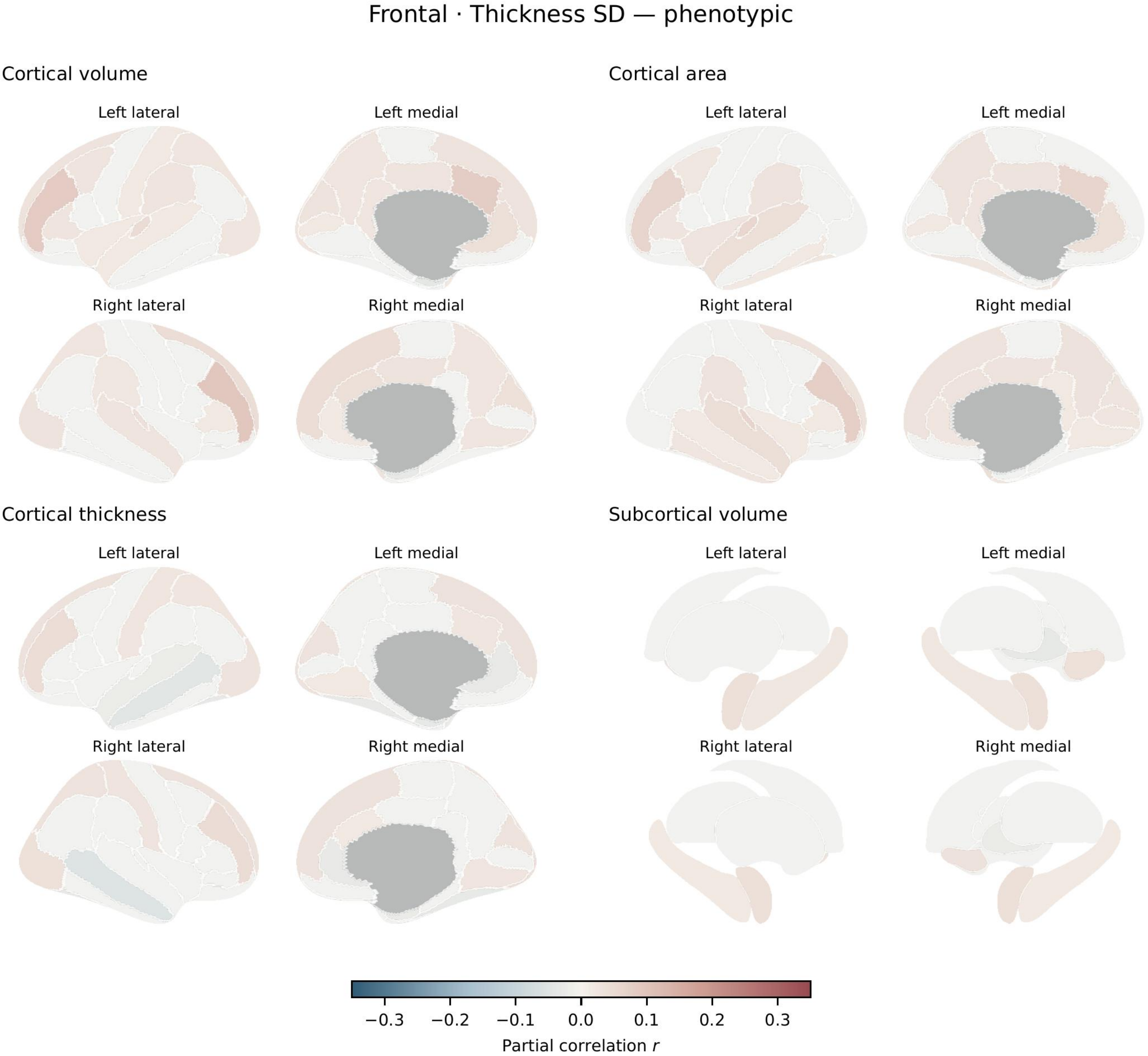


**Supplementary Fig. S44. Phenotypic brain associations with Frontal · Thickness SD.**
Colors show adjusted partial correlations for the calvarial trait named in the figure. Only Bonferroni-significant brain regions are colored; other regions are pale gray. White lines mark regional boundaries. Surface views are labeled; a common color scale is used across individual-trait maps.

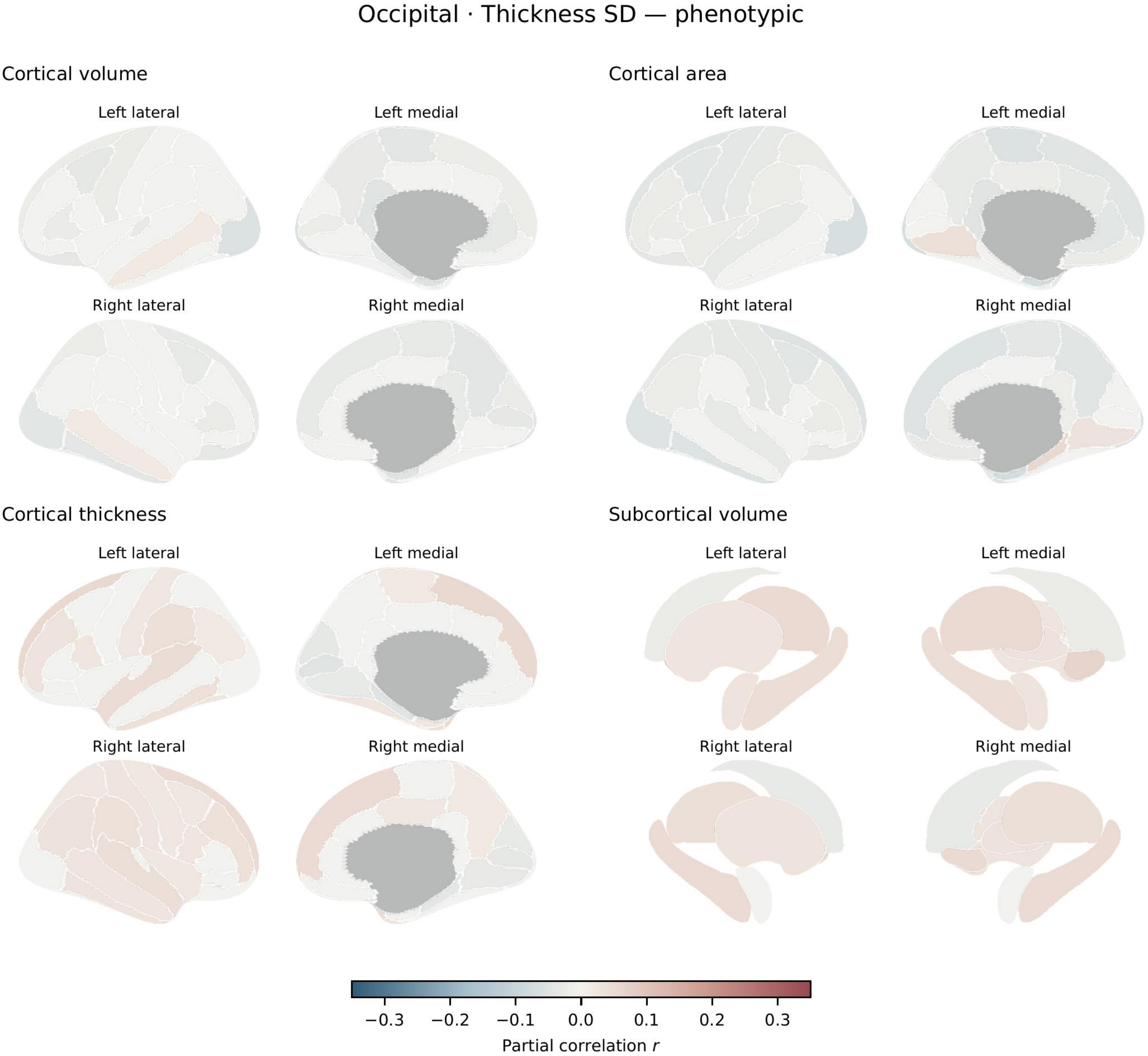


**Supplementary Fig. S45. Phenotypic brain associations with Occipital · Thickness SD.**
Colors show adjusted partial correlations for the calvarial trait named in the figure. Only Bonferroni-significant brain regions are colored; other regions are pale gray. White lines mark regional boundaries. Surface views are labeled; a common color scale is used across individual-trait maps.

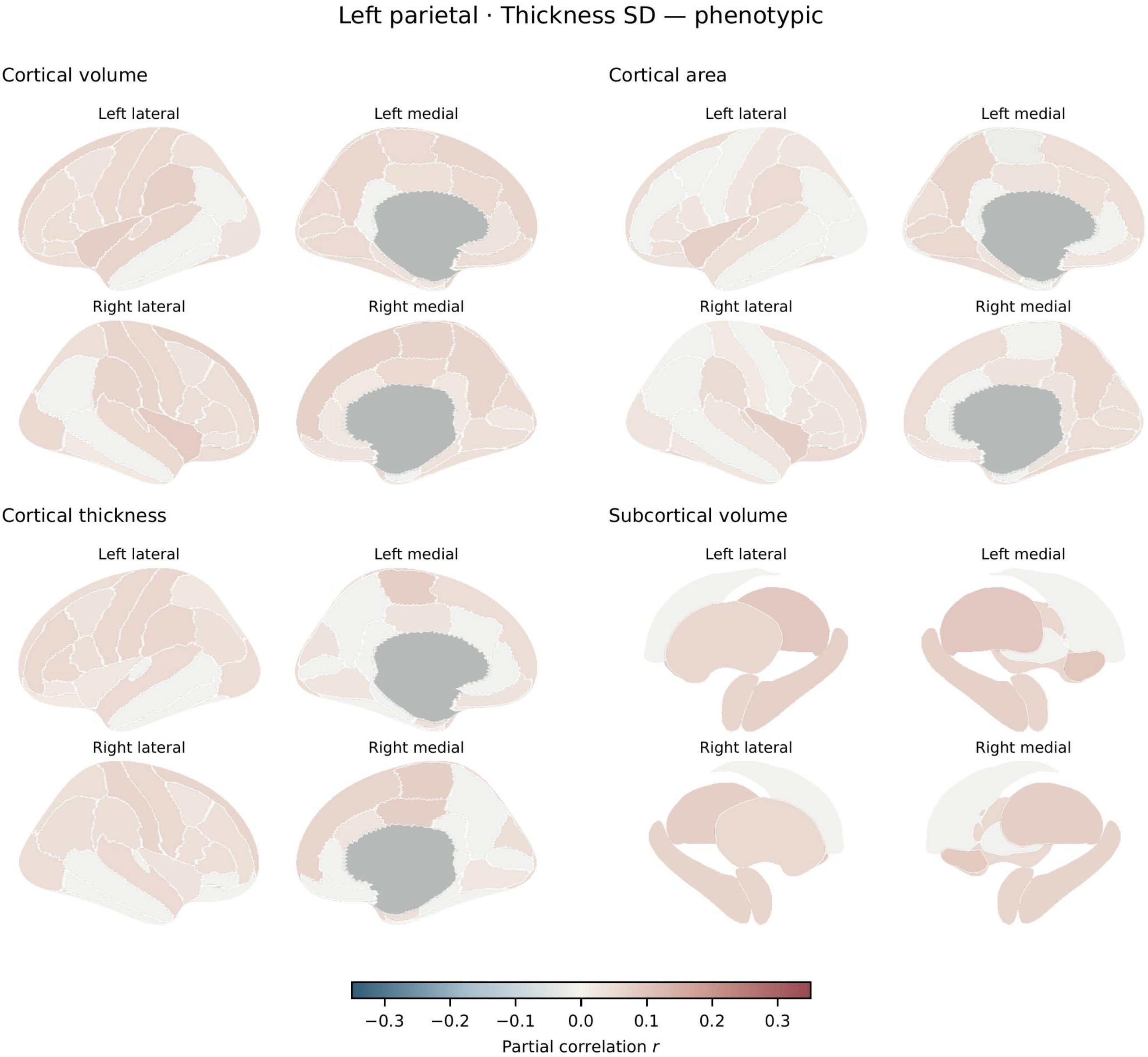



**Supplementary Fig. S46. Phenotypic brain associations with Left parietal · Thickness SD**
Colors show adjusted partial correlations for the calvarial trait named in the figure. Only Bonferroni-significant brain regions are colored; other regions are pale gray. White lines mark regional boundaries. Surface views are labeled; a common color scale is used across individual-trait maps.

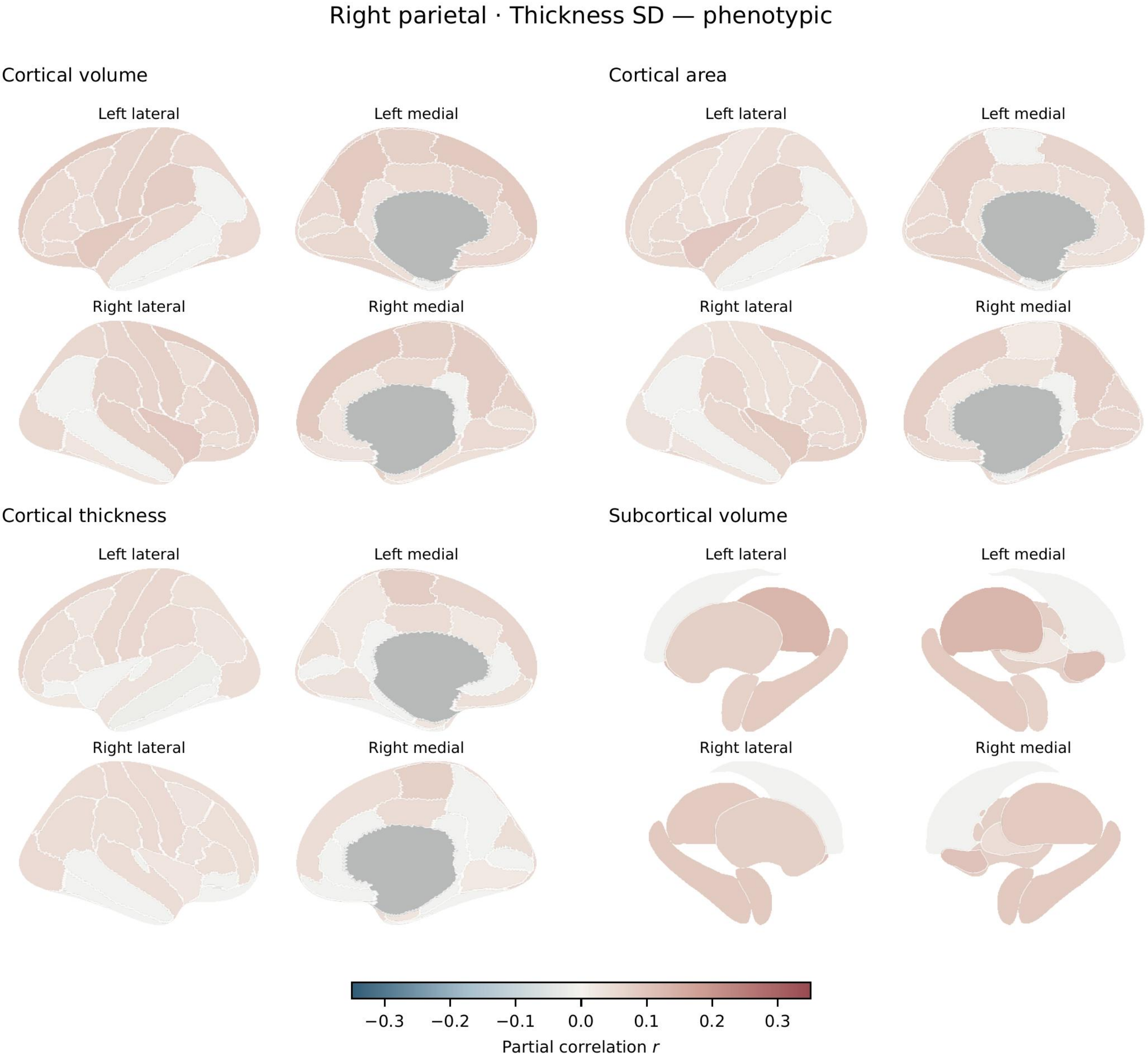


**Supplementary Fig. S47. Phenotypic brain associations with Right parietal · Thickness SD.**
Colors show adjusted partial correlations for the calvarial trait named in the figure. Only Bonferroni-significant brain regions are colored; other regions are pale gray. White lines mark regional boundaries. Surface views are labeled; a common color scale is used across individual-trait maps.

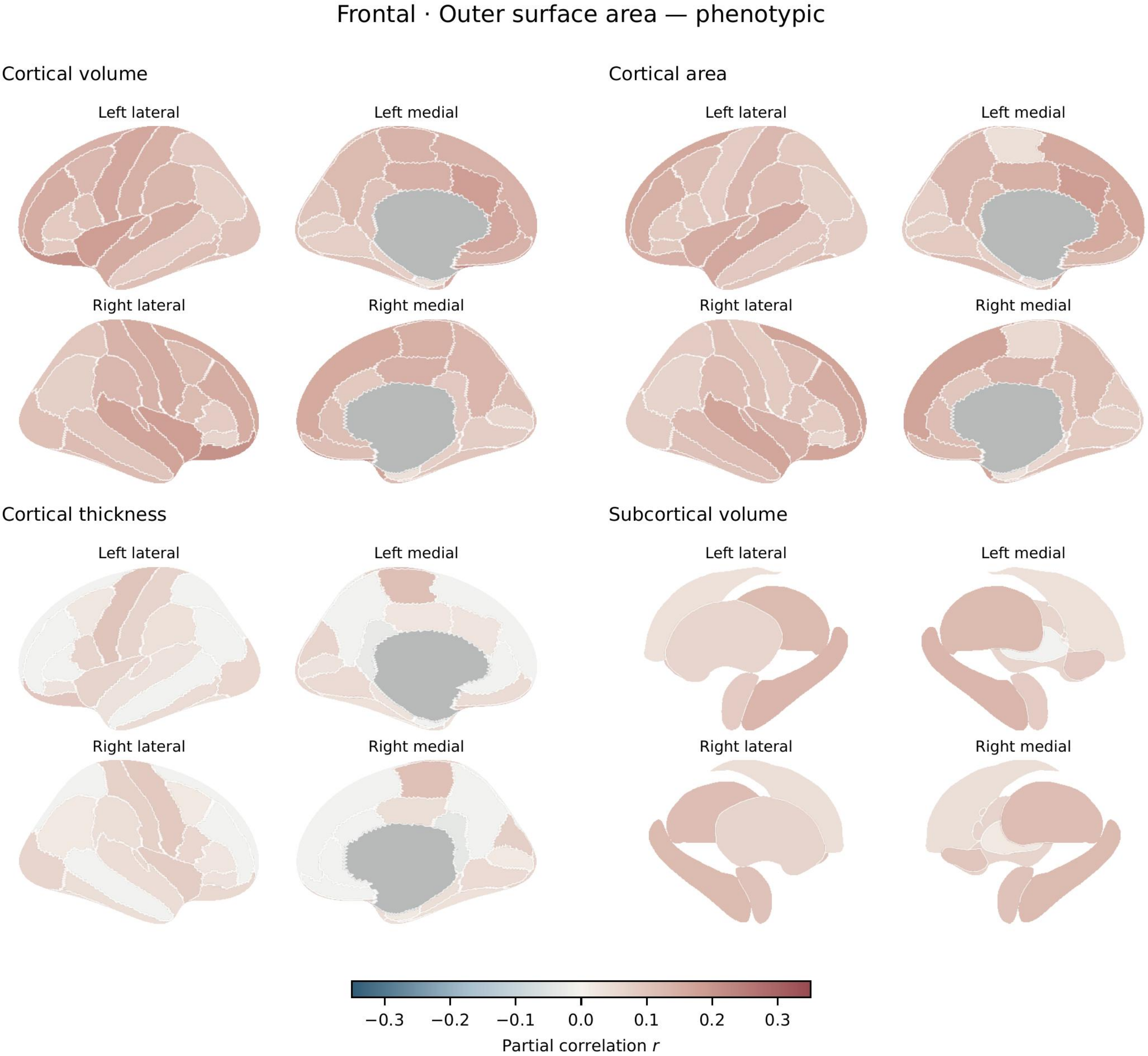


**Supplementary Fig. S48. Phenotypic brain associations with Frontal · Outer surface area.**
Colors show adjusted partial correlations for the calvarial trait named in the figure. Only Bonferroni-significant brain regions are colored; other regions are pale gray. White lines mark regional boundaries. Surface views are labeled; a common color scale is used across individual-trait maps.

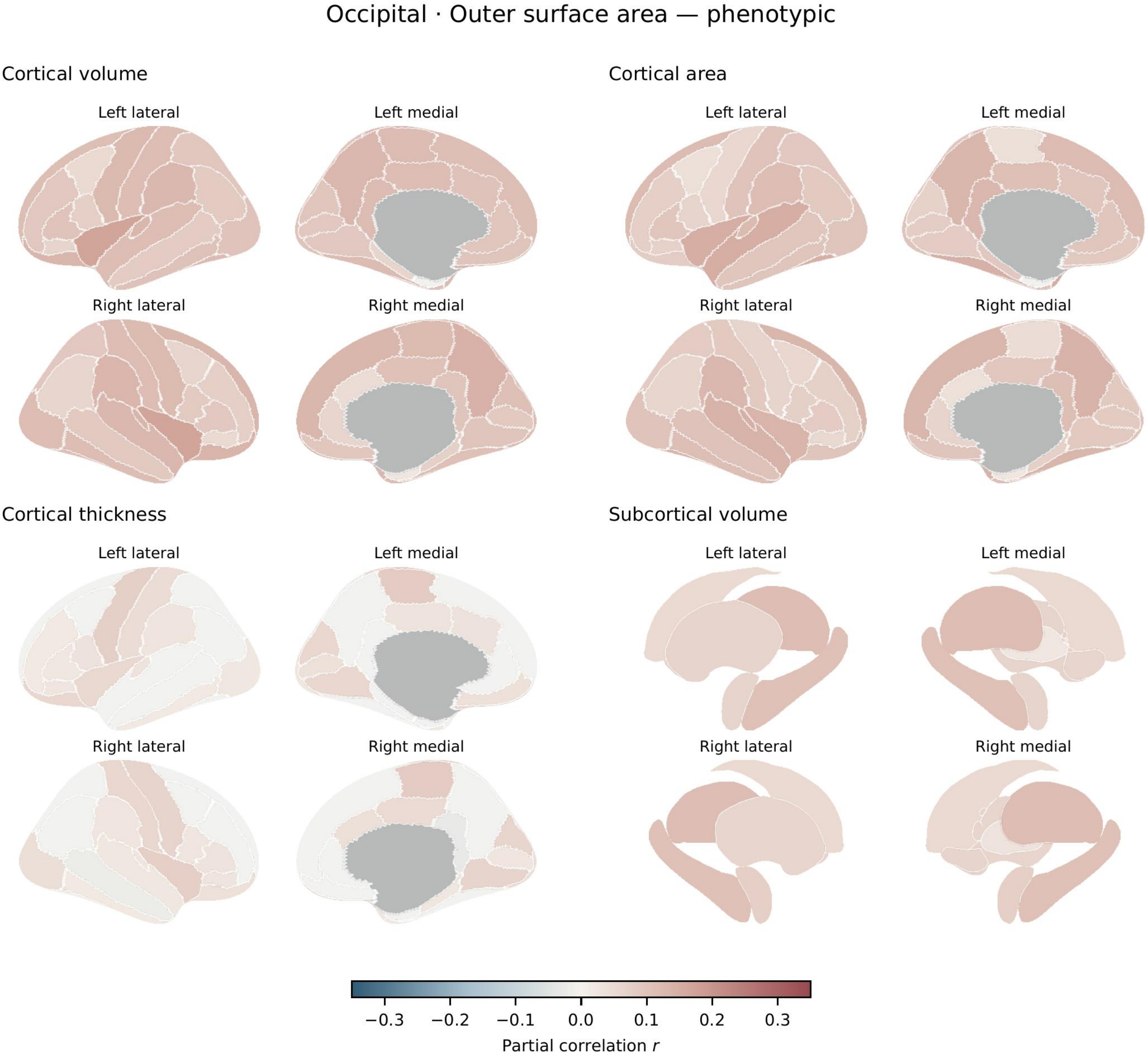


**Supplementary Fig. S49. Phenotypic brain associations with Occipital · Outer surface area.**
Colors show adjusted partial correlations for the calvarial trait named in the figure. Only Bonferroni-significant brain regions are colored; other regions are pale gray. White lines mark regional boundaries. Surface views are labeled; a common color scale is used across individual-trait maps.

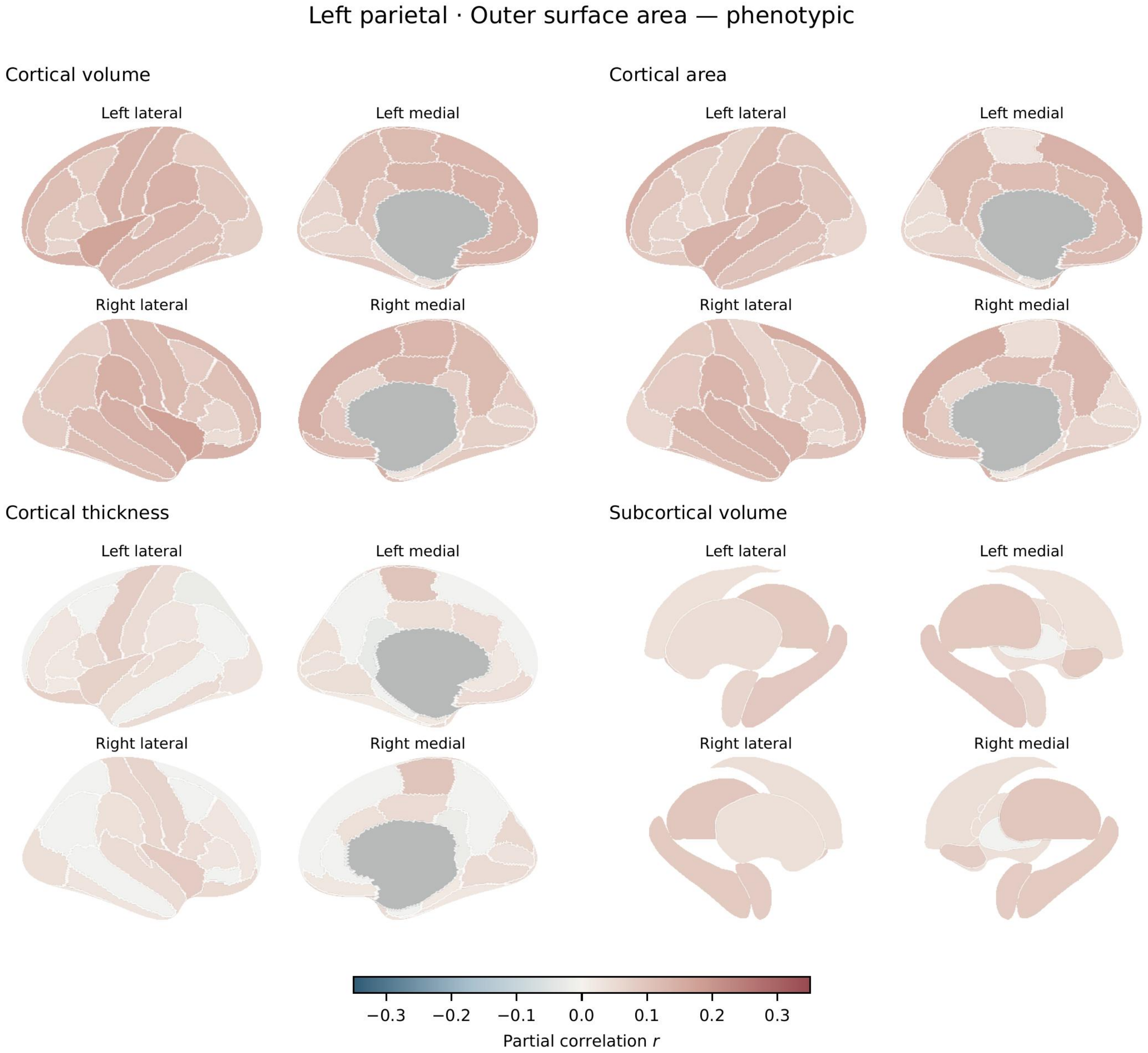


**Supplementary Fig. S50. Phenotypic brain associations with Left parietal · Outer surface area.**
Colors show adjusted partial correlations for the calvarial trait named in the figure. Only Bonferroni-significant brain regions are colored; other regions are pale gray. White lines mark regional boundaries. Surface views are labeled; a common color scale is used across individual-trait maps.

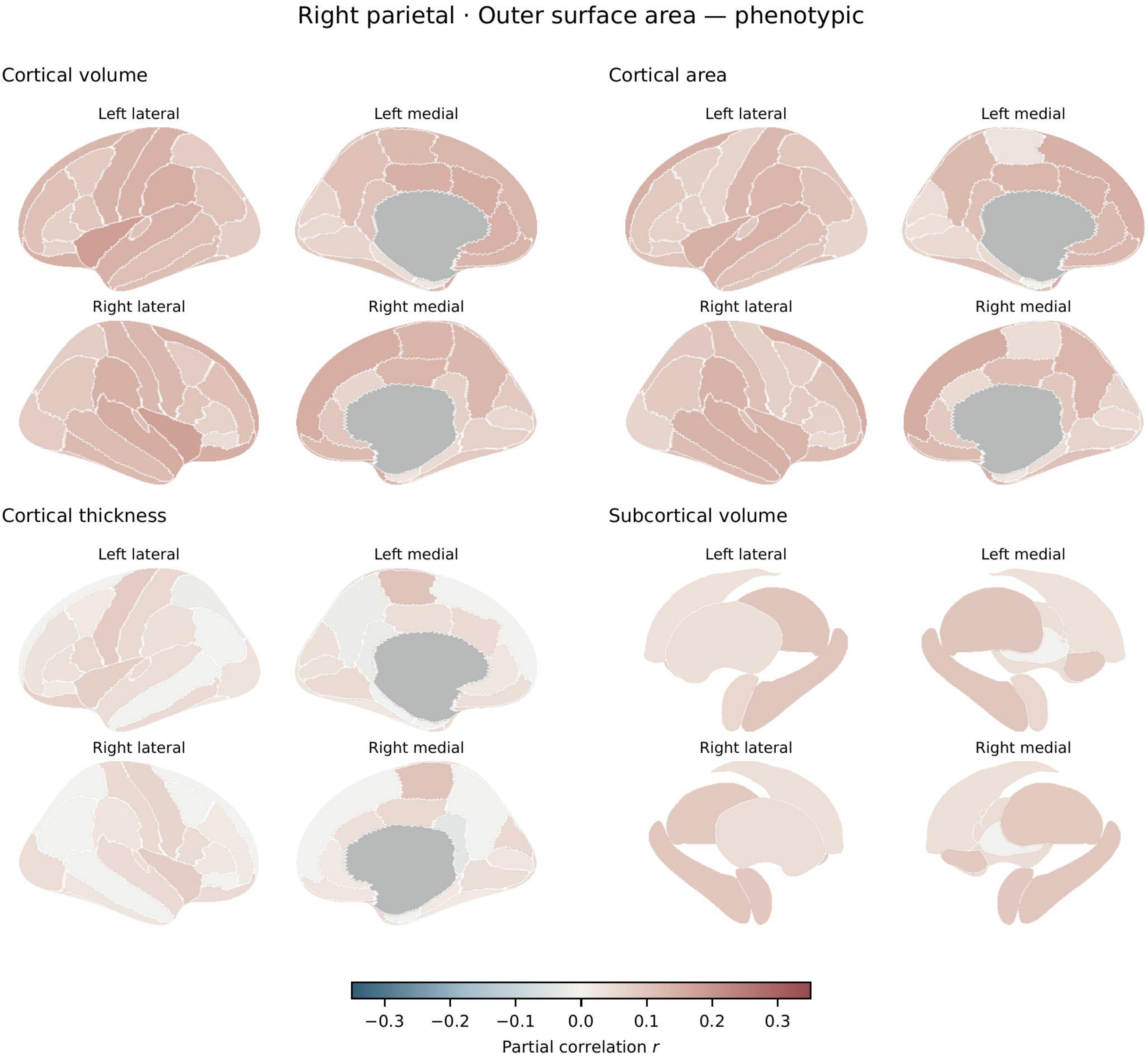


**Supplementary Fig. S51. Phenotypic brain associations with Right parietal · Outer surface area.**
Colors show adjusted partial correlations for the calvarial trait named in the figure. Only Bonferroni-significant brain regions are colored; other regions are pale gray. White lines mark regional boundaries. Surface views are labeled; a common color scale is used across individual-trait maps.

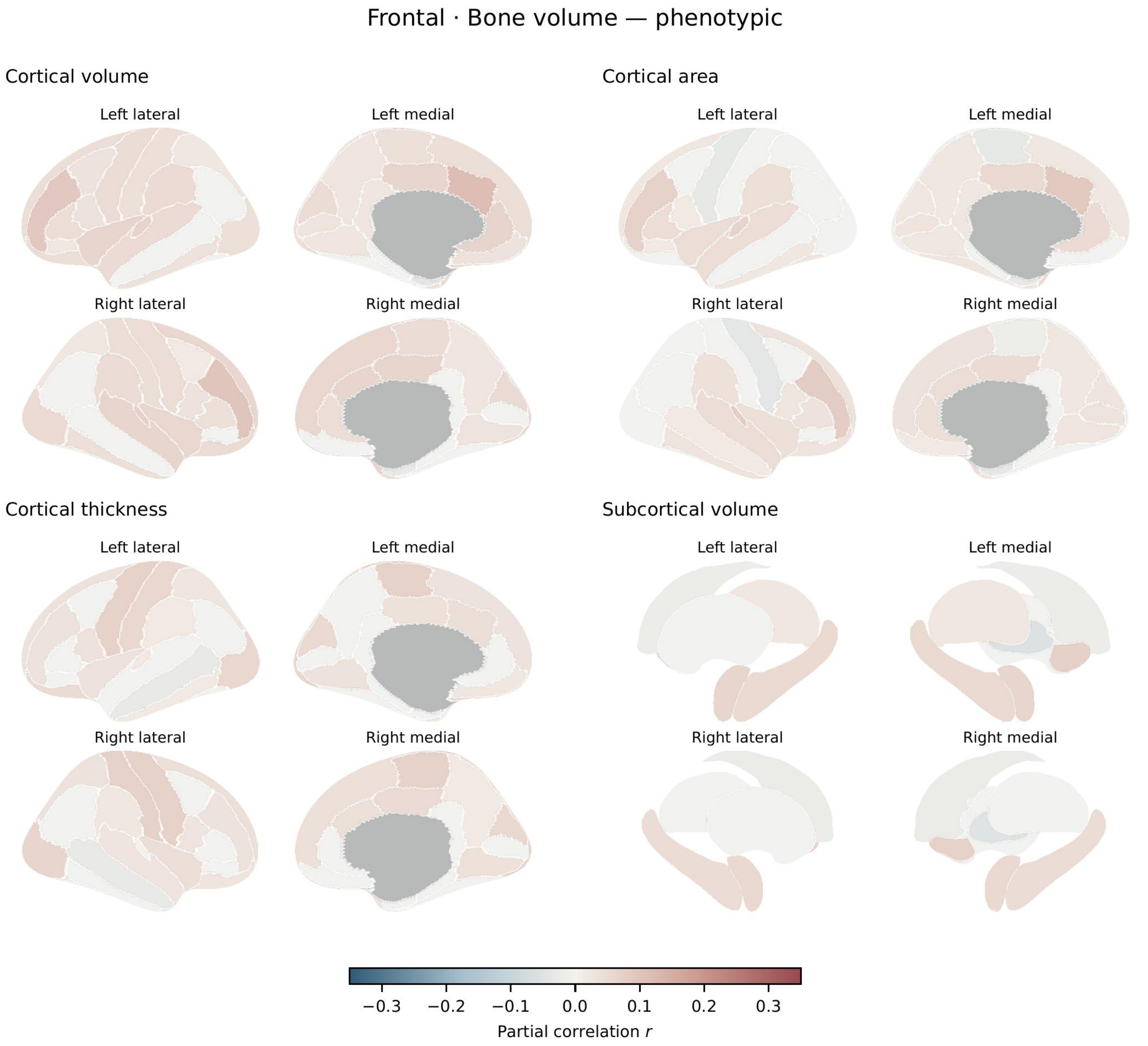


**Supplementary Fig. S52. Phenotypic brain associations with Frontal · Bone volume.**
Colors show adjusted partial correlations for the calvarial trait named in the figure. Only Bonferroni-significant brain regions are colored; other regions are pale gray. White lines mark regional boundaries. Surface views are labeled; a common color scale is used across individual-trait maps.

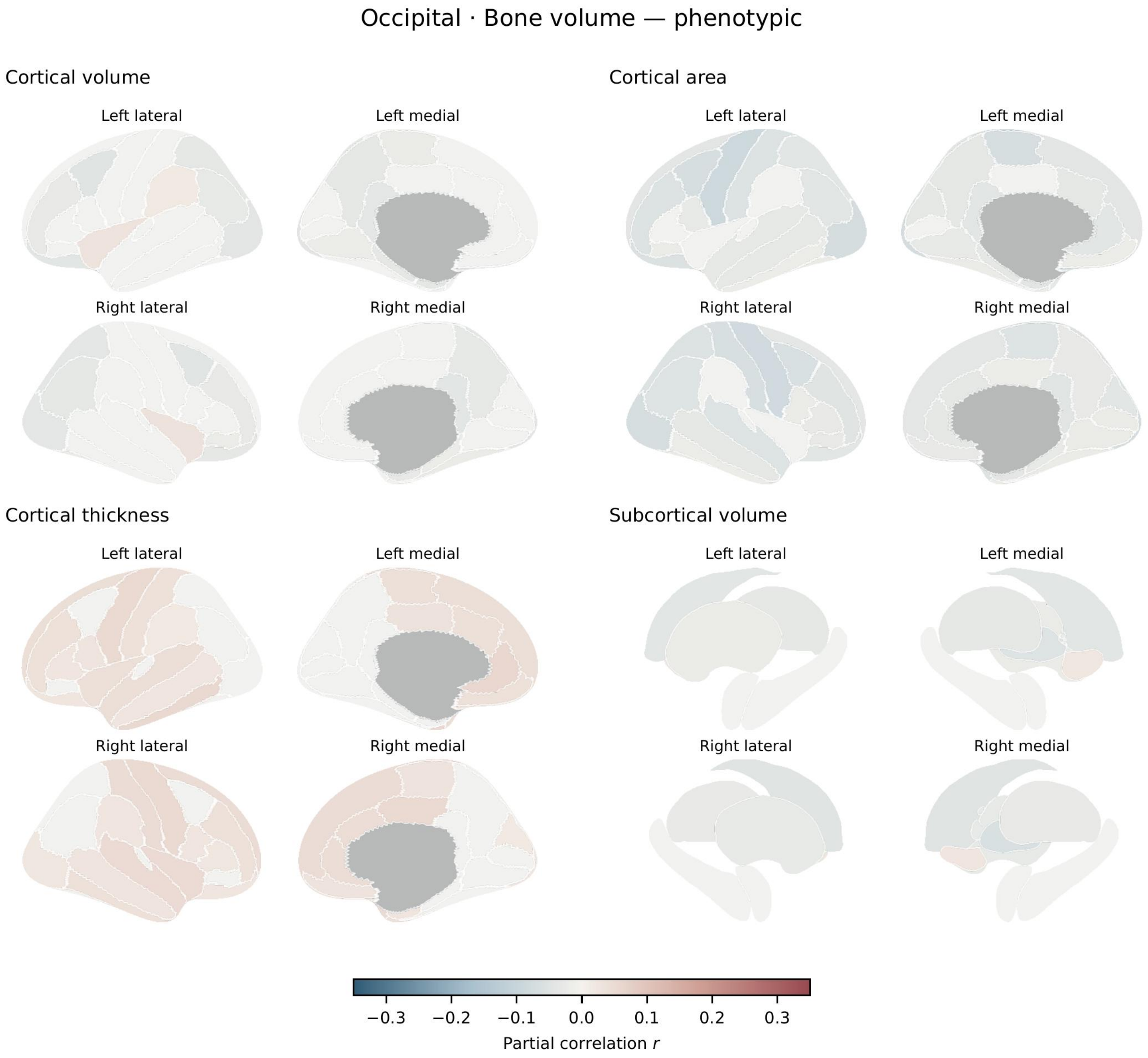


**Supplementary Fig. S53. Phenotypic brain associations with Occipital · Bone volume.**
Colors show adjusted partial correlations for the calvarial trait named in the figure. Only Bonferroni-significant brain regions are colored; other regions are pale gray. White lines mark regional boundaries. Surface views are labeled; a common color scale is used across individual-trait maps.

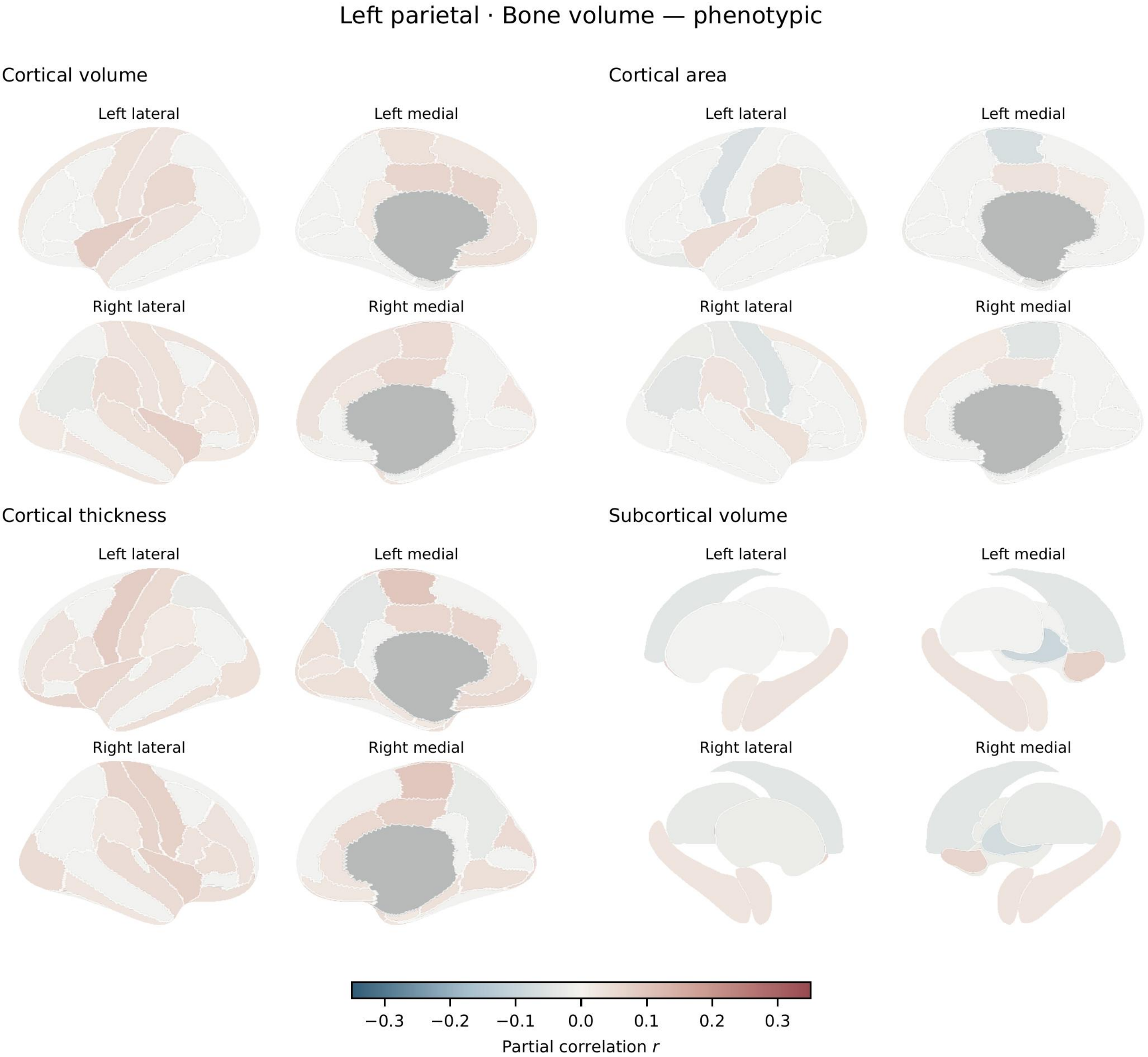


**Supplementary Fig. S54. Phenotypic brain associations with Left parietal · Bone volume.**
Colors show adjusted partial correlations for the calvarial trait named in the figure. Only Bonferroni-significant brain regions are colored; other regions are pale gray. White lines mark regional boundaries. Surface views are labeled; a common color scale is used across individual-trait maps.

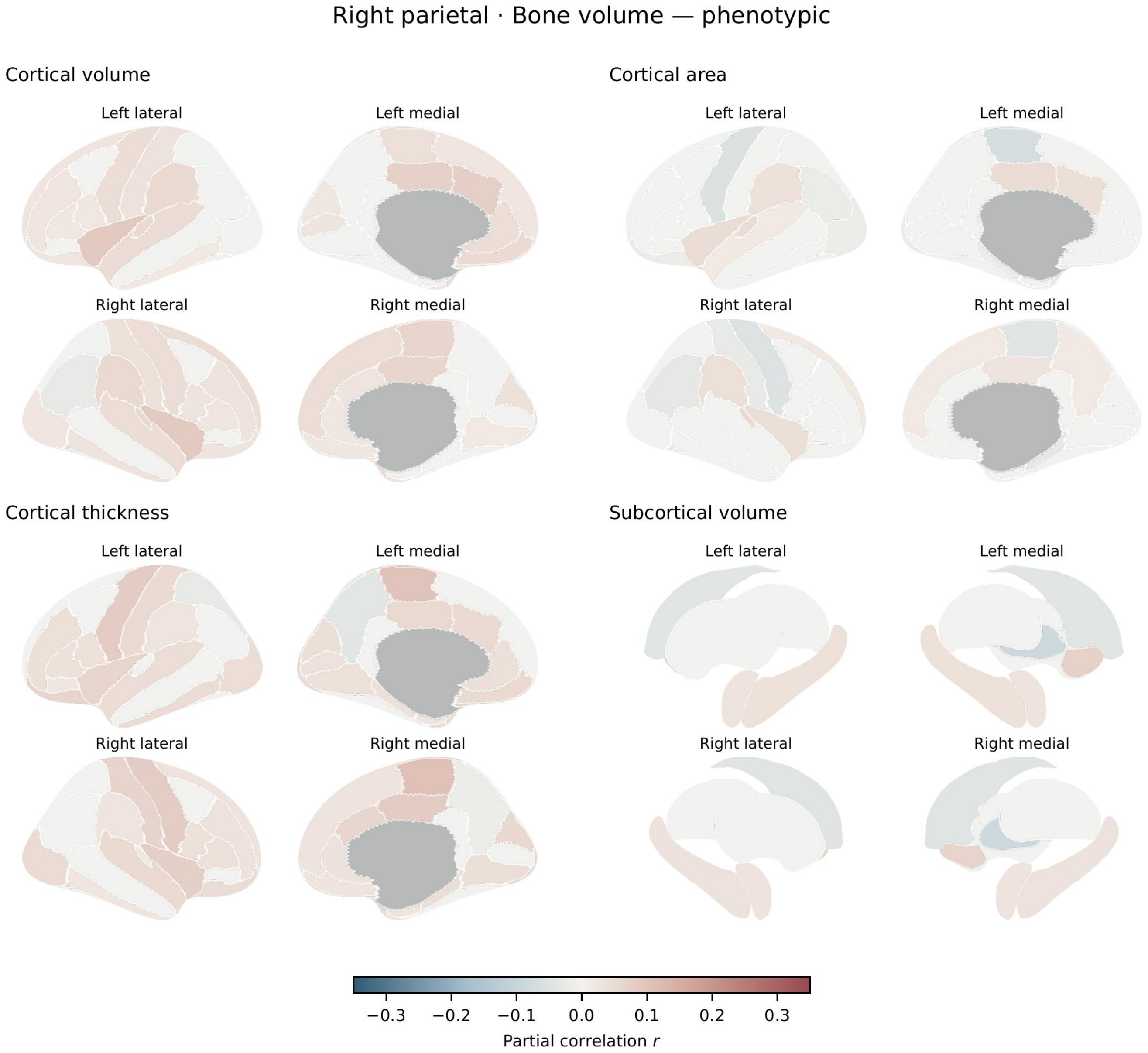


**Supplementary Fig. S55. Phenotypic brain associations with Right parietal · Bone volume.**
Colors show adjusted partial correlations for the calvarial trait named in the figure. Only Bonferroni-significant brain regions are colored; other regions are pale gray. White lines mark regional boundaries. Surface views are labeled; a common color scale is used across individual-trait maps.

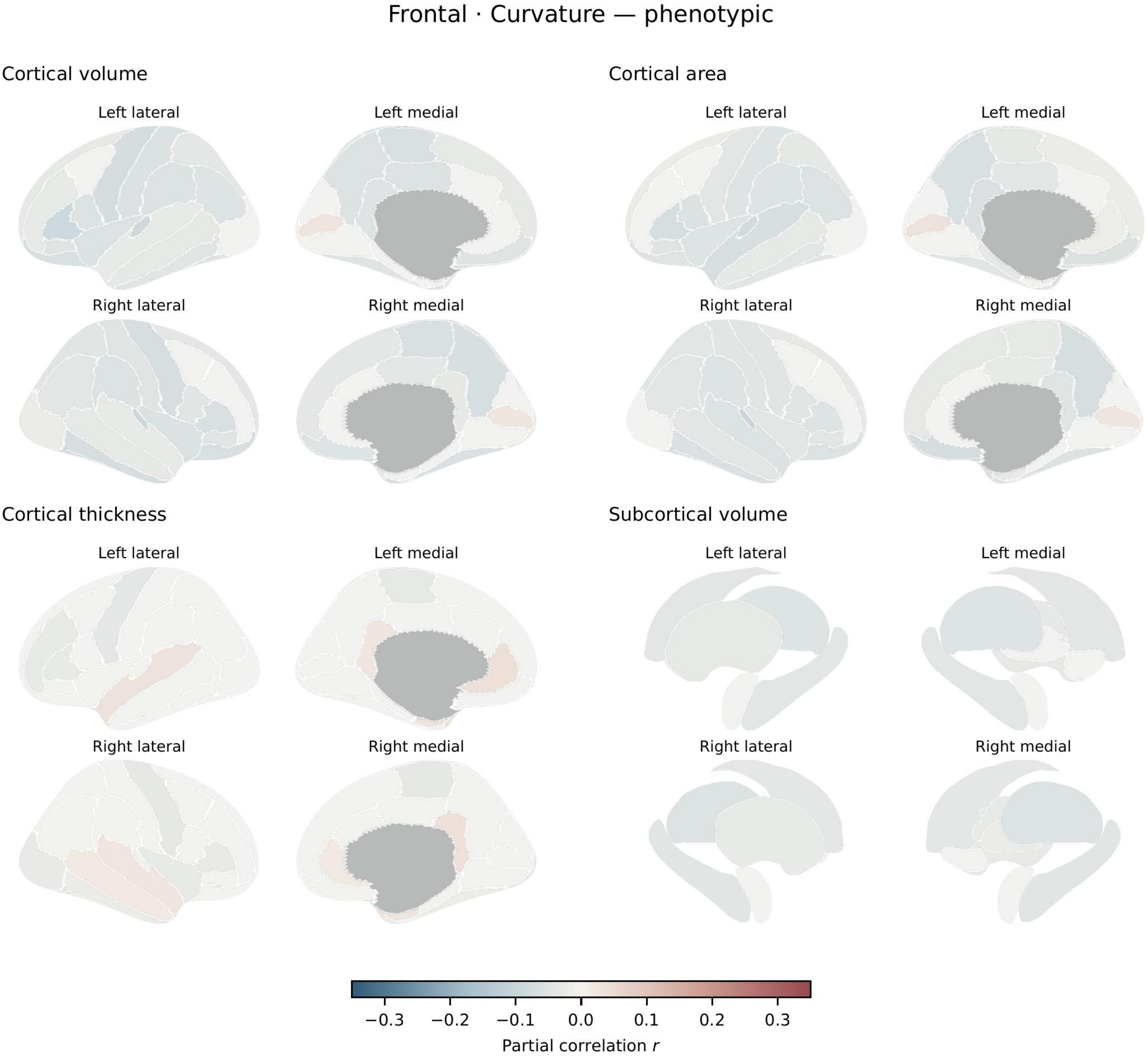


**Supplementary Fig. S56. Phenotypic brain associations with Frontal · Curvature.**
Colors show adjusted partial correlations for the calvarial trait named in the figure. Only Bonferroni-significant brain regions are colored; other regions are pale gray. White lines mark regional boundaries. Surface views are labeled; a common color scale is used across individual-trait maps.

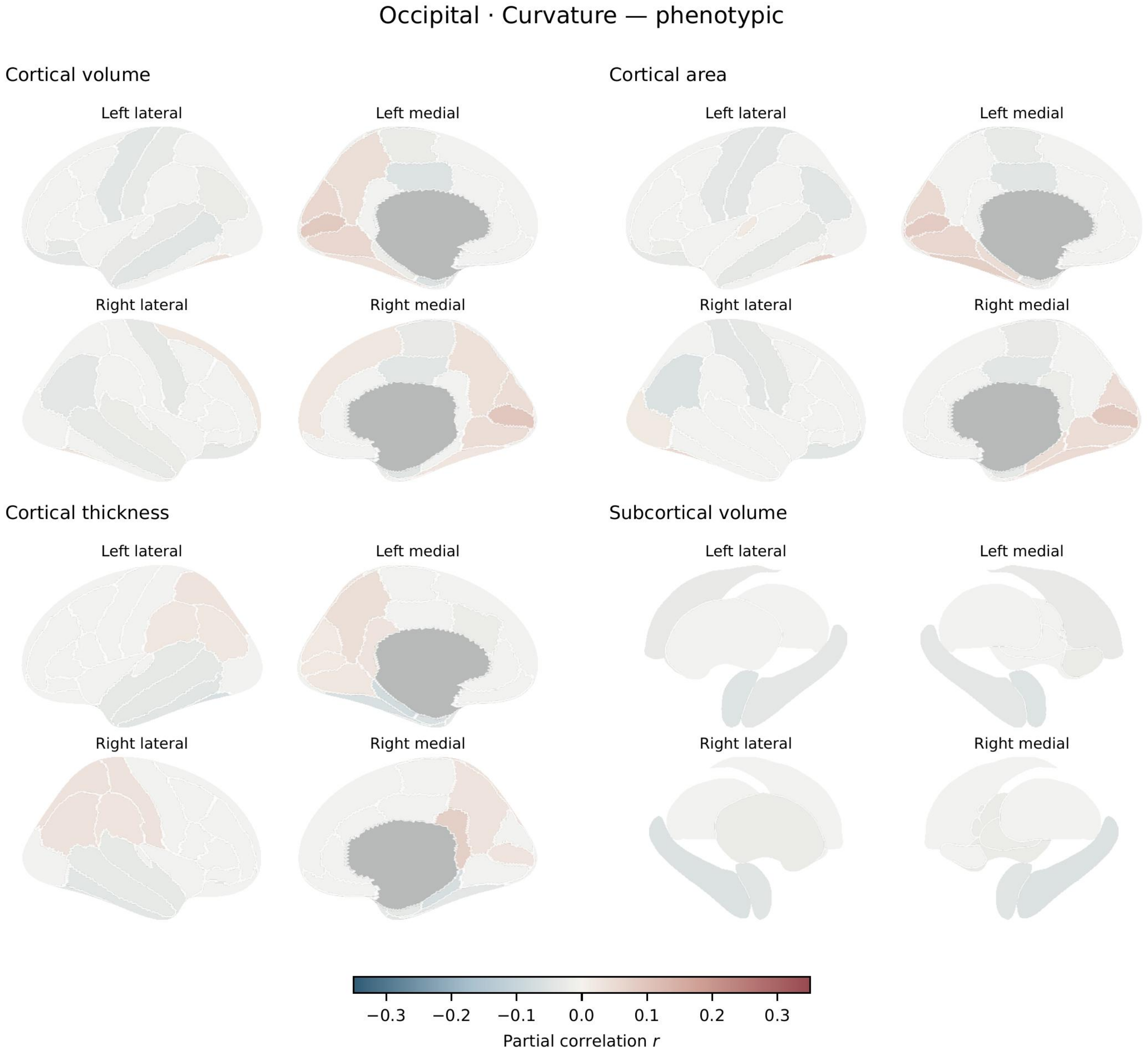


**Supplementary Fig. S57. Phenotypic brain associations with Occipital · Curvature.**
Colors show adjusted partial correlations for the calvarial trait named in the figure. Only Bonferroni-significant brain regions are colored; other regions are pale gray. White lines mark regional boundaries. Surface views are labeled; a common color scale is used across individual-trait maps.

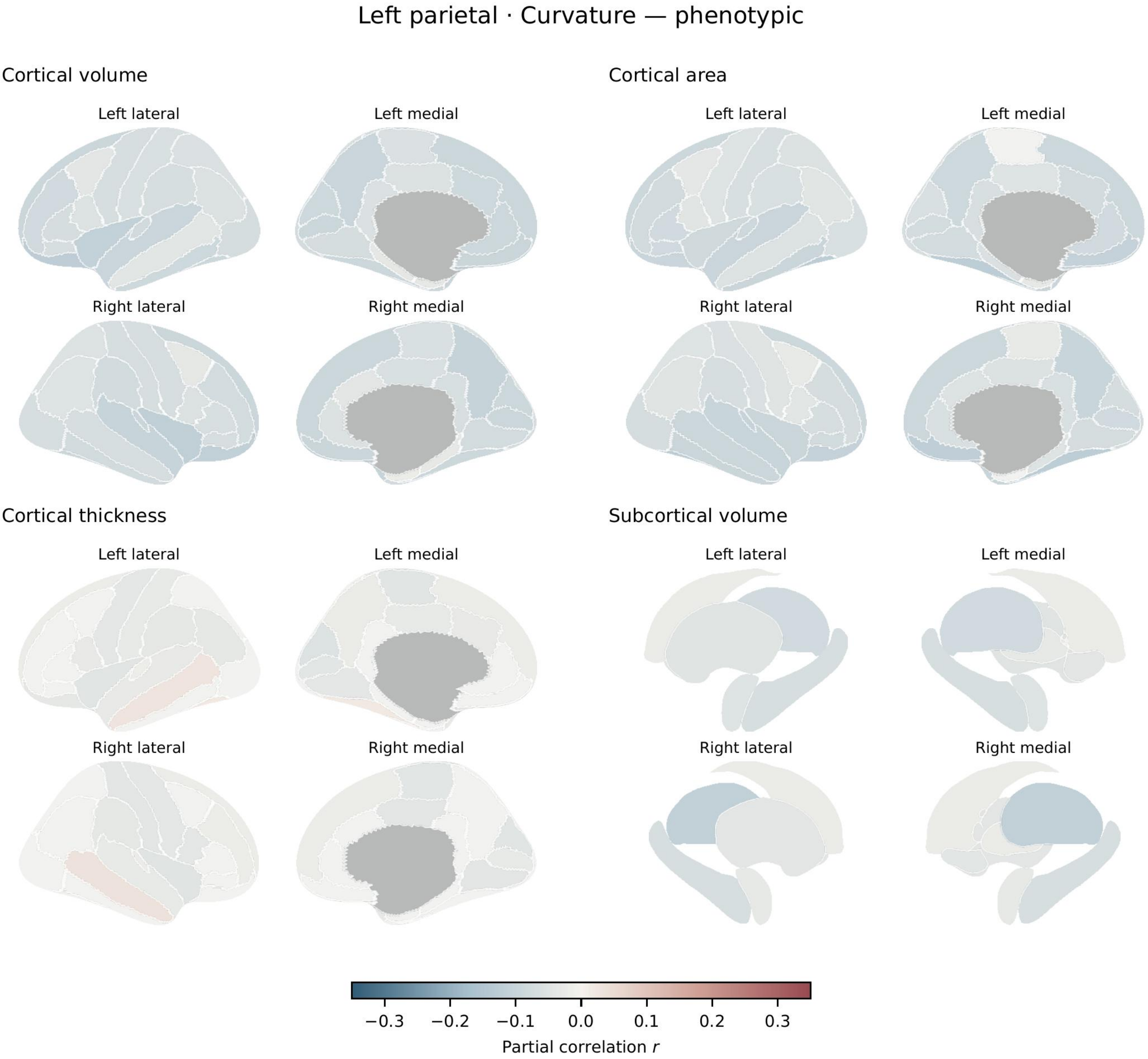


**Supplementary Fig. S58. Phenotypic brain associations with Left parietal · Curvature.**
Colors show adjusted partial correlations for the calvarial trait named in the figure. Only Bonferroni-significant brain regions are colored; other regions are pale gray. White lines mark regional boundaries. Surface views are labeled; a common color scale is used across individual-trait maps.

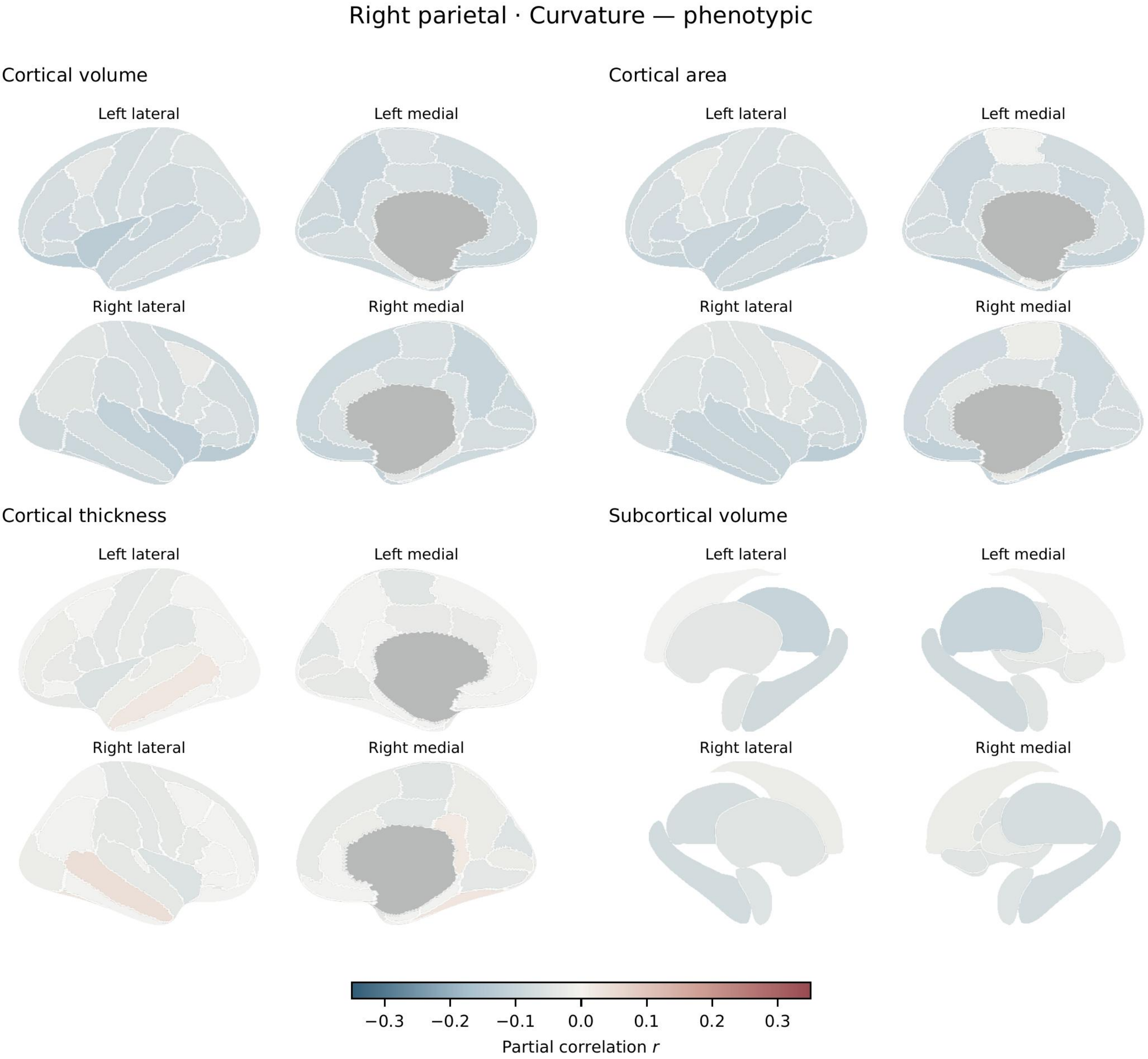


**Supplementary Fig. S59. Phenotypic brain associations with Right parietal · Curvature.**
Colors show adjusted partial correlations for the calvarial trait named in the figure. Only Bonferroni-significant brain regions are colored; other regions are pale gray. White lines mark regional boundaries. Surface views are labeled; a common color scale is used across individual-trait maps.

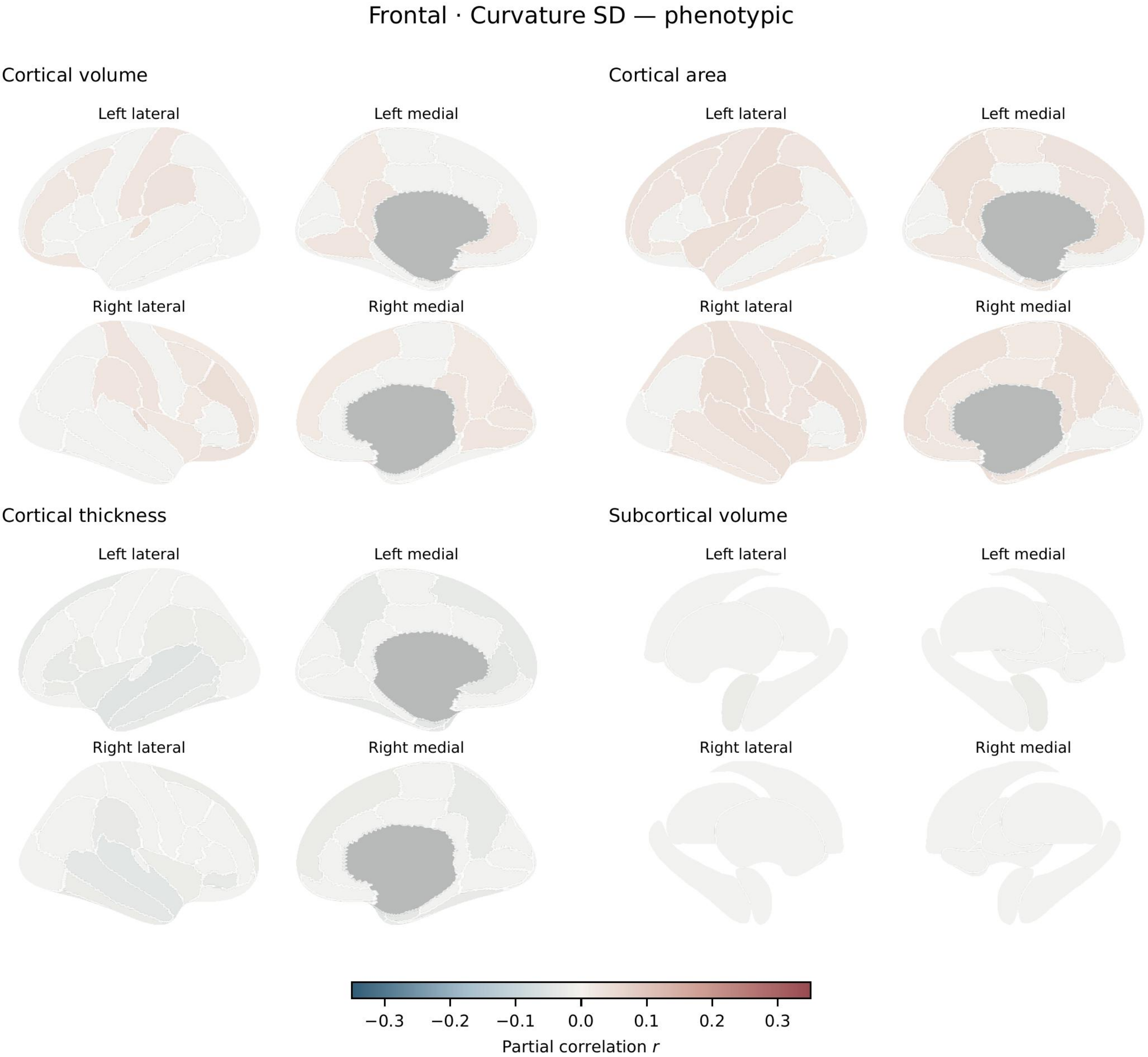



**Supplementary Fig. S60. Phenotypic brain associations with Frontal · Curvature SD.**
Colors show adjusted partial correlations for the calvarial trait named in the figure. Only Bonferroni-significant brain regions are colored; other regions are pale gray. White lines mark regional boundaries. Surface views are labeled; a common color scale is used across individual-trait maps.

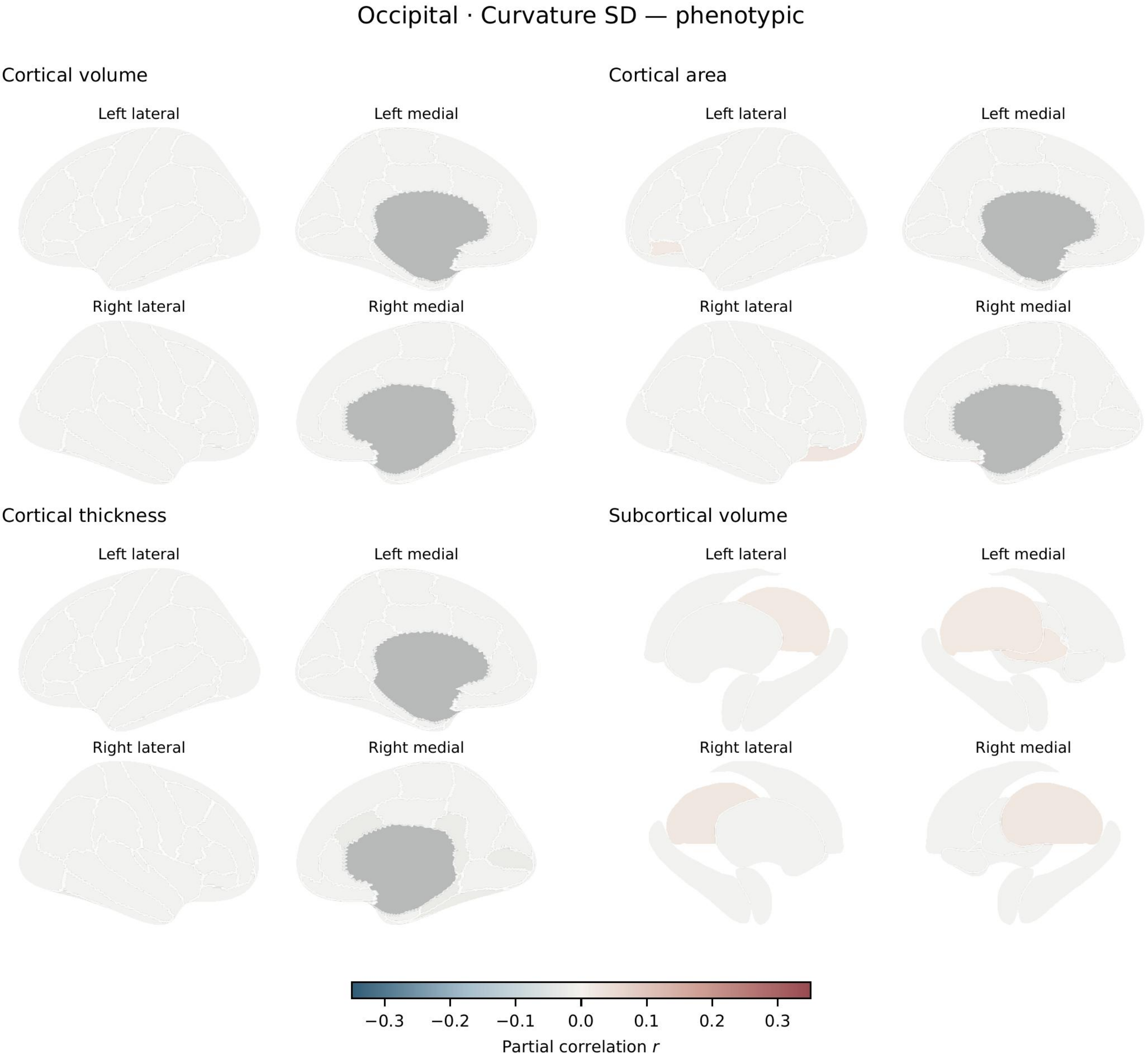


**Supplementary Fig. S61. Phenotypic brain associations with Occipital · Curvature SD.**
Colors show adjusted partial correlations for the calvarial trait named in the figure. Only Bonferroni-significant brain regions are colored; other regions are pale gray. White lines mark regional boundaries. Surface views are labeled; a common color scale is used across individual-trait maps.

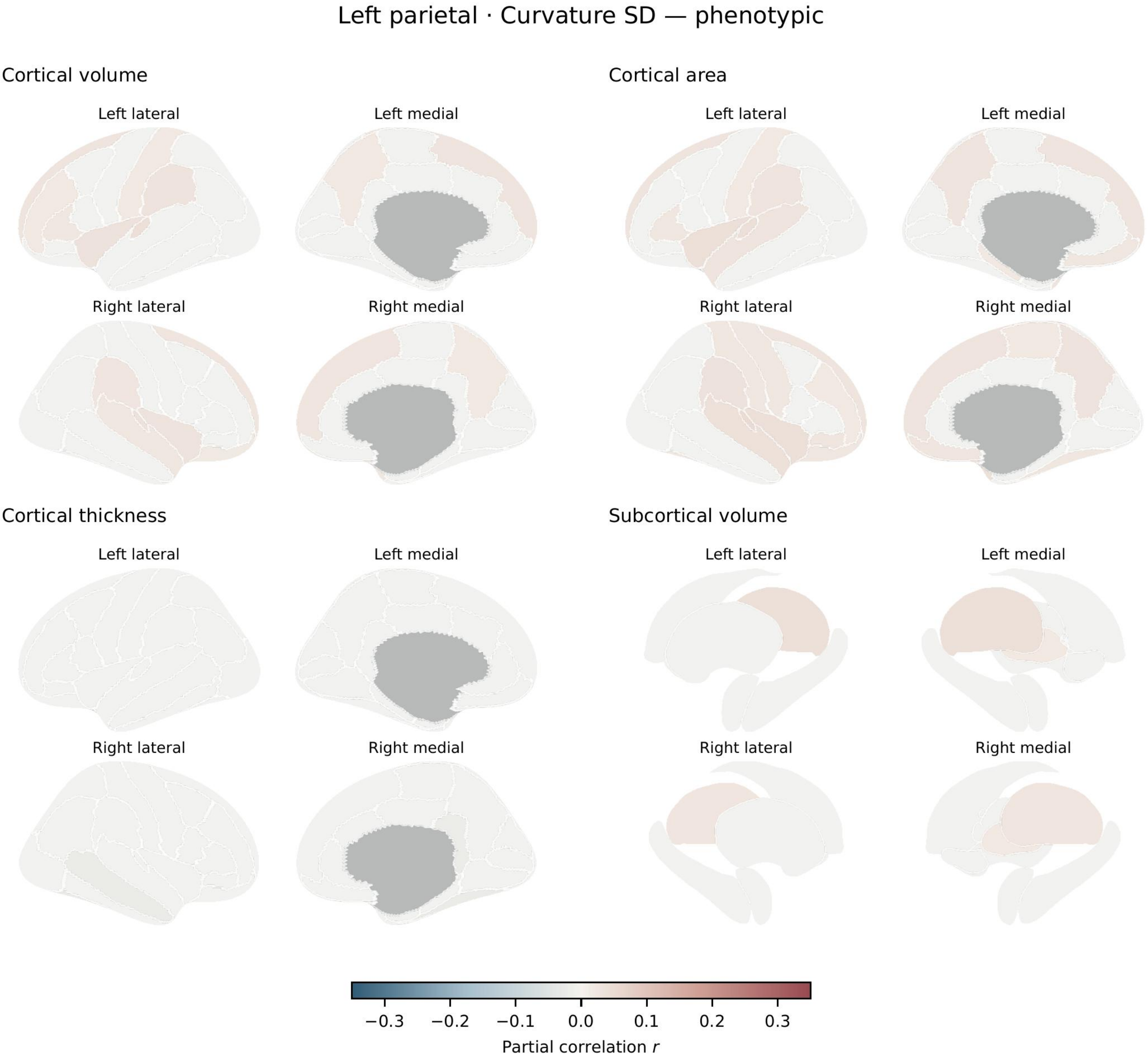


**Supplementary Fig. S62. Phenotypic brain associations with Left parietal · Curvature SD.**
Colors show adjusted partial correlations for the calvarial trait named in the figure. Only Bonferroni-significant brain regions are colored; other regions are pale gray. White lines mark regional boundaries. Surface views are labeled; a common color scale is used across individual-trait maps.

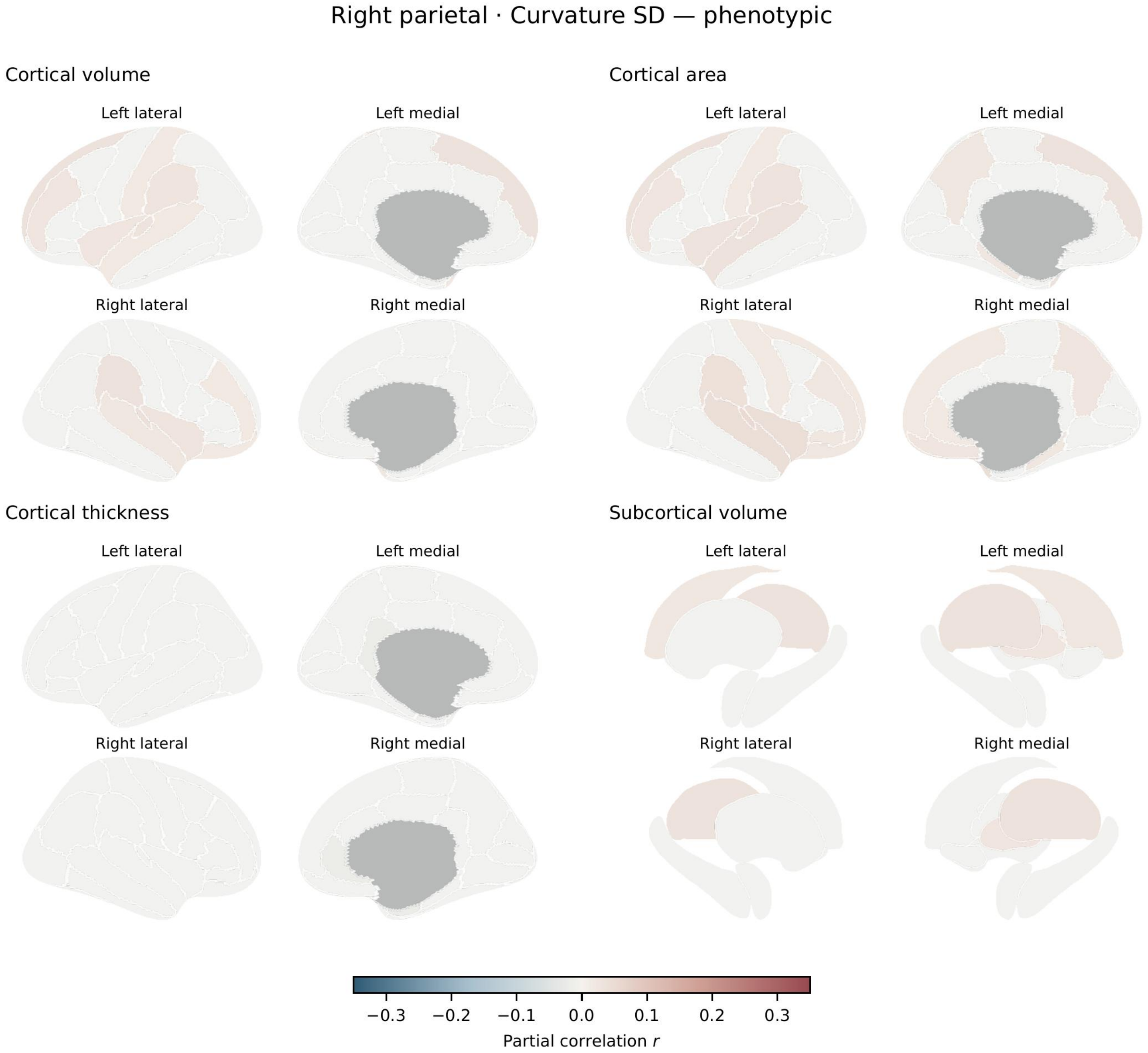


**Supplementary Fig. S63. Phenotypic brain associations with Right parietal · Curvature SD.**
Colors show adjusted partial correlations for the calvarial trait named in the figure. Only Bonferroni-significant brain regions are colored; other regions are pale gray. White lines mark regional boundaries. Surface views are labeled; a common color scale is used across individual-trait maps.

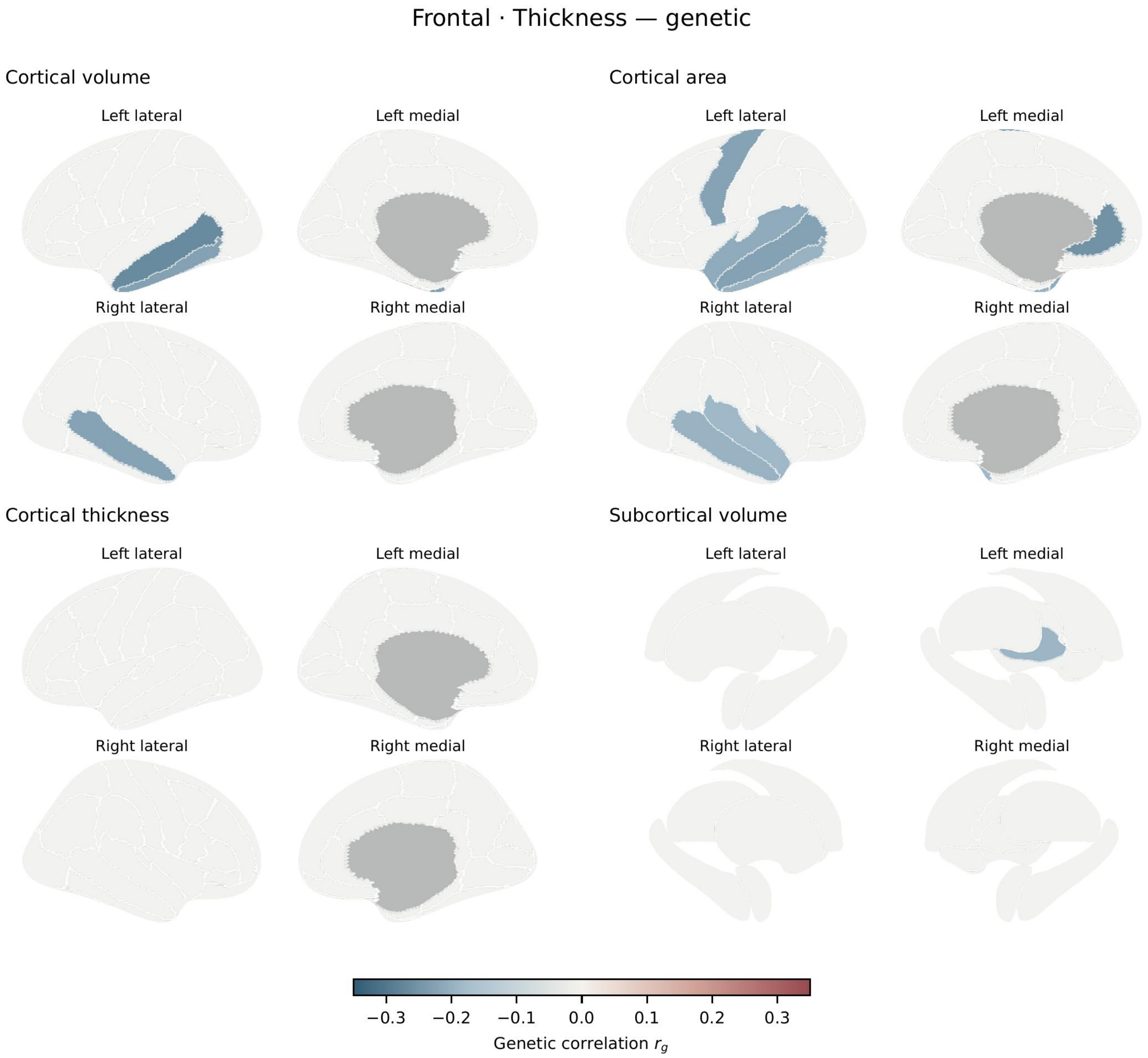


**Supplementary Fig. S64. Genetic brain associations with Frontal · Thickness.**
Colors show LDSC genetic correlations for the calvarial trait named in the figure. Only Bonferroni-significant brain regions are colored; other regions are pale gray. White lines mark regional boundaries. Surface views are labeled; a common color scale is used across individual-trait maps.

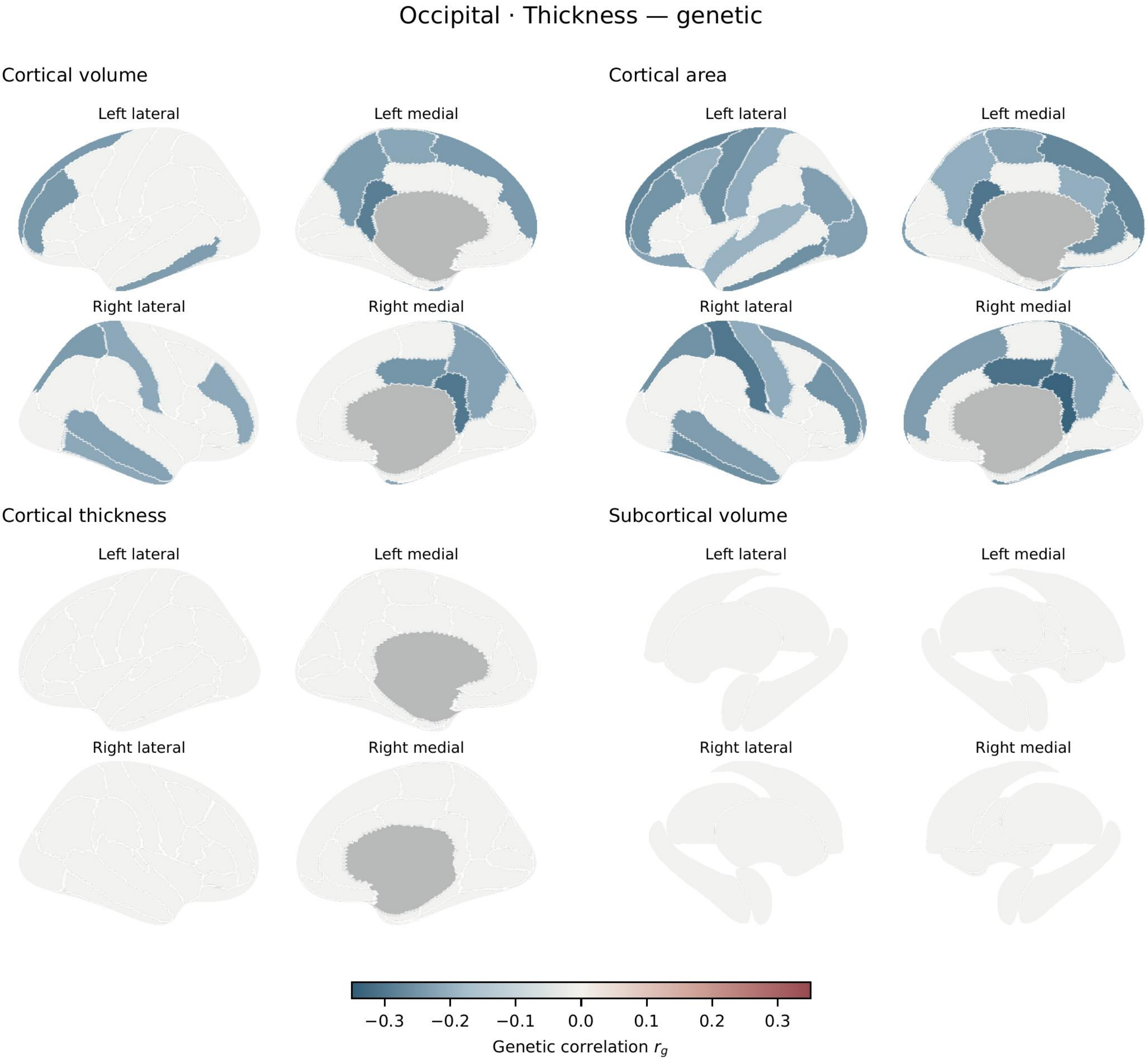



**Supplementary Fig. S65. Genetic brain associations with Occipital · Thickness.**
Colors show LDSC genetic correlations for the calvarial trait named in the figure. Only Bonferroni-significant brain regions are colored; other regions are pale gray. White lines mark regional boundaries. Surface views are labeled; a common color scale is used across individual-trait maps.

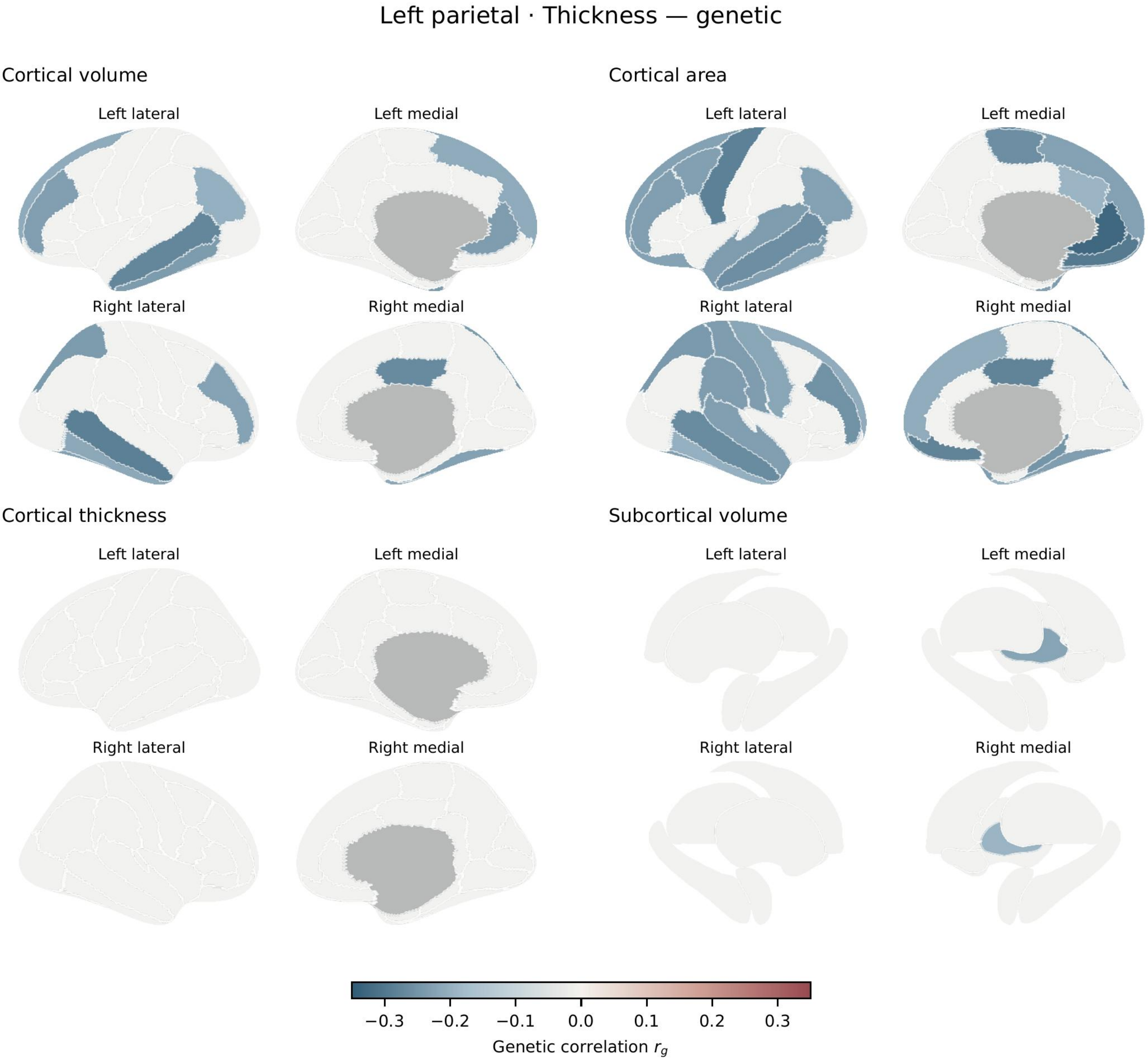


**Supplementary Fig. S66. Genetic brain associations with Left parietal · Thickness.**
Colors show LDSC genetic correlations for the calvarial trait named in the figure. Only Bonferroni-significant brain regions are colored; other regions are pale gray. White lines mark regional boundaries. Surface views are labeled; a common color scale is used across individual-trait maps.

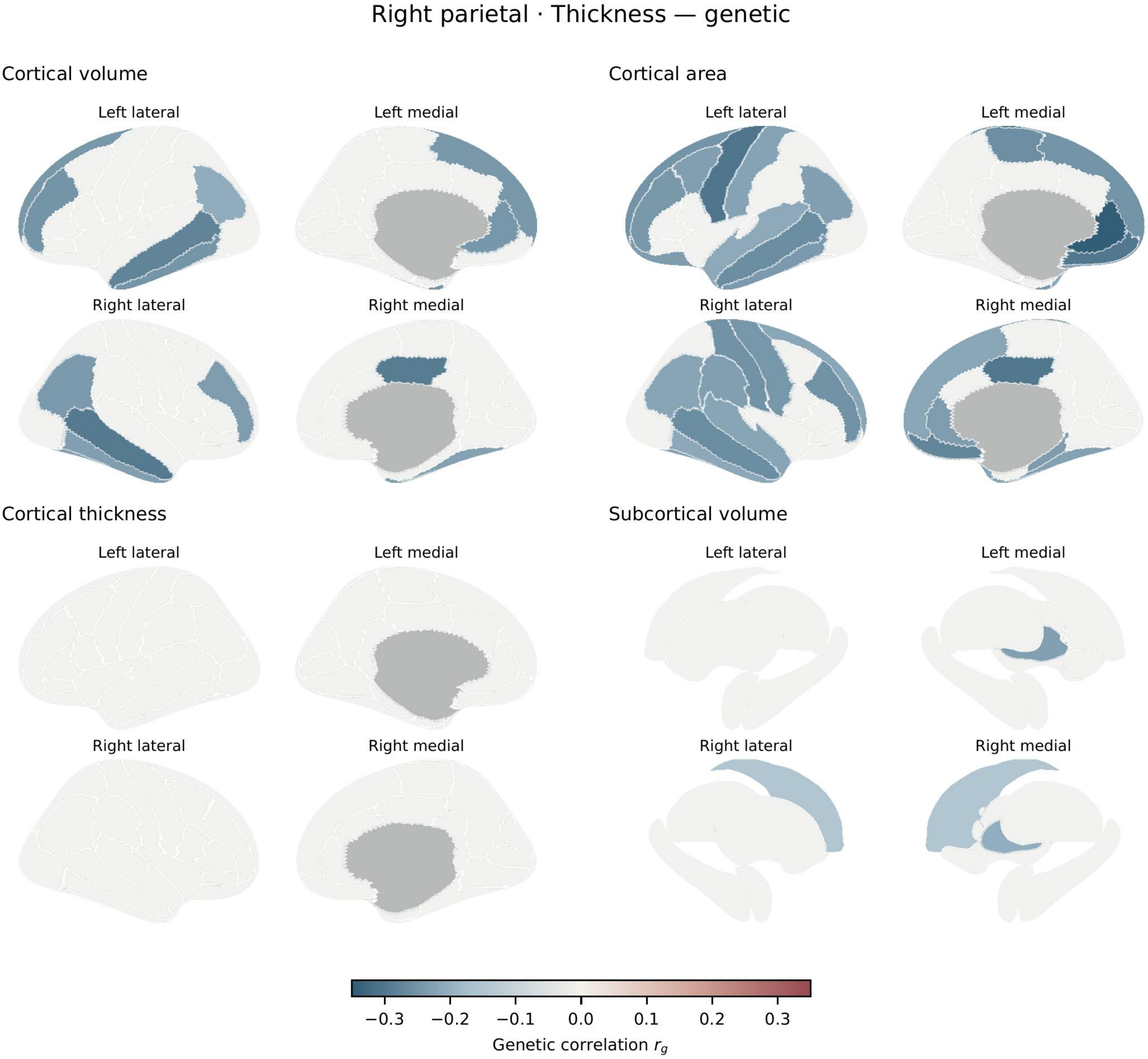


**Supplementary Fig. S67. Genetic brain associations with Right parietal · Thickness.**
Colors show LDSC genetic correlations for the calvarial trait named in the figure. Only Bonferroni-significant brain regions are colored; other regions are pale gray. White lines mark regional boundaries. Surface views are labeled; a common color scale is used across individual-trait maps.

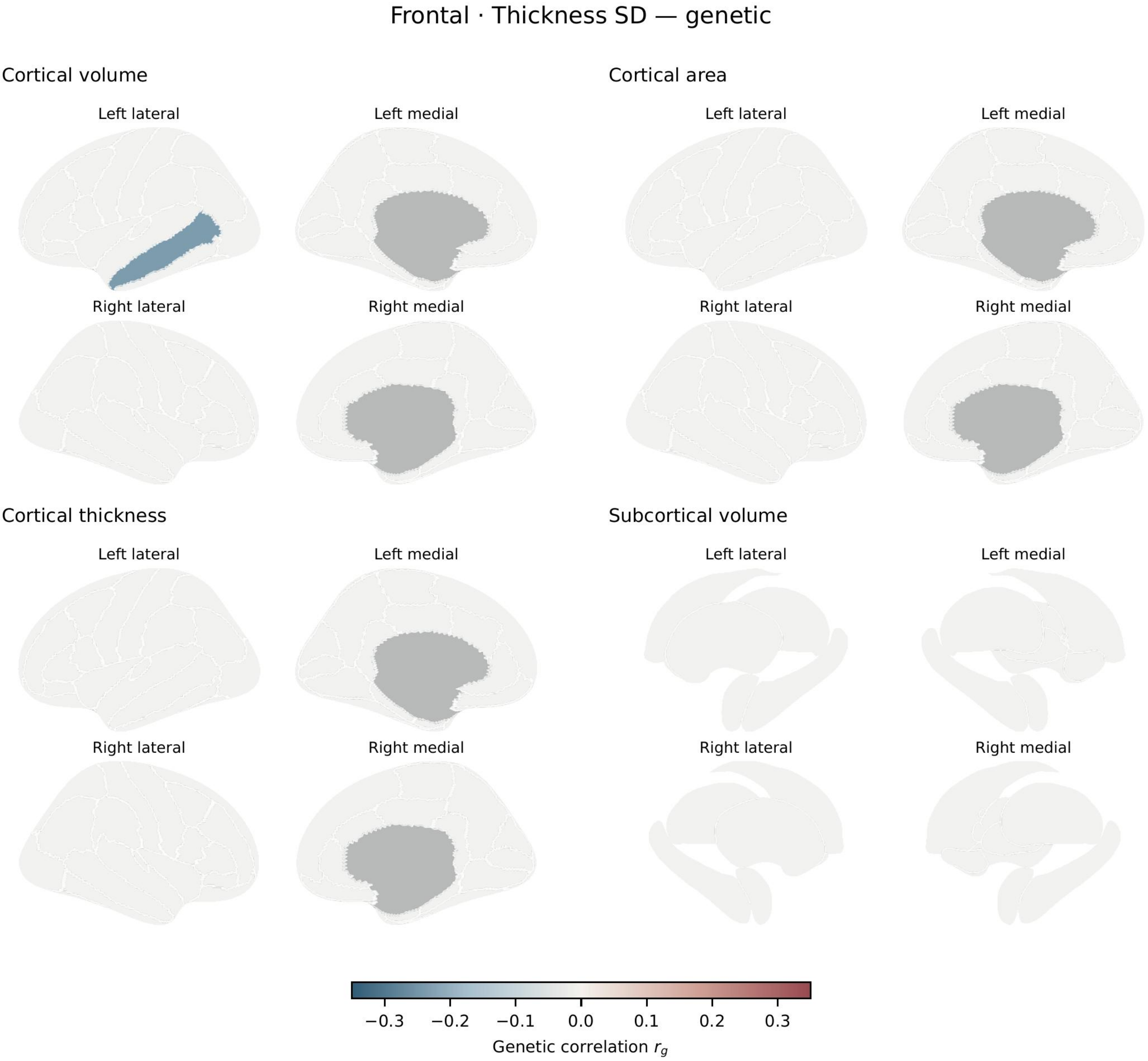


**Supplementary Fig. S68. Genetic brain associations with Frontal · Thickness SD.**
Colors show LDSC genetic correlations for the calvarial trait named in the figure. Only Bonferroni-significant brain regions are colored; other regions are pale gray. White lines mark regional boundaries. Surface views are labeled; a common color scale is used across individual-trait maps.

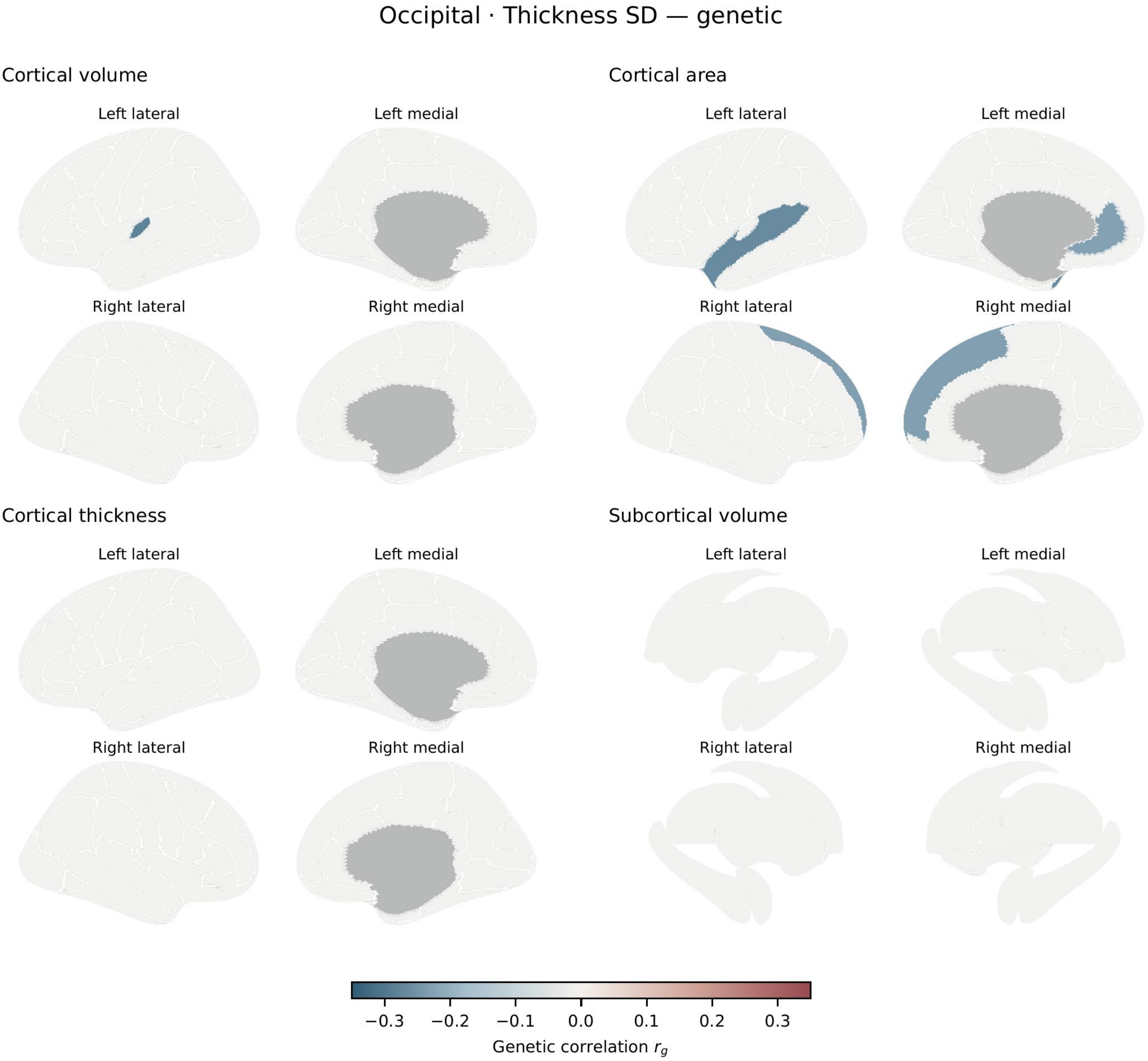


**Supplementary Fig. S69. Genetic brain associations with Occipital · Thickness SD.**
Colors show LDSC genetic correlations for the calvarial trait named in the figure. Only Bonferroni-significant brain regions are colored; other regions are pale gray. White lines mark regional boundaries. Surface views are labeled; a common color scale is used across individual-trait maps.

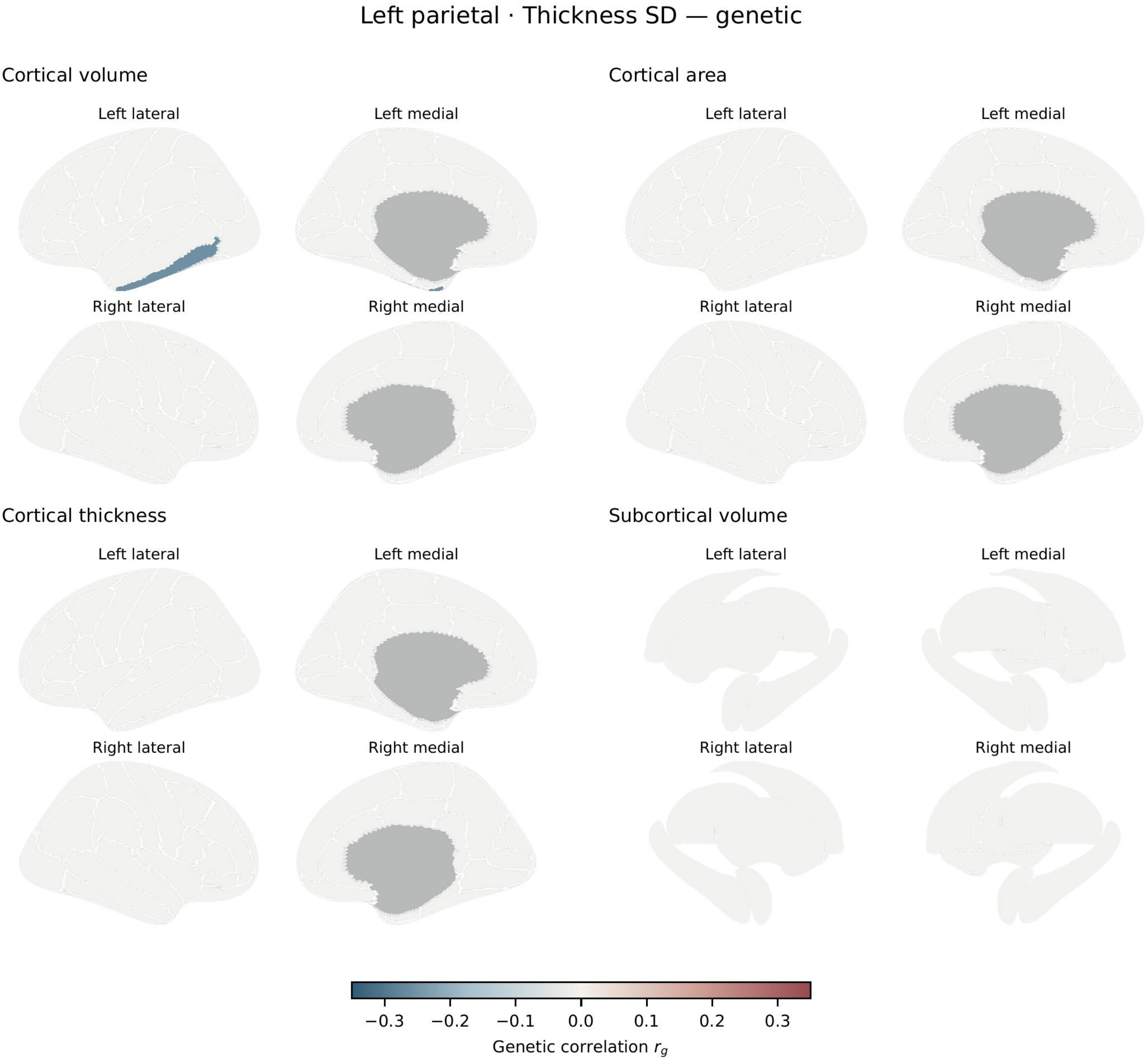


**Supplementary Fig. S70. Genetic brain associations with Left parietal · Thickness SD.**
Colors show LDSC genetic correlations for the calvarial trait named in the figure. Only Bonferroni-significant brain regions are colored; other regions are pale gray. White lines mark regional boundaries. Surface views are labeled; a common color scale is used across individual-trait maps.

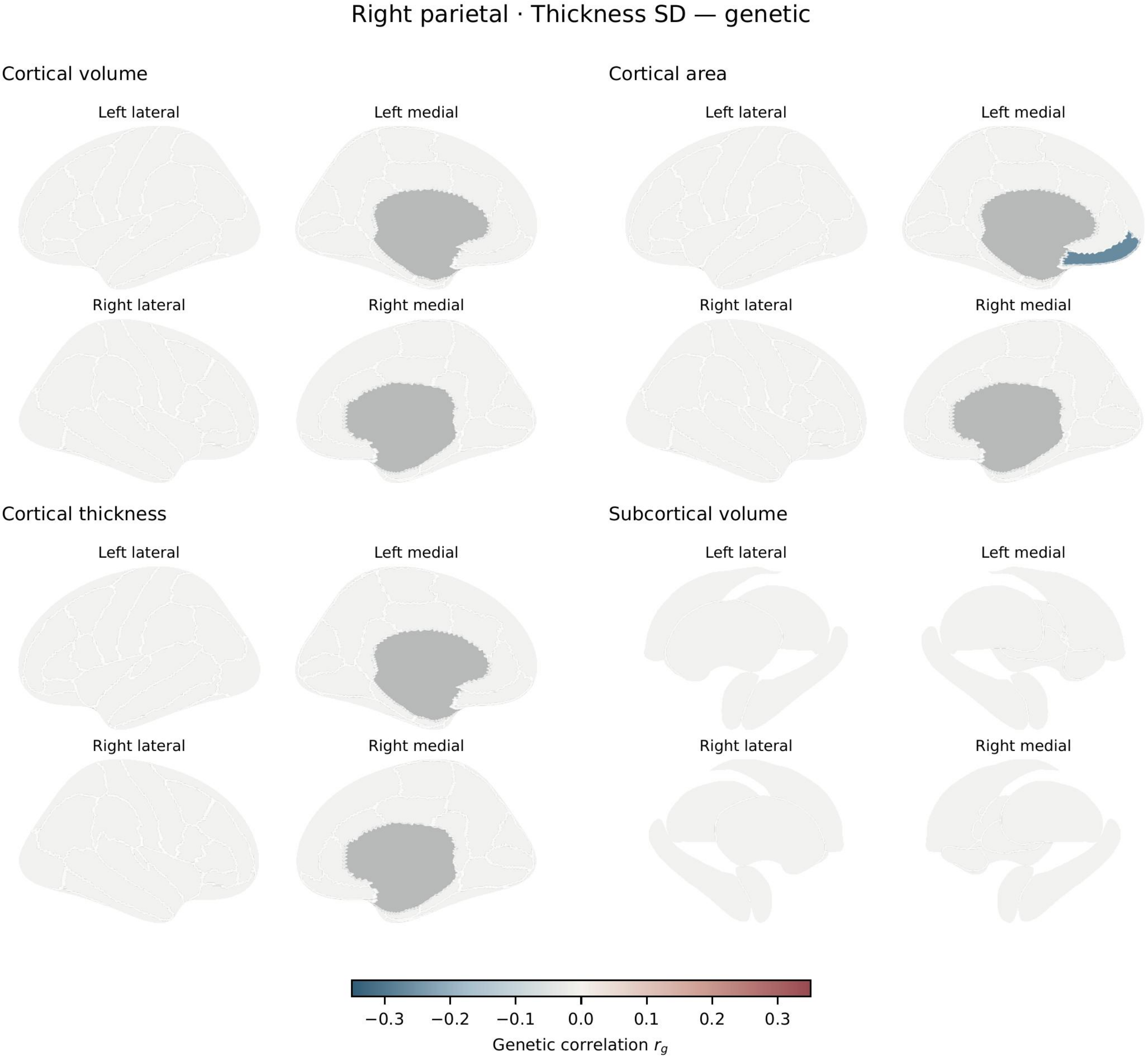


**Supplementary Fig. S71. Genetic brain associations with Right parietal · Thickness SD.**
Colors show LDSC genetic correlations for the calvarial trait named in the figure. Only Bonferroni-significant brain regions are colored; other regions are pale gray. White lines mark regional boundaries. Surface views are labeled; a common color scale is used across individual-trait maps.

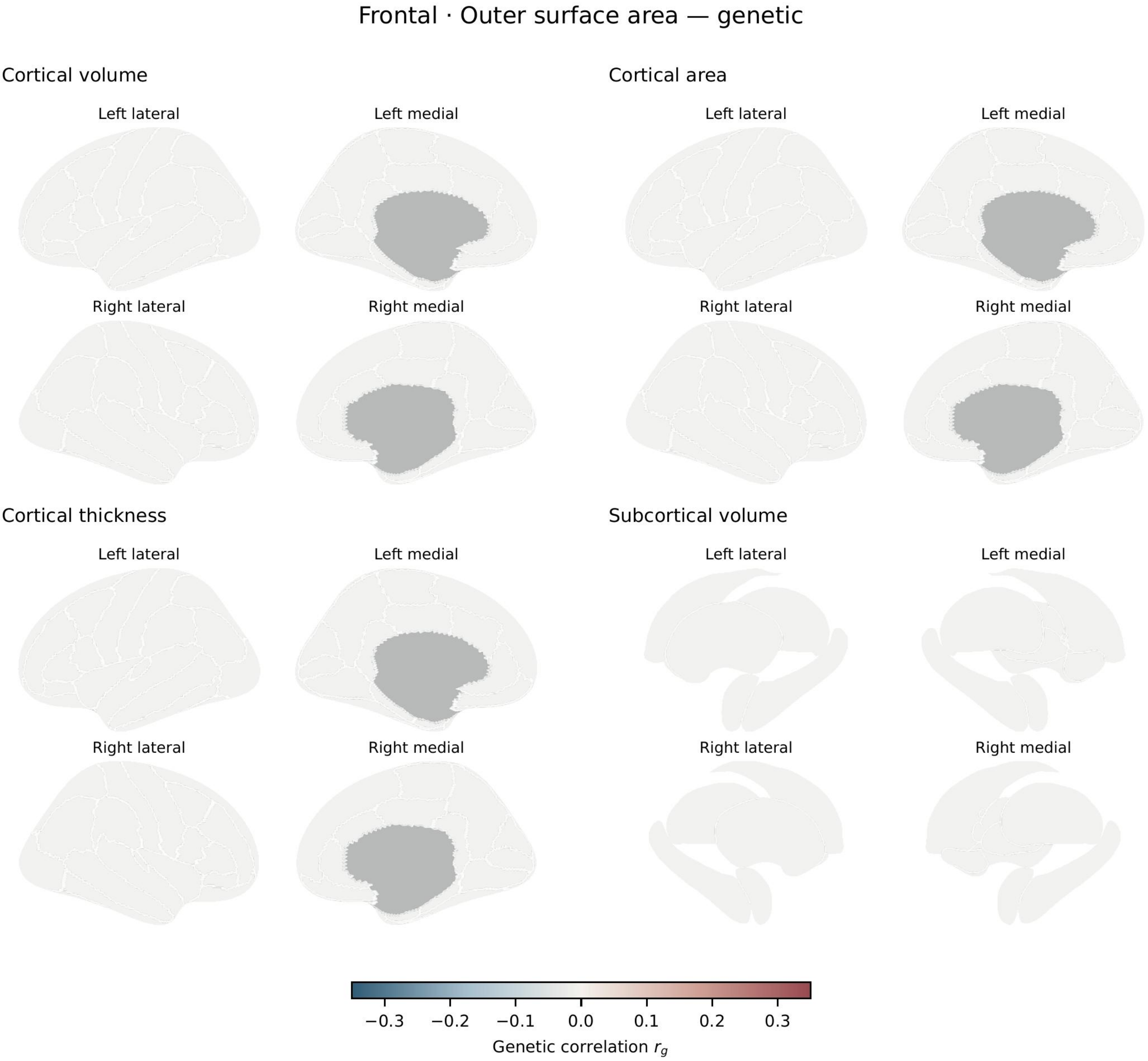


**Supplementary Fig. S72. Genetic brain associations with Frontal · Outer surface area.**
Colors show LDSC genetic correlations for the calvarial trait named in the figure. Only Bonferroni-significant brain regions are colored; other regions are pale gray. White lines mark regional boundaries. Surface views are labeled; a common color scale is used across individual-trait maps.

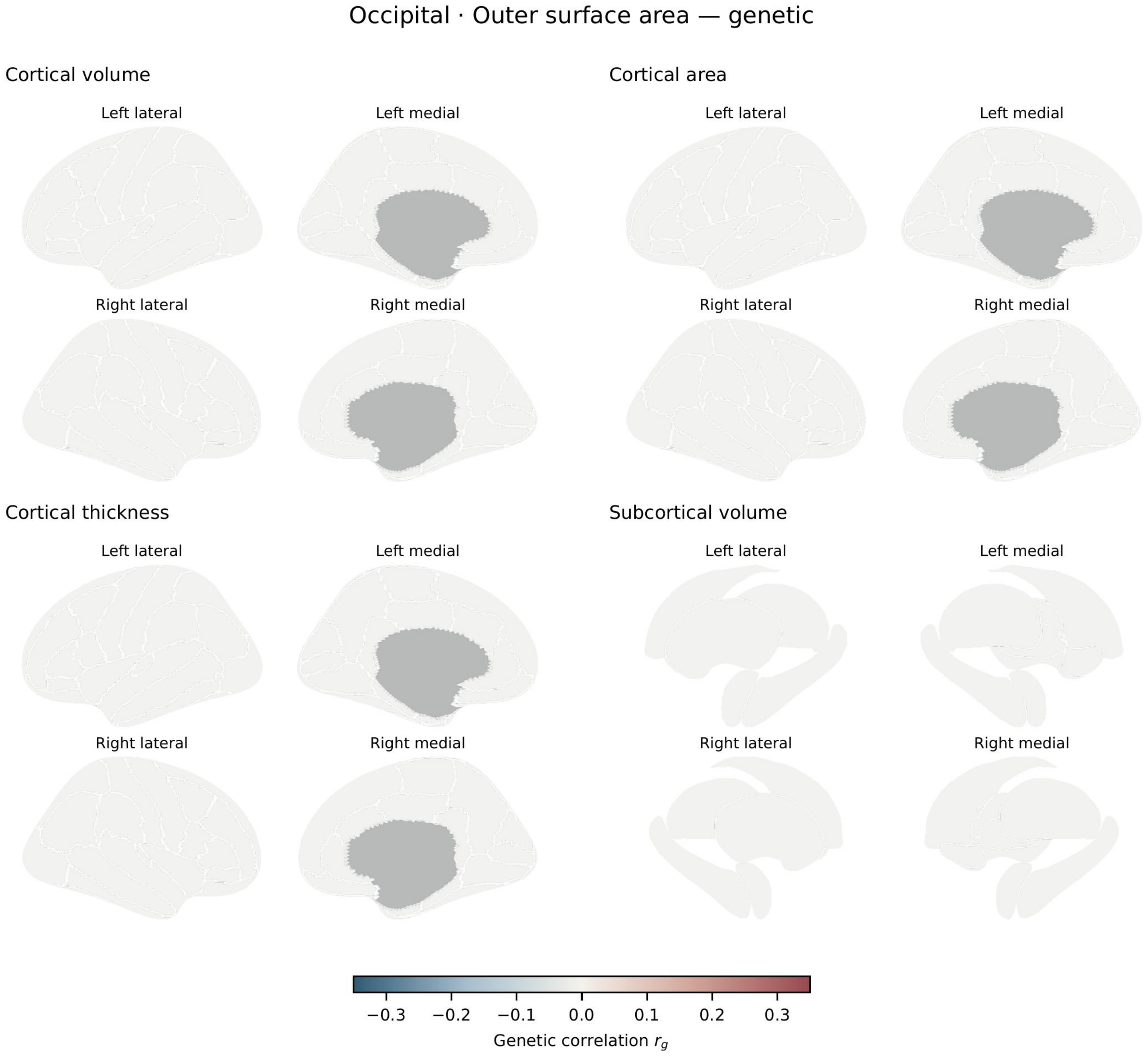


**Supplementary Fig. S73. Genetic brain associations with Occipital · Outer surface area.**
Colors show LDSC genetic correlations for the calvarial trait named in the figure. Only Bonferroni-significant brain regions are colored; other regions are pale gray. White lines mark regional boundaries. Surface views are labeled; a common color scale is used across individual-trait maps.

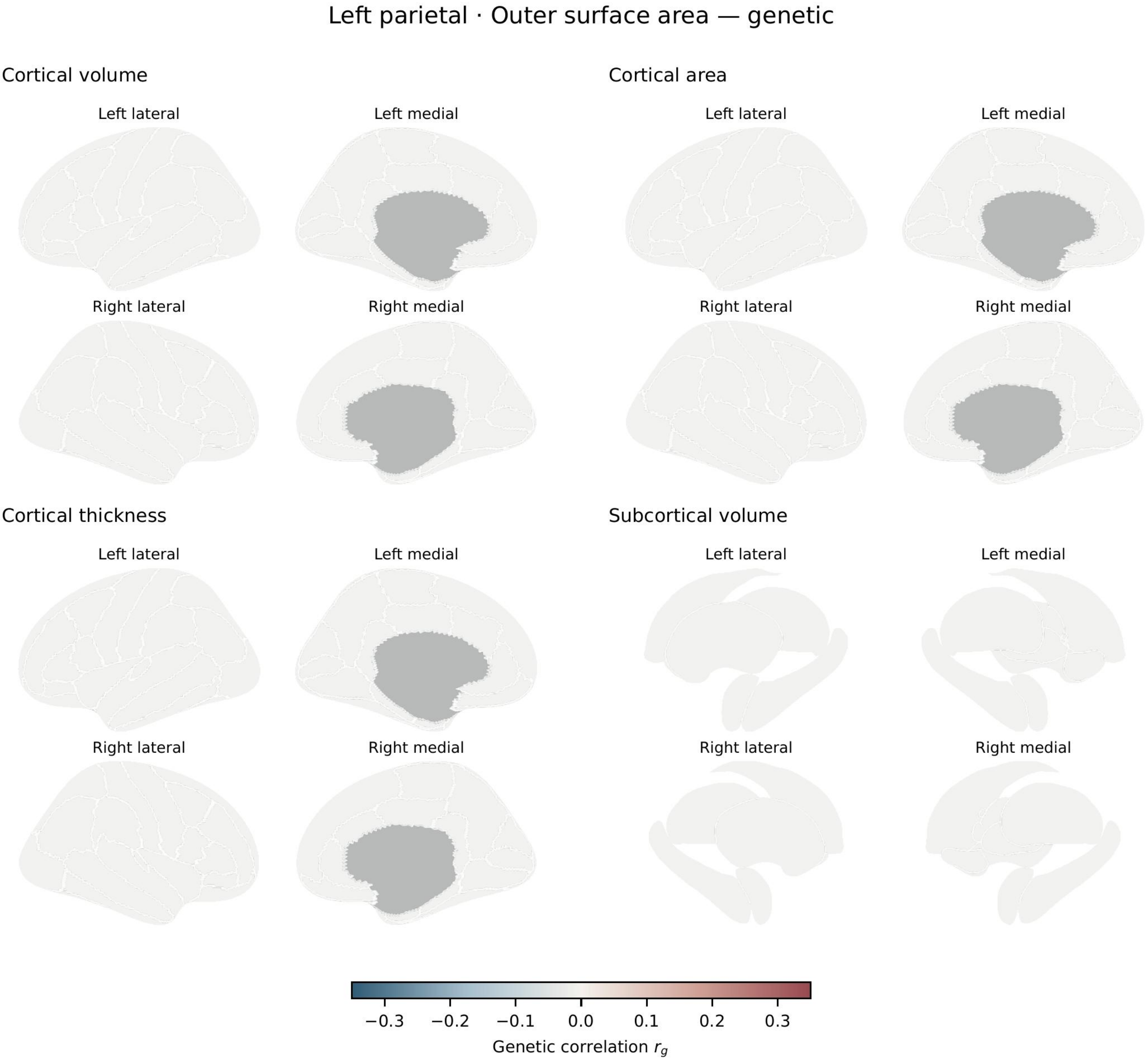


**Supplementary Fig. S74. Genetic brain associations with Left parietal · Outer surface area.**
Colors show LDSC genetic correlations for the calvarial trait named in the figure. Only Bonferroni-significant brain regions are colored; other regions are pale gray. White lines mark regional boundaries. Surface views are labeled; a common color scale is used across individual-trait maps.

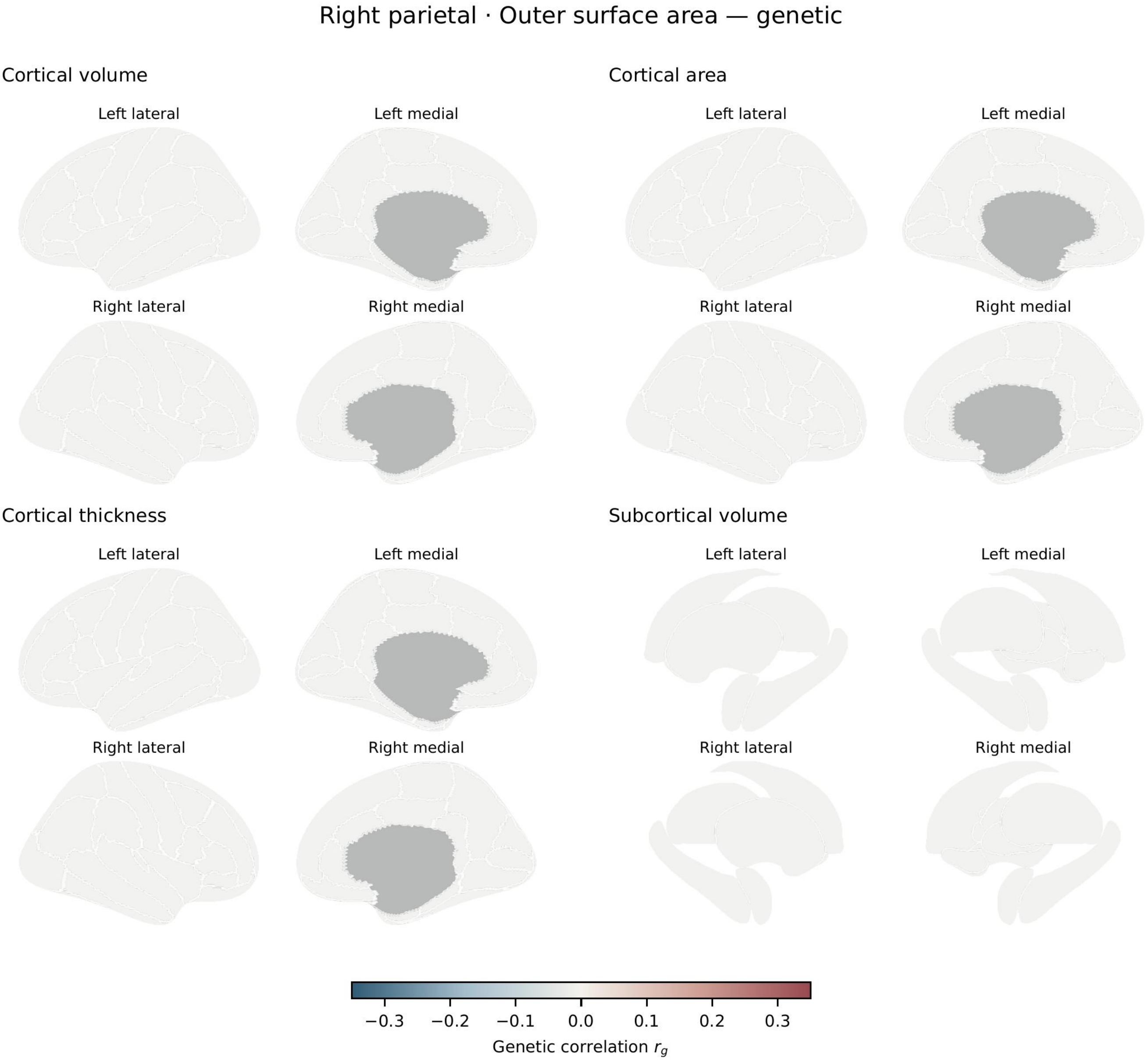


**Supplementary Fig. S75. Genetic brain associations with Right parietal · Outer surface area.**
Colors show LDSC genetic correlations for the calvarial trait named in the figure. Only Bonferroni-significant brain regions are colored; other regions are pale gray. White lines mark regional boundaries. Surface views are labeled; a common color scale is used across individual-trait maps.

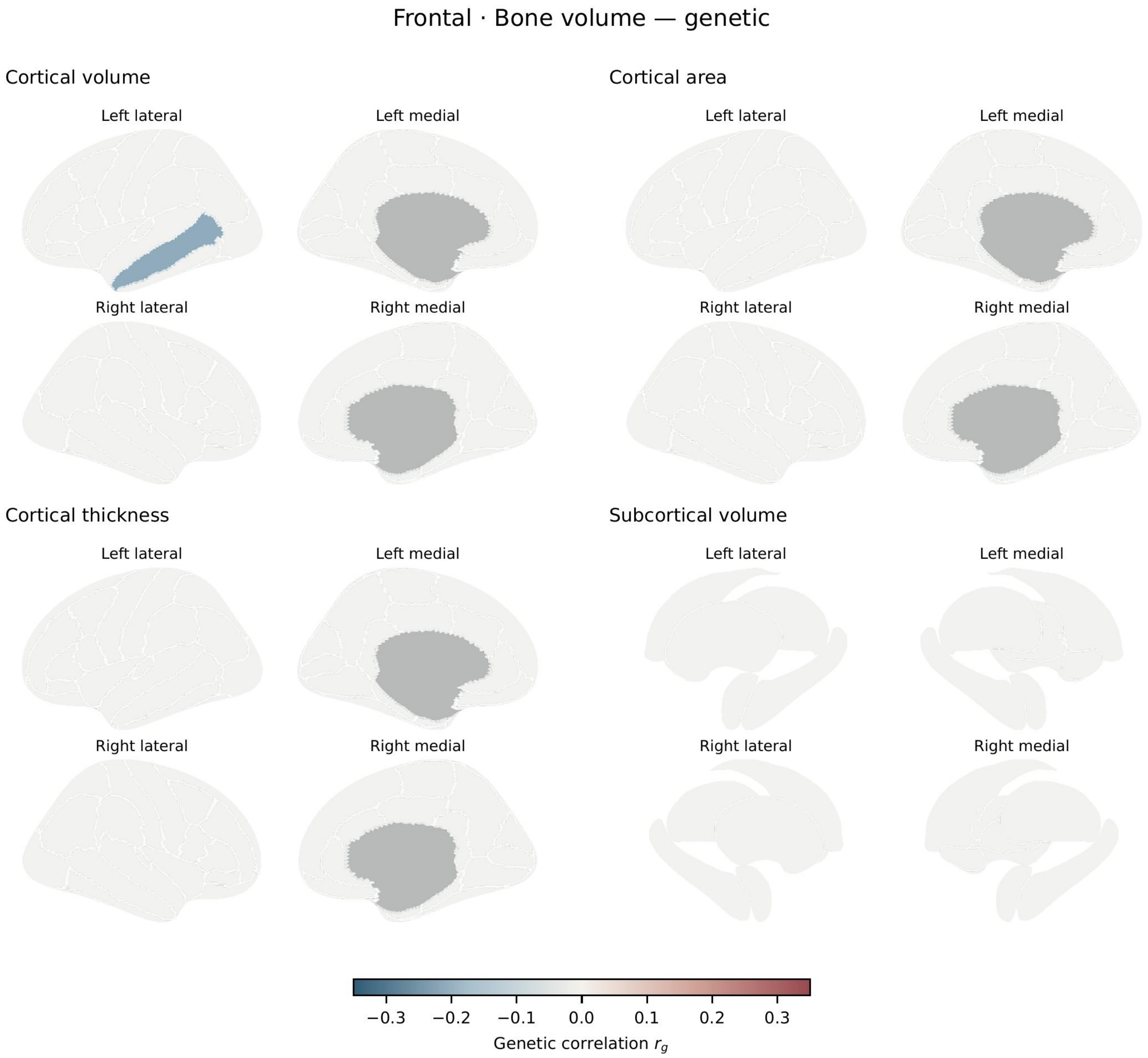


**Supplementary Fig. S76. Genetic brain associations with Frontal · Bone volume.**
Colors show LDSC genetic correlations for the calvarial trait named in the figure. Only Bonferroni-significant brain regions are colored; other regions are pale gray. White lines mark regional boundaries. Surface views are labeled; a common color scale is used across individual-trait maps.

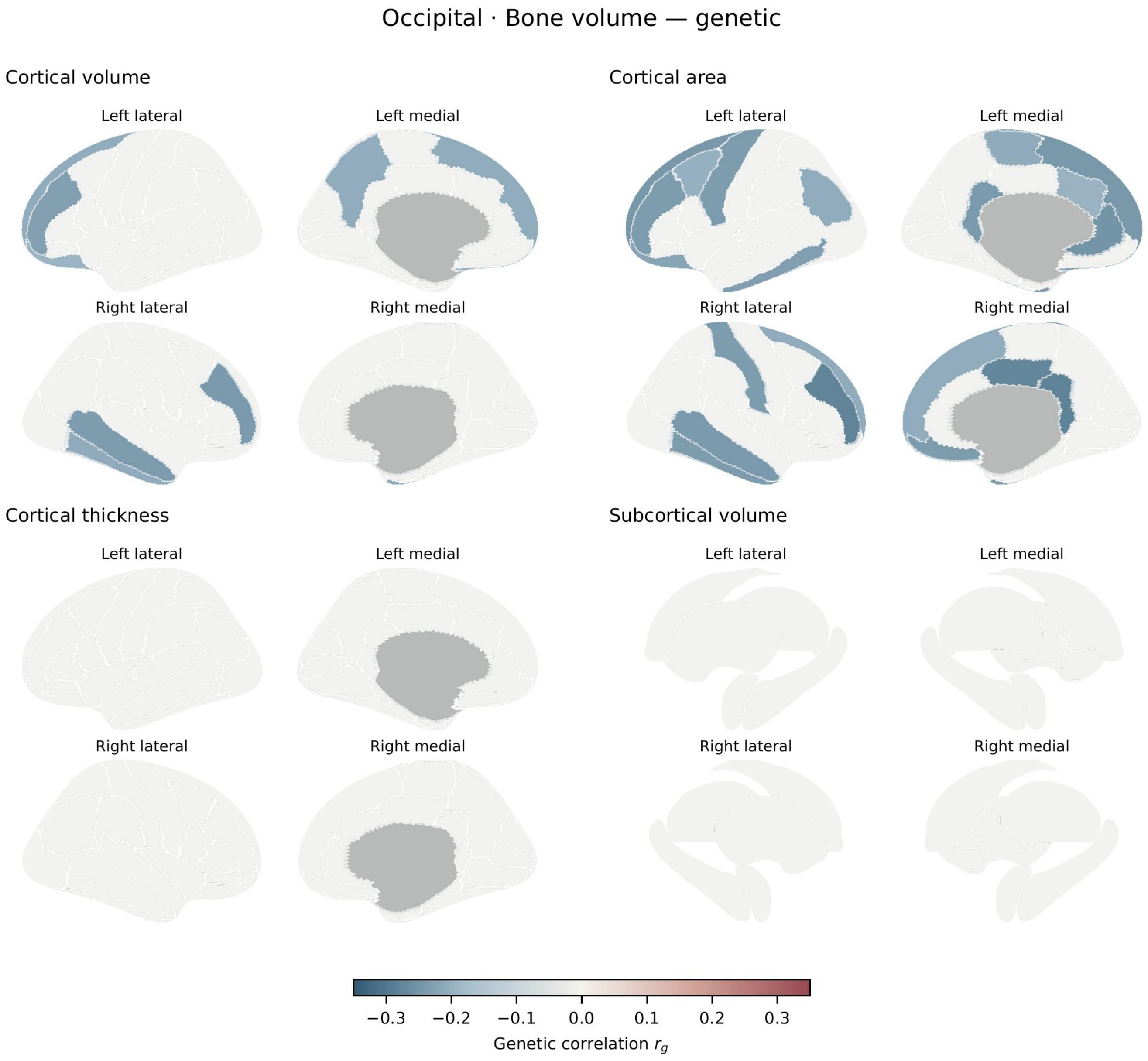


**Supplementary Fig. S77. Genetic brain associations with Occipital · Bone volume.**
Colors show LDSC genetic correlations for the calvarial trait named in the figure. Only Bonferroni-significant brain regions are colored; other regions are pale gray. White lines mark regional boundaries. Surface views are labeled; a common color scale is used across individual-trait maps.

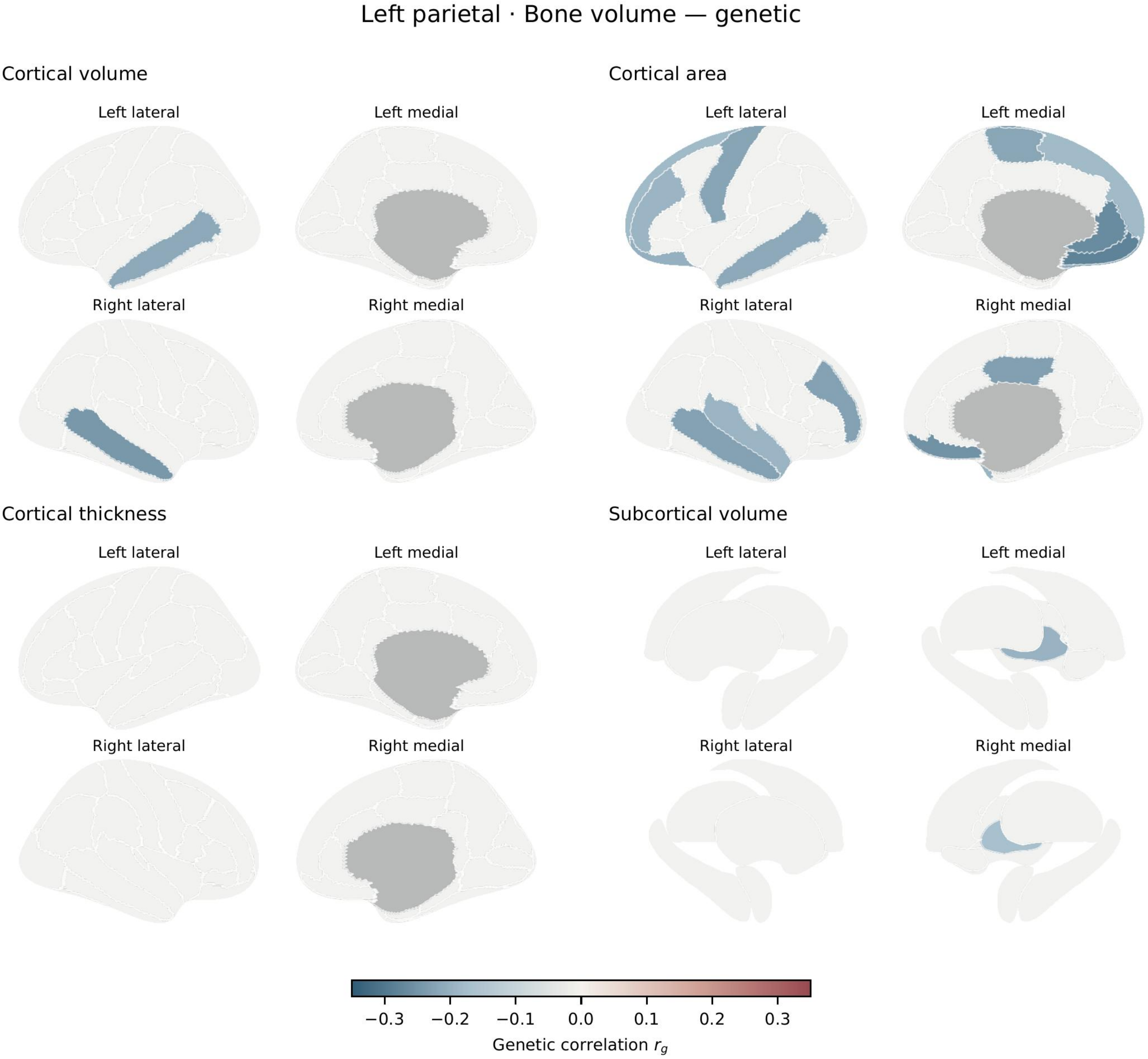


**Supplementary Fig. S78. Genetic brain associations with Left parietal · Bone volume.**
Colors show LDSC genetic correlations for the calvarial trait named in the figure. Only Bonferroni-significant brain regions are colored; other regions are pale gray. White lines mark regional boundaries. Surface views are labeled; a common color scale is used across individual-trait maps.

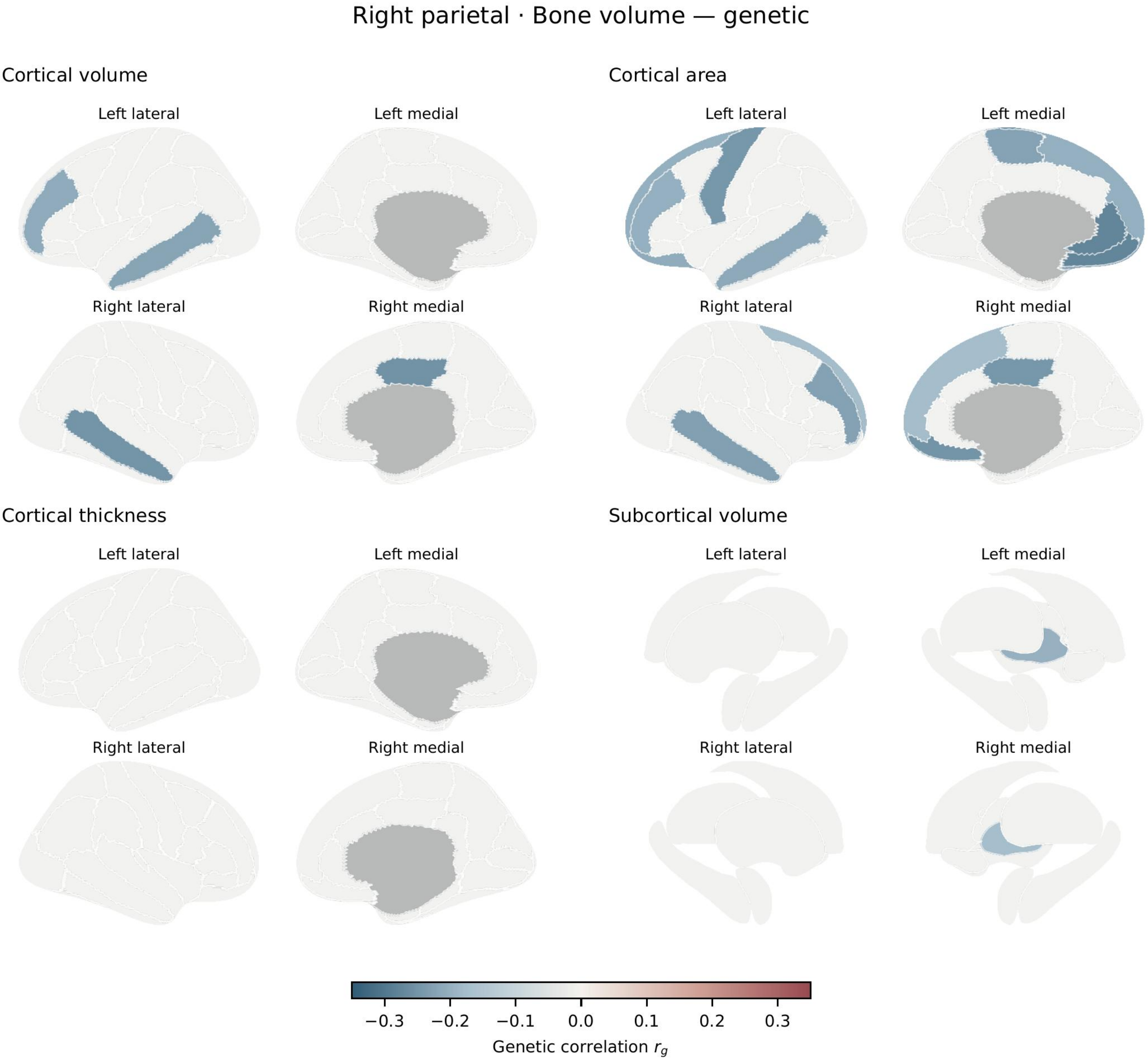


**Supplementary Fig. S79. Genetic brain associations with Right parietal · Bone volume.**
Colors show LDSC genetic correlations for the calvarial trait named in the figure. Only Bonferroni-significant brain regions are colored; other regions are pale gray. White lines mark regional boundaries. Surface views are labeled; a common color scale is used across individual-trait maps.

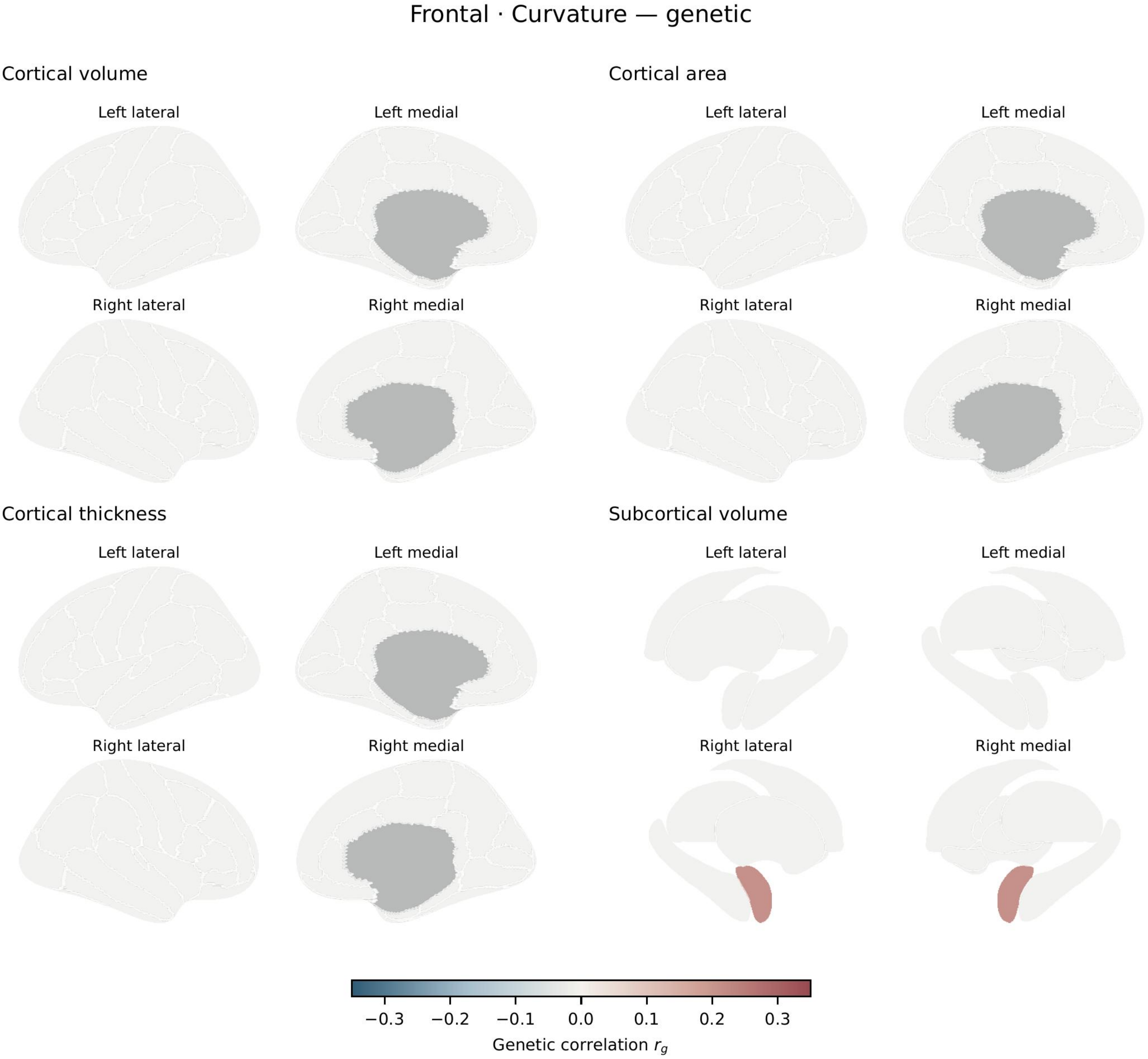



**Supplementary Fig. S80. Genetic brain associations with Frontal · Curvature.**
Colors show LDSC genetic correlations for the calvarial trait named in the figure. Only Bonferroni-significant brain regions are colored; other regions are pale gray. White lines mark regional boundaries. Surface views are labeled; a common color scale is used across individual-trait maps.

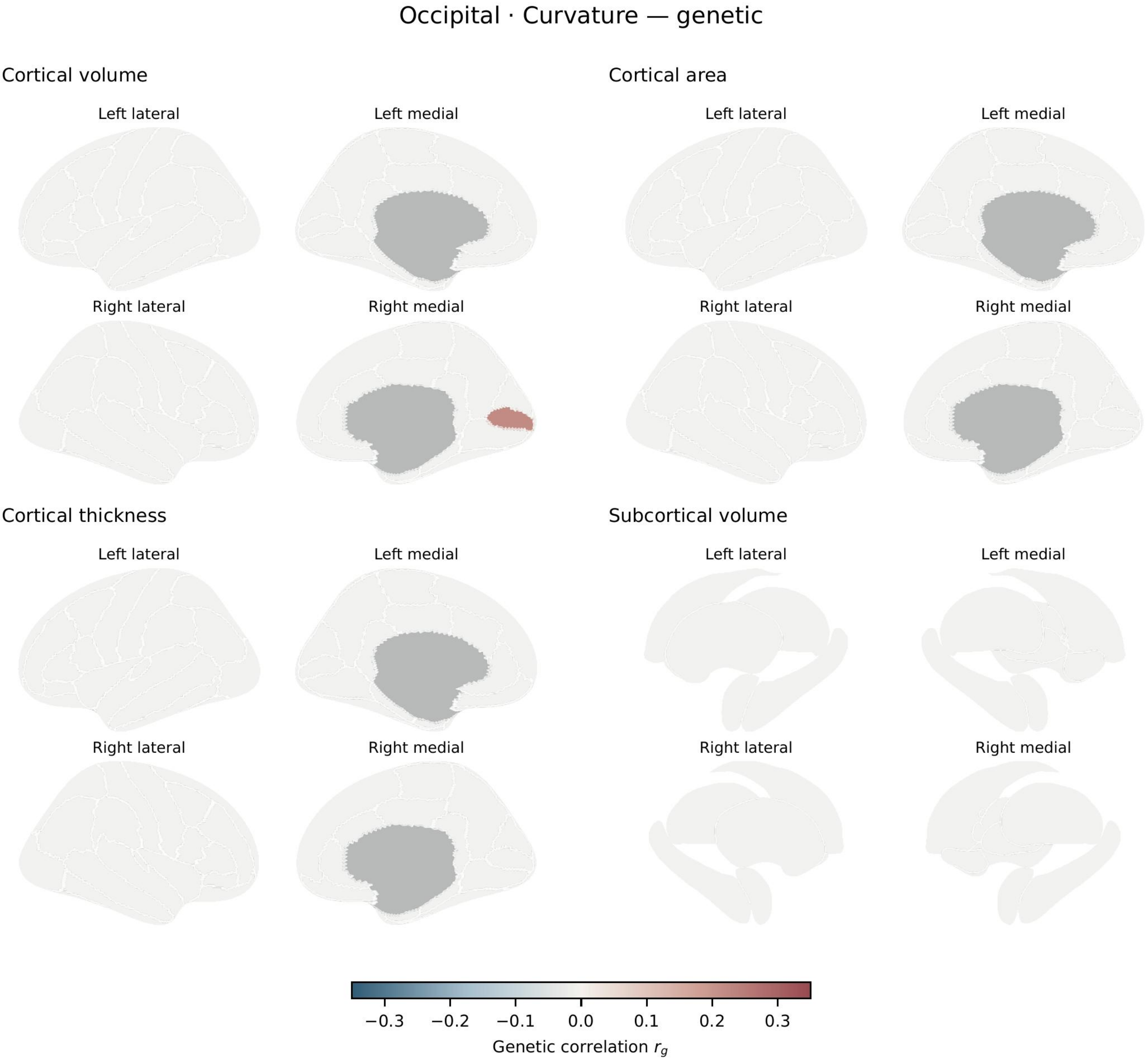


**Supplementary Fig. S81. Genetic brain associations with Occipital · Curvature.**
Colors show LDSC genetic correlations for the calvarial trait named in the figure. Only Bonferroni-significant brain regions are colored; other regions are pale gray. White lines mark regional boundaries. Surface views are labeled; a common color scale is used across individual-trait maps.

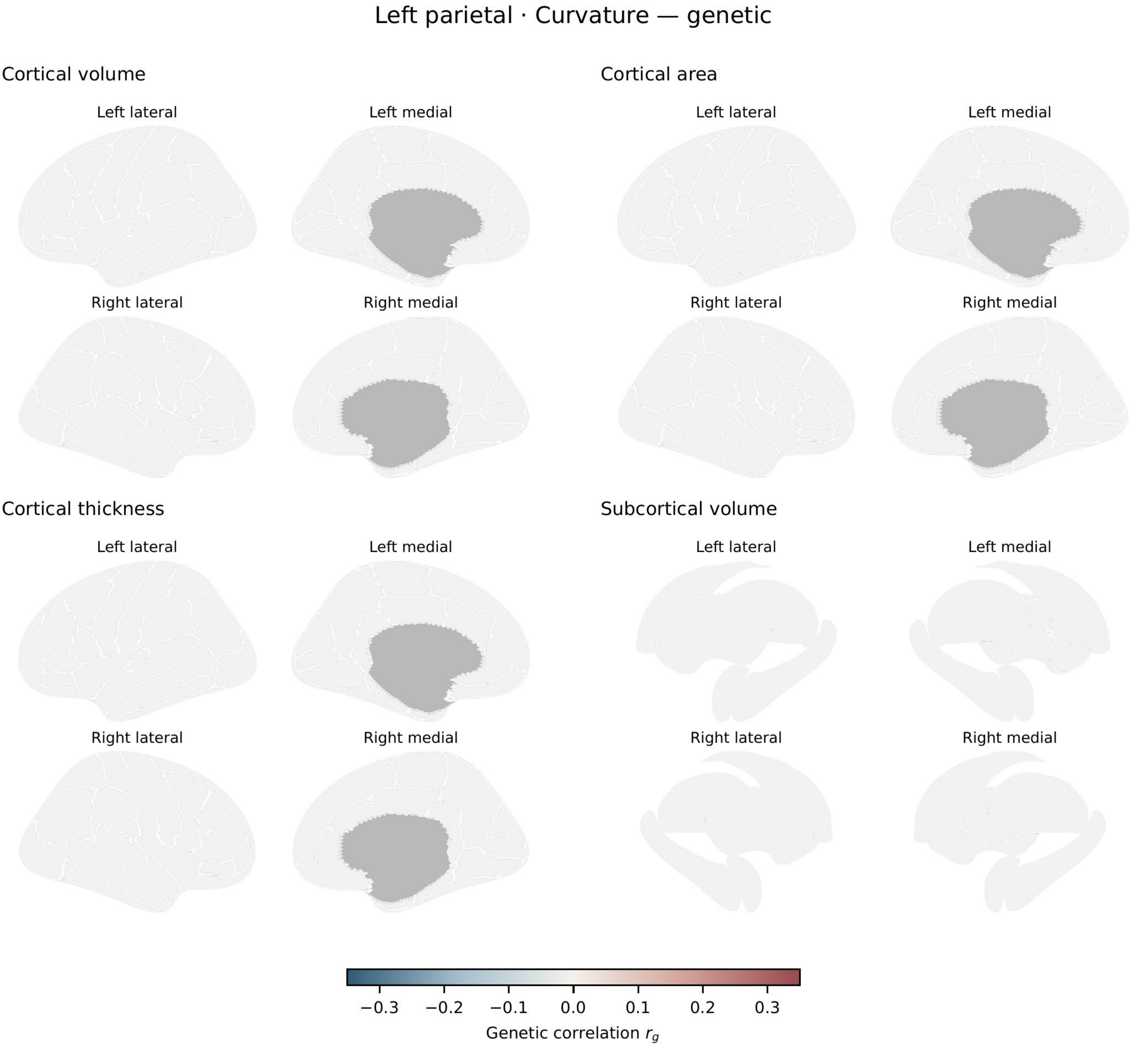


**Supplementary Fig. S82. Genetic brain associations with Left parietal · Curvature.**
Colors show LDSC genetic correlations for the calvarial trait named in the figure. Only Bonferroni-significant brain regions are colored; other regions are pale gray. White lines mark regional boundaries. Surface views are labeled; a common color scale is used across individual-trait maps.

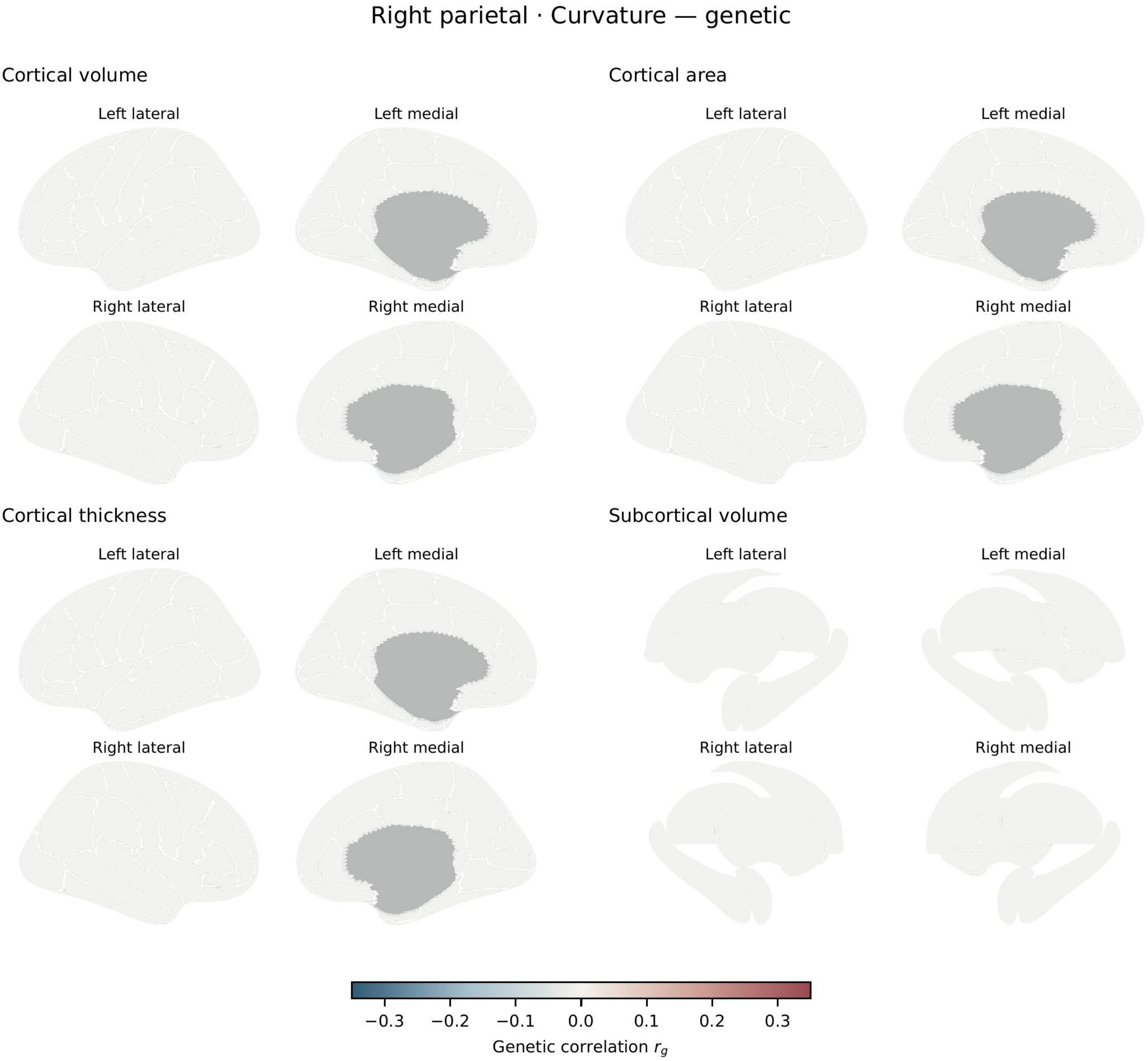


**Supplementary Fig. S83. Genetic brain associations with Right parietal · Curvature.**
Colors show LDSC genetic correlations for the calvarial trait named in the figure. Only Bonferroni-significant brain regions are colored; other regions are pale gray. White lines mark regional boundaries. Surface views are labeled; a common color scale is used across individual-trait maps.

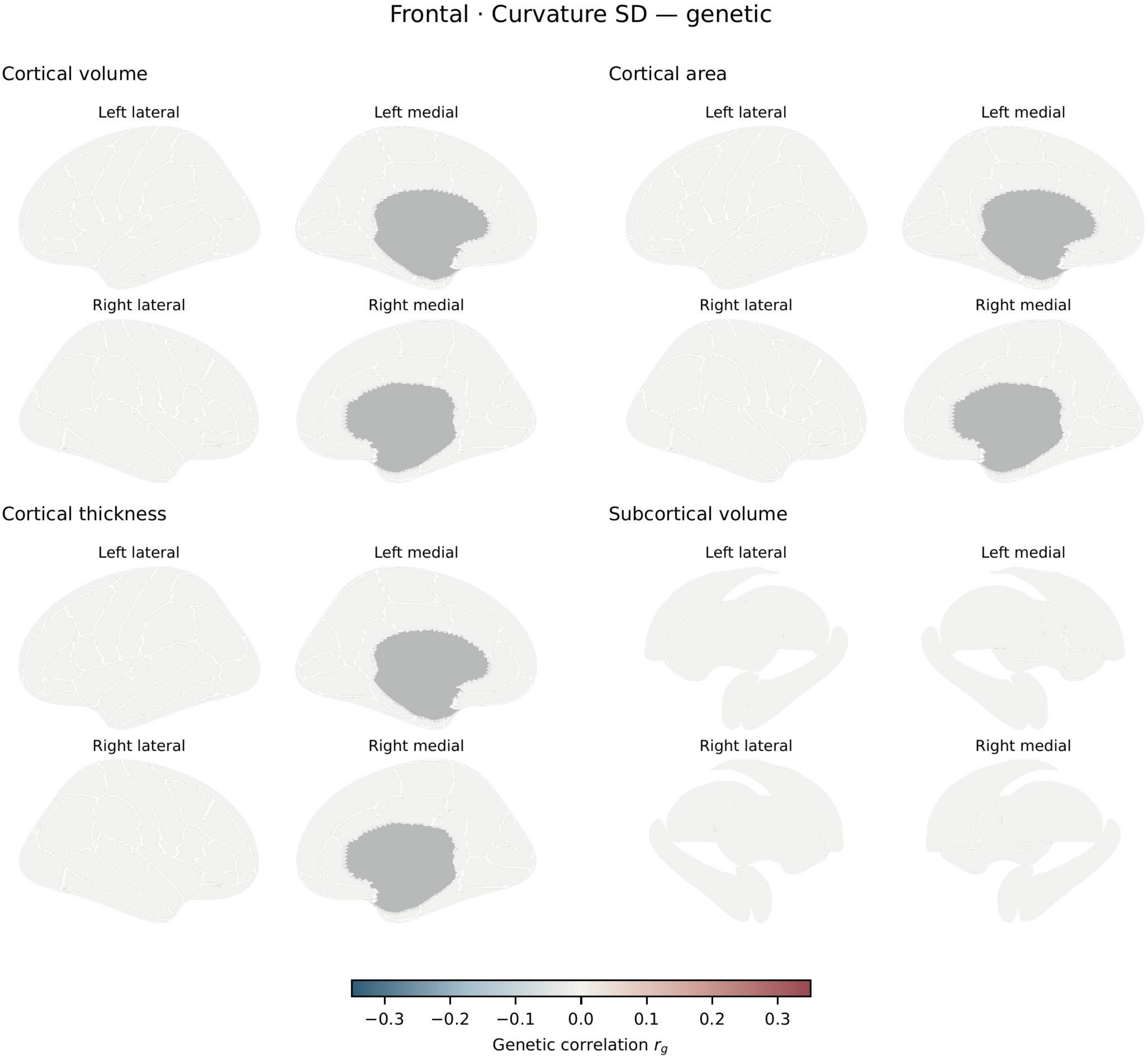


**Supplementary Fig. S84. Genetic brain associations with Frontal · Curvature SD.**
Colors show LDSC genetic correlations for the calvarial trait named in the figure. Only Bonferroni-significant brain regions are colored; other regions are pale gray. White lines mark regional boundaries. Surface views are labeled; a common color scale is used across individual-trait maps.

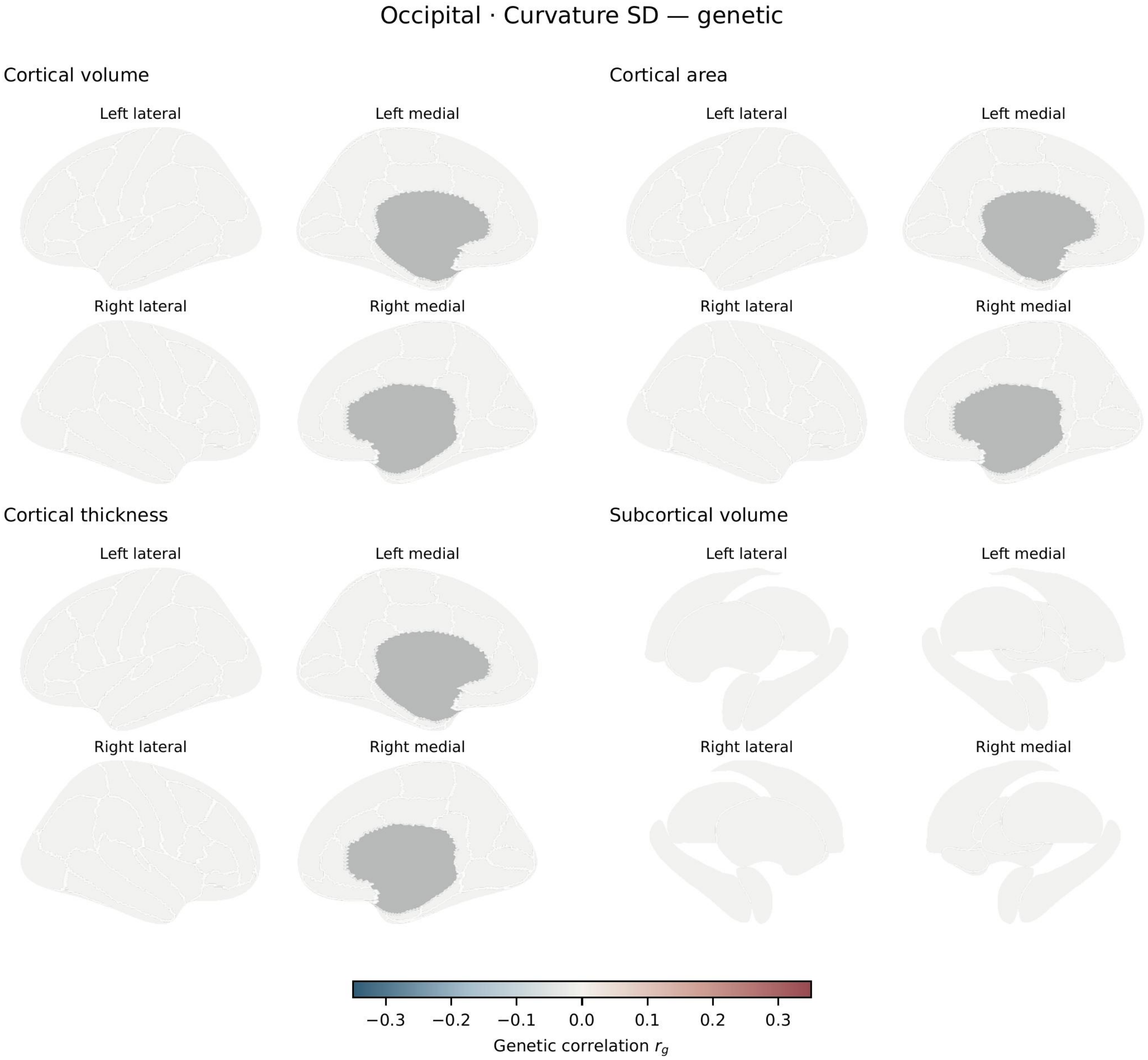


**Supplementary Fig. S85. Genetic brain associations with Occipital · Curvature SD.**
Colors show LDSC genetic correlations for the calvarial trait named in the figure. Only Bonferroni-significant brain regions are colored; other regions are pale gray. White lines mark regional boundaries. Surface views are labeled; a common color scale is used across individual-trait maps.

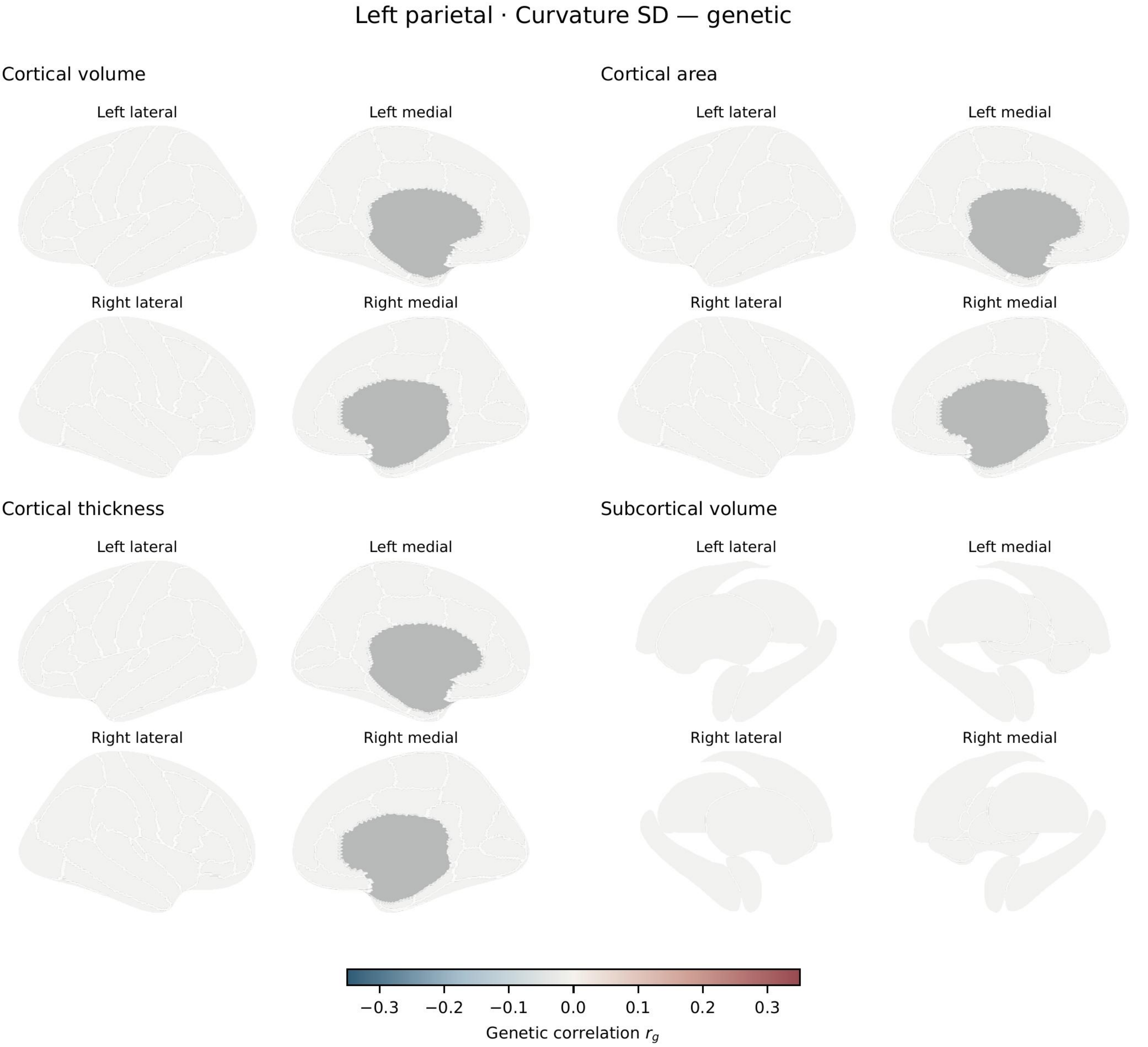



**Supplementary Fig. S86. Genetic brain associations with Left parietal · Curvature SD.**
Colors show LDSC genetic correlations for the calvarial trait named in the figure. Only Bonferroni-significant brain regions are colored; other regions are pale gray. White lines mark regional boundaries. Surface views are labeled; a common color scale is used across individual-trait maps.

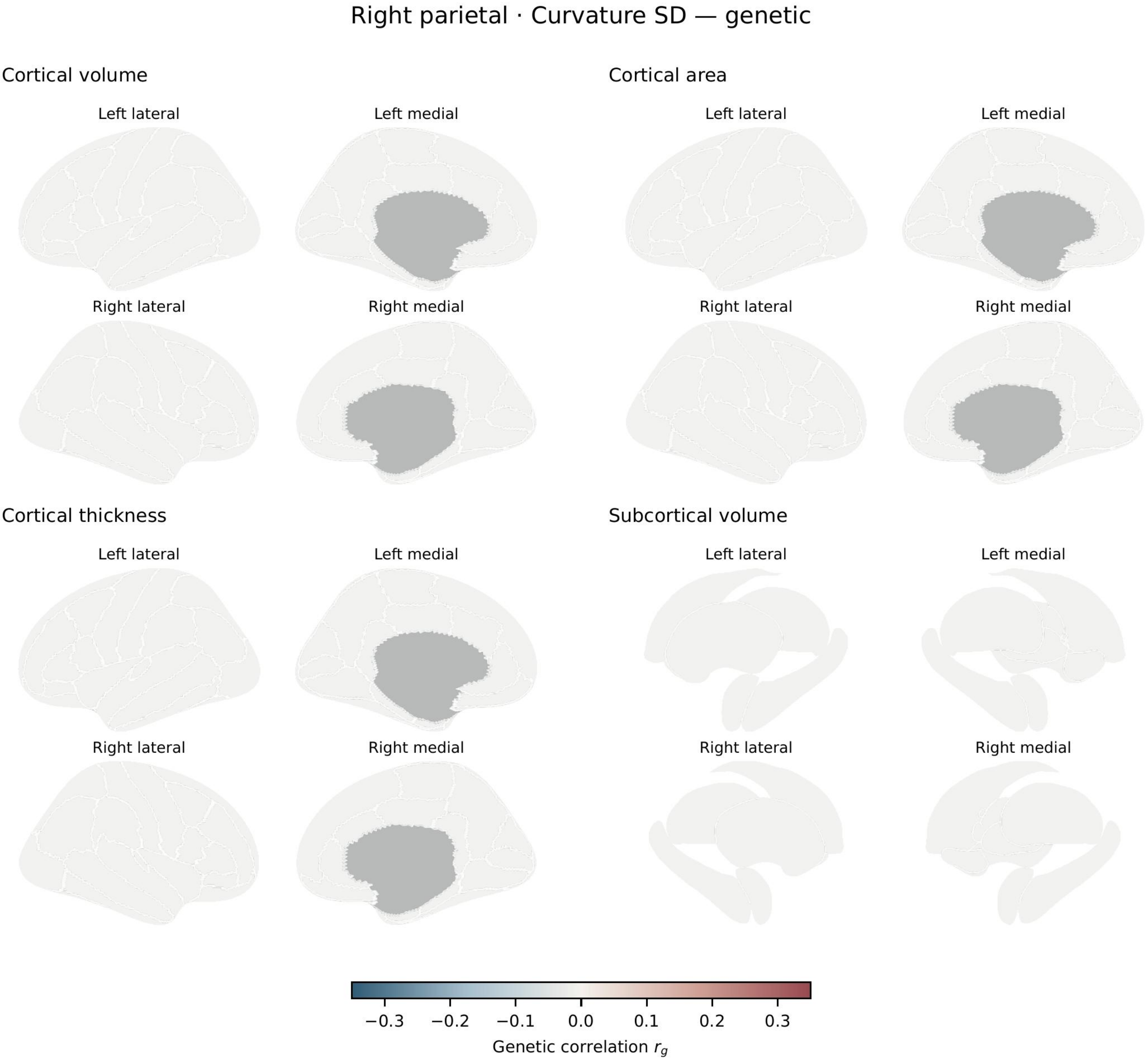


**Supplementary Fig. S87. Genetic brain associations with Right parietal · Curvature SD.**
Colors show LDSC genetic correlations for the calvarial trait named in the figure. Only Bonferroni-significant brain regions are colored; other regions are pale gray. White lines mark regional boundaries. Surface views are labeled; a common color scale is used across individual-trait maps.

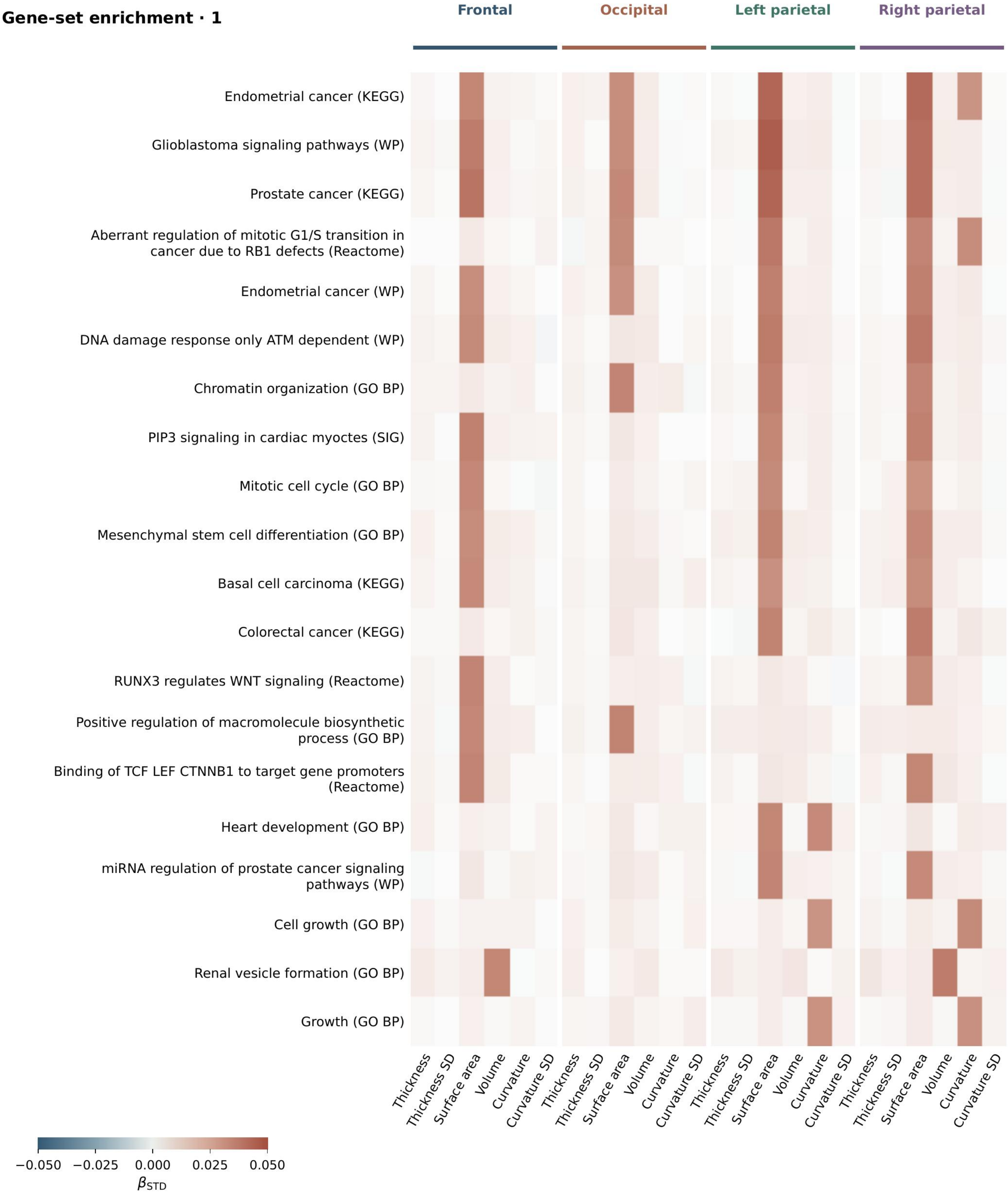


**Supplementary Fig. S88. GWAS gene-set enrichment (part 1).**
Columns show the 24 calvarial traits. Colors encode standardized MAGMA regression coefficients. Opaque and faded cells indicate Bonferroni-significant and nonsignificant enrichment, respectively. Gene-set rows include terms significant for at least one trait.

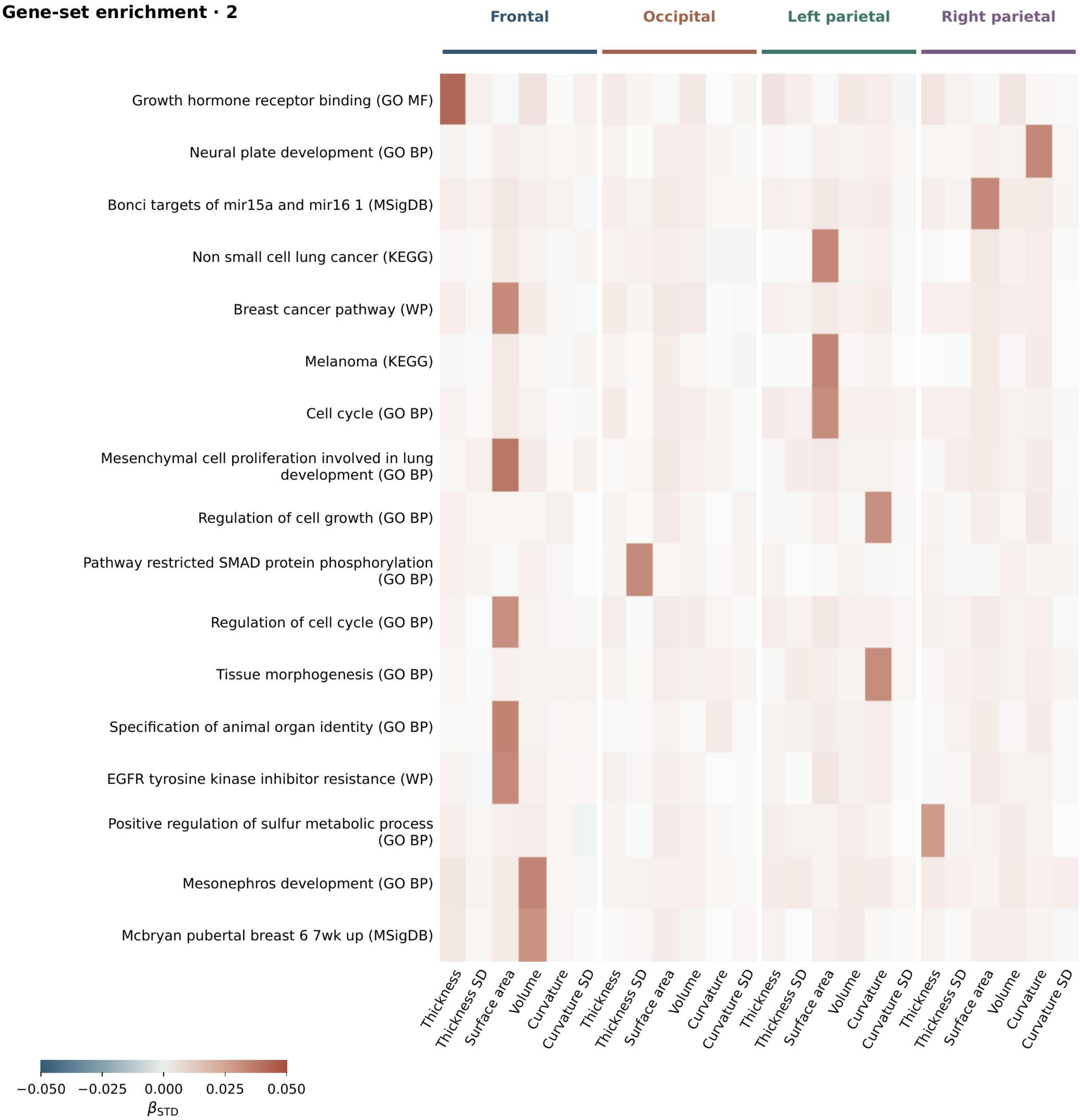



**Supplementary Fig. S89. GWAS gene-set enrichment (part 2).**
Columns show the 24 calvarial traits. Colors encode standardized MAGMA regression coefficients. Opaque and faded cells indicate Bonferroni-significant and nonsignificant enrichment, respectively. Gene-set rows include terms significant for at least one trait.

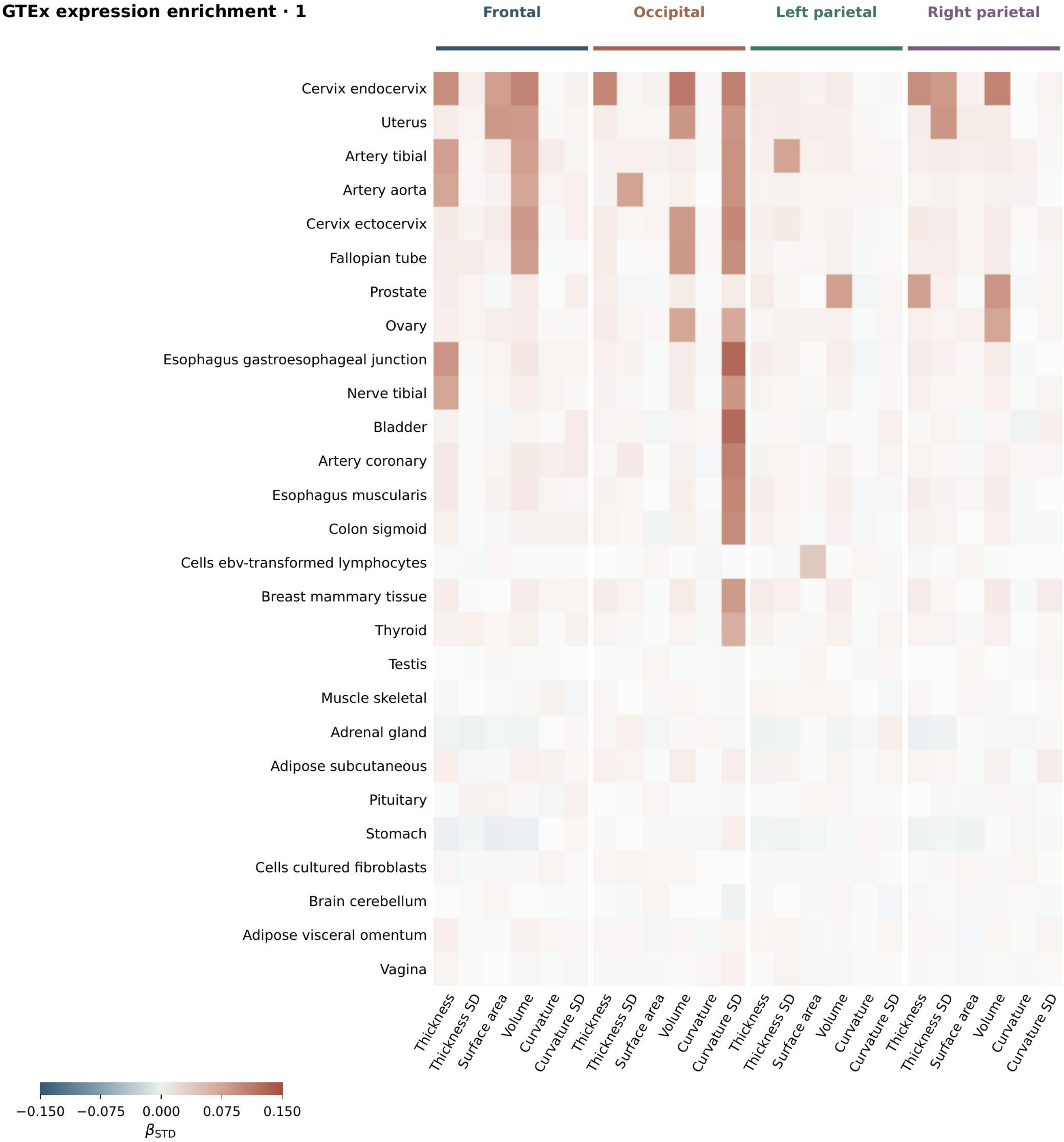


**Supplementary Fig. S90. GWAS tissue expression enrichment (part 1).**
Columns show the 24 calvarial traits. Colors encode standardized MAGMA regression coefficients. Opaque and faded cells indicate Bonferroni-significant and nonsignificant enrichment, respectively. The two panels together retain all 54 GTEx tissues.

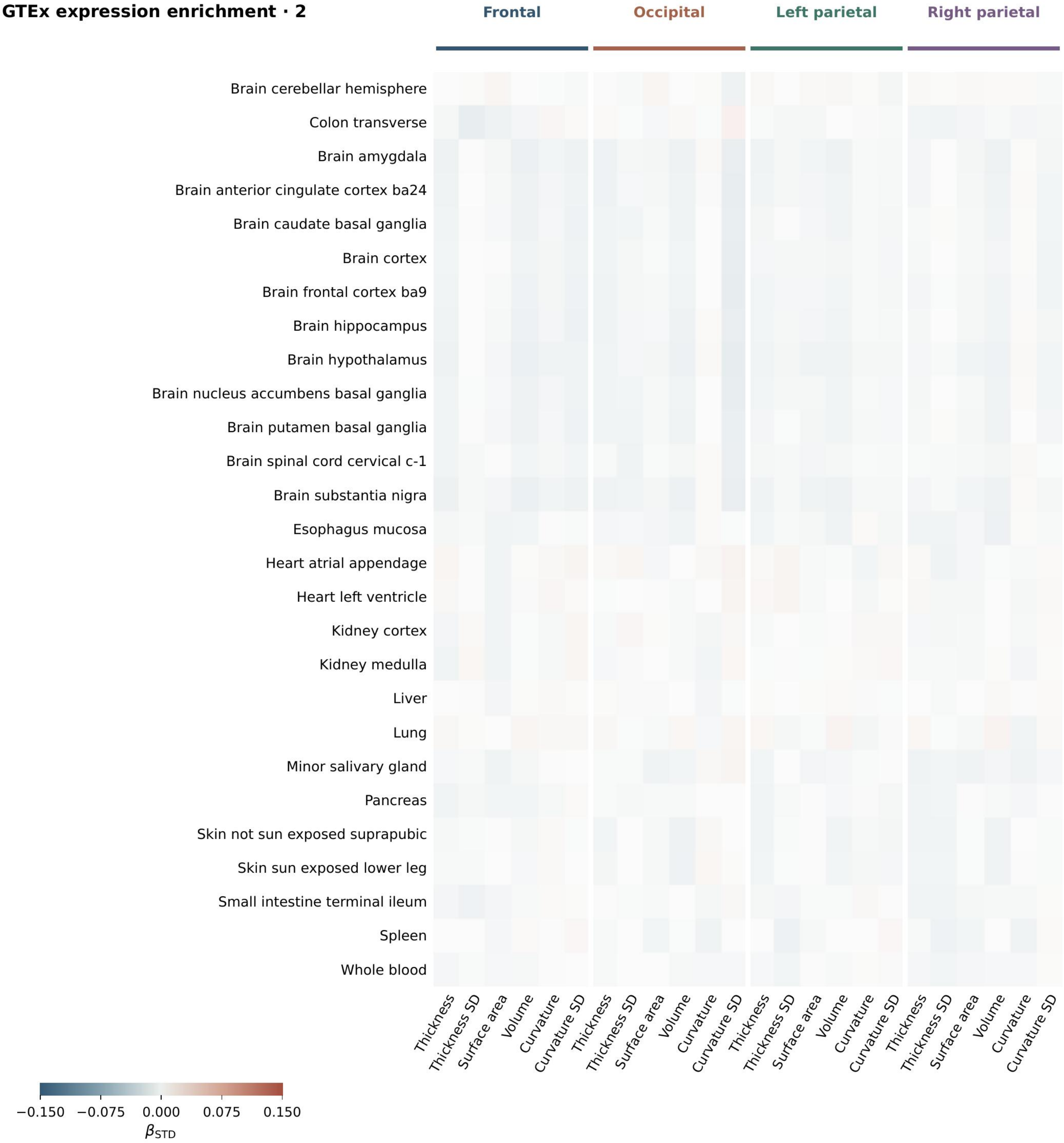


**Supplementary Fig. S91. GWAS tissue expression enrichment (part 2).**
Columns show the 24 calvarial traits. Colors encode standardized MAGMA regression coefficients. Opaque and faded cells indicate Bonferroni-significant and nonsignificant enrichment, respectively. The two panels together retain all 54 GTEx tissues.

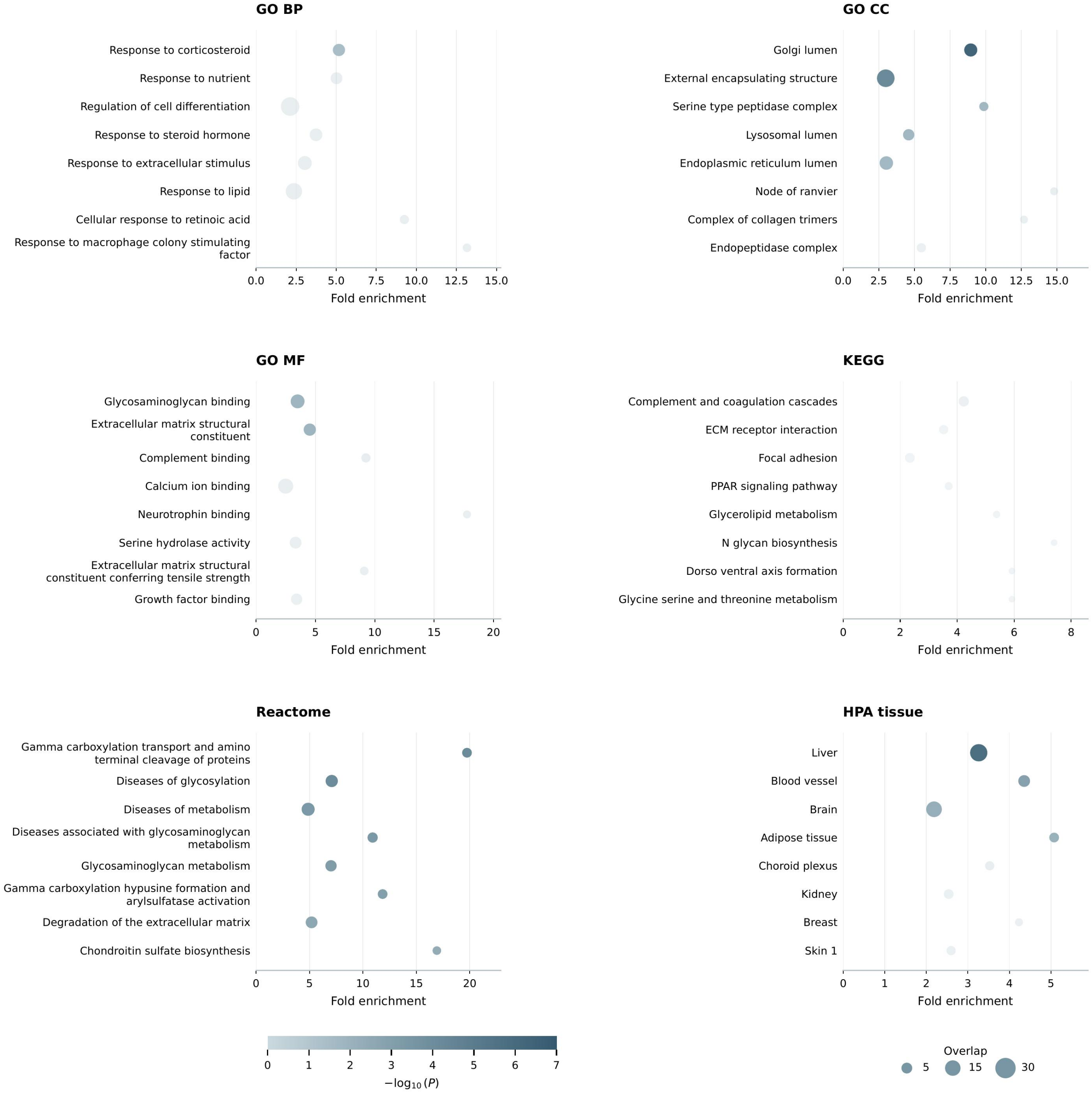


**Supplementary Fig. S92. Functional and tissue enrichment of associated proteins.**
Dots show over-representation analysis of the associated-protein union against the assayed-protein background. Horizontal positions indicate fold enrichment; dot sizes indicate gene overlap and colors encode $-\log_{10}$ of the within-library FDR-adjusted *P* value. Faded dots are nonsignificant. Panels group GO BP, GO CC, GO MF, KEGG, Reactome and tissue results.

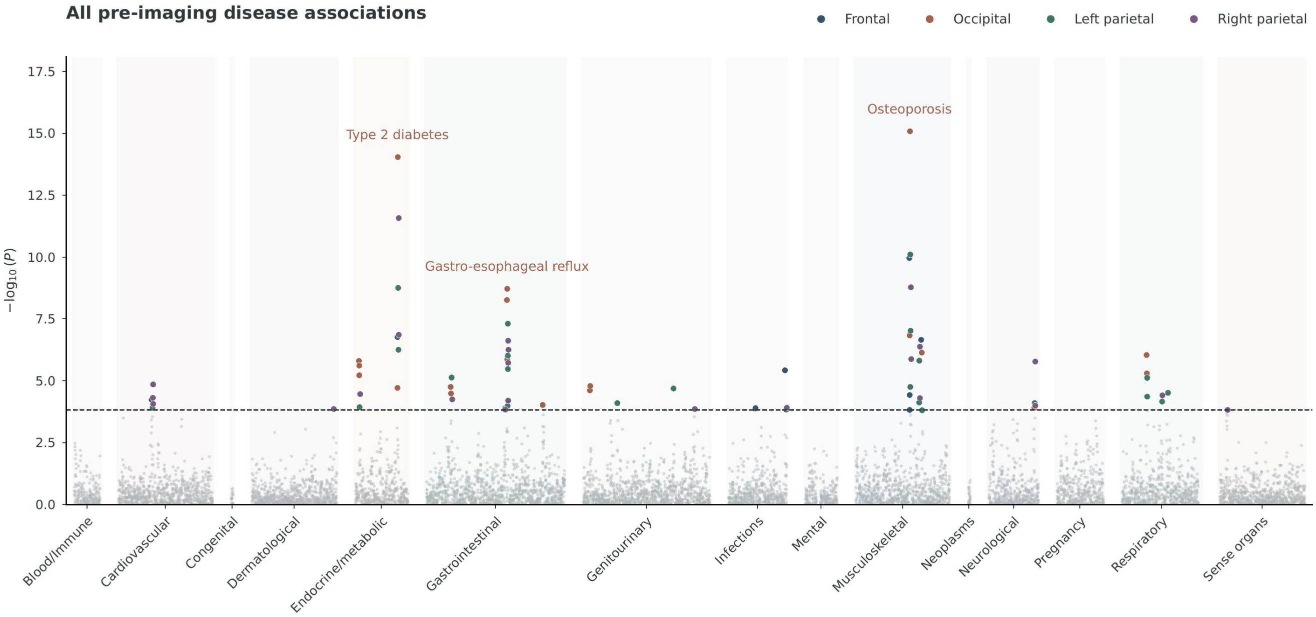


**Supplementary Fig. S93. Associations with pre-imaging diseases.**
Points show all successfully estimated associations, grouped by disease category. Colored significant points distinguish calvarial regions; gray points are nonsignificant. The dashed line indicates $P = 0.05/332$.

**Incident disease associations**

| Disease | Skull phenotype | Events | HR [95% CI] |
| --- | --- | --- | --- |
| Pulp and periapical diseases | Frontal · Surface area | 55 | 0.67 [0.55, 0.81] |
| Pulp and periapical diseases | Frontal · Curvature SD | 55 | 1.26 [1.17, 1.37] |
| Pulp and periapical diseases | Left parietal · Surface area | 55 | 1.30 [1.19, 1.42] |
| Gallstones | Right parietal · Curvature | 333 | 1.38 [1.19, 1.61] |
| Sleep disorders | Right parietal · Curvature | 177 | 1.53 [1.24, 1.89] |
| Cataract | Left parietal · Thickness | 1541 | 1.12 [1.07, 1.18] |
| Cataract | Left parietal · Volume | 1541 | 1.14 [1.08, 1.20] |
| Cataract | Right parietal · Thickness | 1541 | 1.11 [1.05, 1.16] |
| Cataract | Right parietal · Volume | 1541 | 1.12 [1.06, 1.19] |
| Vitreous body disorders | Left parietal · Curvature | 111 | 0.75 [0.65, 0.86] |

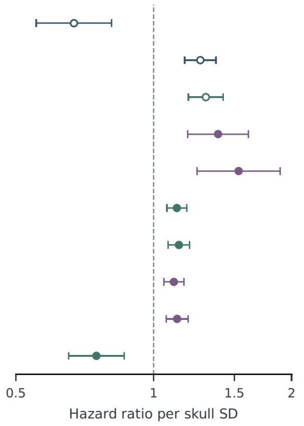



**Supplementary Fig. S94. Associations with incident diseases.**
Points and lines show hazard ratios and 95% confidence intervals for Bonferroni-significant Cox associations. Colors distinguish calvarial regions; open points indicate fewer than 100 incident events. *P* values are corrected within each calvarial trait across 332 diseases.

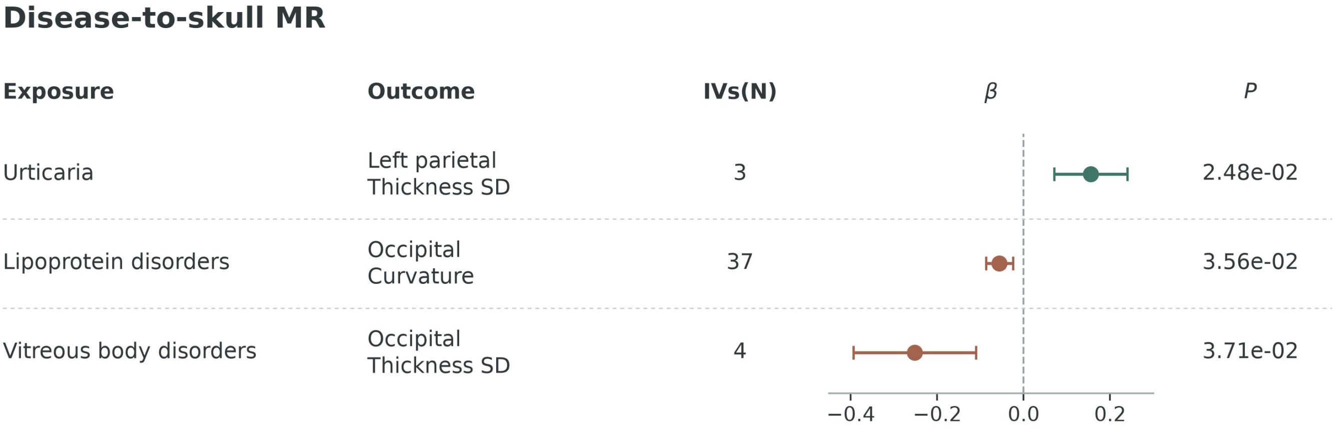


**Supplementary Fig. S95. Multi-instrument disease-to-calvaria Mendelian randomization.**
Points and lines show IVW estimates and 95% confidence intervals for the three Bonferroni-significant multi-instrument disease-to-calvaria MR associations. Effects are calvarial phenotype SD per one-unit higher disease log odds. Green and brown denote left parietal and occipital traits, respectively. The dashed vertical line marks zero; IVs(N) is the number of instruments. Displayed $P$ values are Bonferroni-adjusted across 75 diseases within each calvarial trait and direction. Curvature uses core3mm measurements.
